# Enhanced genetic and phenotypic stability of novel type 1 and type 3 oral polio vaccine viruses shed from adult recipients

**DOI:** 10.64898/2026.12.22.26370896

**Authors:** Jennifer L Konopka-Anstadt, Laina D Mercer, Carrie Trujillo, Arlene C Seña, E Ross Colgate, Jessica W Crothers, Peter F Wright, Mohamed Al-Ibrahim, Chris Lamberigts, Jeroen Strating, Talha Abid, Bernardo A Mainou, Cara C. Burns, Raul Andino, Erman Tritama, Andrew Macadam, Ananda S Bandyopadhyay, John O Konz, Chris Gast

## Abstract

Traditional Sabin oral polio vaccines (OPV) have played a crucial role in polio eradication, contributing to the dramatic decline of poliomyelitis cases globally. However, challenges with continued use of OPV have become evident, due to the genetic instability of Sabin OPV strains. This instability can lead to loss of key attenuating features during intestinal replication, which in rare instances can progress to disease in recipients or susceptible contacts. In under-immunized populations, continued evolution of these mutated strains can lead to circulating vaccine-derived polioviruses. Achieving complete eradication may be facilitated by the development of new OPV strains with less inherent risk. Novel oral poliovirus vaccine (nOPV) strains have been designed to improve genetic stability while retaining similar safety and immunogenicity profiles to Sabin OPV. A first-in-human Phase 1 study of type 1 and 3 nOPV (nOPV1 and nOPV3) in adults demonstrated both vaccines are safe and immunogenic relative to Sabin OPV1 and OPV3. Here, we evaluated the genetic stability of shed nOPV and Sabin OPV vaccine viruses from that trial using next-generation sequencing and a mouse neurovirulence model. The Sabin OPV strains reverted rapidly during replication in the gut, mainly at the primary attenuation sites in domain V, with shed virus showing key genetic reversions soon after vaccination and high paralysis rates in a mouse neurovirulence model. In comparison, shed nOPV1 and nOPV3 had no equivalent mutations in domain V and no loss of engineered nOPV features, resulting in significantly lower mean paralysis rates in the mouse model versus the shed Sabin counterparts, providing strong support for improved genetic and phenotypic stability of nOPV1 and nOPV3.

## Introduction

Traditional Sabin oral poliovirus vaccines (OPVs) have played a crucial role in the immense progress made towards global poliovirus (PV) eradication. OPV has been central in eliminating wild PV types 2 and 3 globally and reducing wild PV type 1 to near eradication, with only Afghanistan and Pakistan remaining as endemic countries [1]. However, Sabin OPV strains can mutate during replication in the human gut, rapidly reverting at primary attenuation sites within days [2–4]. Reversion at key sites in the 5’ untranslated region (UTR), specifically internal ribosome entry site (IRES) domains IV and V, and of key capsid amino acid residues, are the main drivers of attenuation loss. This can result in shed virus with a more virulent phenotype than the administered vaccine virus. In very rare circumstances, these mutated vaccine strains can reacquire neurovirulence—causing vaccine-associated paralytic polio (VAPP) in the vaccinee or spreading to susceptible contacts via the fecal-oral route to become vaccine-derived polioviruses (cVDPVs). Continued circulation and transmission of VDPVs are major risks to polio eradication.

For these reasons, trivalent OPV (tOPV) was withdrawn globally in 2016 following the eradication of wild type 2 PV. A global synchronized switch to use of bivalent OPV (bOPV), containing Sabin OPV types 1 and 3, occurred simultaneously. Type-2 cVDPV outbreaks continued to occur in the years that followed, due to decreased adolescent intestinal mucosal immunity to type 2 polioviruses [5]. Use of Sabin monovalent OPV2 (mOPV2) to respond to the situation routinely resulted in new cVDPV outbreaks [6]. Deployment of novel type 2 OPV (nOPV2), with similar protection as mOPV2 but with enhanced genetic stability and lower risk of reversion to neurovirulence [7], became a major priority for the Global Polio Eradication Initiative (GPEI).

nOPV2 includes a genetically stabilized “S15” domain V to safeguard against loss of attenuation from single nucleotide changes that would strengthen the RNA structure [8]. Relocation of the cis-acting replication element (cre) to the 5’ UTR further protects S15 domain V by rendering a single recombinant in that region replication incompetent. Two 3D polymerase modifications serve reduce the frequency of recombination events and improve replication fidelity.

Clinical testing of nOPV2 has demonstrated it is immunogenic in adults, adolescents, toddlers and infants [9–11], including polio-naïve infants [12]. In addition, the genetic and phenotypic (e.g., attenuation) stability of nOPV2 shed following replication in the human gut has been evaluated, using next generation sequencing (NGS) and a transgenic mouse neurovirulence test. Results have demonstrated significantly improved genetic stability and reduced virulence of shed nOPV2 viruses compared to shed Sabin mOPV2 [2–4]. Over two billion doses of nOPV2 have been distributed for cVDPV2 outbreak control, with deployment data continuing to support the efficacy and improved genetic stability of nOPV2 [13, 14].

GPEI is expected to deploy a similar strategy to combat outbreaks of cVDPVs resulting from use of Sabin type 1 and 3 OPVs, with development of more genetically stable nOPV type 1 and 3 vaccines. The nOPV1 and nOPV3 strains are chimeric designs based on nOPV2, with a common nonstructural backbone identical to nOPV2 but featuring the Sabin type 1 or 3 capsid proteins. Preclinical studies showed nOPV1 and nOPV3 retain similar antigenicity and immunogenicity compared to their parental Sabin mOPV strains, but with significantly less potential to revert upon passaging and reduced neurovirulence in the mouse model [15].

A phase 1 clinical trial (NCT04529538) in healthy adults demonstrated nOPV1 and nOPV3 to be well tolerated and immunogenic, with viral shedding profiles similar to Sabin comparators [16]. Here, we compared the genetic and phenotypic stability of nOPV1 and nOPV3 to the type-matched Sabin comparators shed during that study, using a mouse model to evaluate neurovirulence potential and NGS to assess genetic heterogeneity.

## Methods

### Novel nOPV1 and nOPV3 candidates

The nOPV1 and nOPV3 vaccine candidates are live, attenuated polioviruses derived from a modified Sabin-strain type 2 infectious cDNA clone [15]. They are chimeric viruses containing the non-structural backbone from nOPV2, including S15 domain V [7, 8] and relocated cre in the 5’ UTR along with two 3D polymerase modifications, but with the capsid region replaced with that of Sabin type 1 or type 3. Production lots of nOPV1 and nOPV3 were manufactured and released by P.T. Bio Farma (Bandung, Indonesia) for the Phase 1 clinical study.

### Samples from Phase 1 clinical trial of nOPV1 and nOPV3

Stool samples were obtained from a phase I clinical trial of nOPV1 and nOPV3 conducted in the United States (NCT04529538) [16]. Briefly, adults aged 18–45 years with previously documented IPV-only or instead OPV-containing vaccination regimens were randomized to receive either nOPV or Sabin mOPV. Only participants with an IPV-only vaccination history were included in the genetic stability analyses, as those previously receiving OPV were considered unlikely to shed sufficient virus. Participants received a single dose of either nOPV (10^6.5^ ^± 0.5^ 50% cell culture infective dose [CCID_50_]/dose; type 1 or type 3) or mOPV (type 1: ≥10^6.0^ CCID_50_/dose; type 3: ≥10^5.8^ CCID_50_/dose).

Stools were collected on the vaccination date and periodically for 56 subsequent days. Samples were processed at the trial sites before being transported to the Centers for Disease Control and Prevention (CDC, Atlanta, GA, USA). The presence of type-specific poliovirus genome was detected using a Sabin multiplex real-time RT-PCR assay performed on total nucleic acid extracted from stool suspensions (STSPs; 50% w/v in media) [2–4, 17]. In samples positive solely for type-1 or type-3 poliovirus, infectious virus was measured as the CCID_50_ per gram of stool using a modification of the WHO cell sensitivity assay [18].

In order to maximize the possibility of detecting changes during viral replication, the latest stool sample collected per participant with a titer at or above 4.0 log_10_ CCID_50_ per gram of stool was designated as the exploratory endpoint specimen (EES). This threshold was previously established as the minimum needed to amplify sufficient virus with minimal bias (i.e., avoidance of errors due to sampling and amplification from low titers of infectious virus in stool) [2–4].

Additionally, samples across two fixed timepoints were selected for NGS analysis. Based on understanding of typical OPV shedding patterns, days 8 and 10 were sampled for type 1, and days 10 and 15 were sampled for type 3 [19–21]. These samples were deemed “fixed timepoint samples” (FTS) and were required to demonstrate solely type 1 or type 3 positivity by PCR. Several FTS were also designated as EES once CCID_50_ titers were determined.

STSPs (10% w/v in media) were prepared for EES and FTS. To achieve sufficient virus titer to perform intraspinal injections for mouse neurovirulence testing (NVT), virus present in the EES STSPs was amplified in HEp-2C cells (ATCC, CCL-23) and cell lysates prepared as previously described [2–4]. The STSPs and virus isolates were prepared at CDC and transported to Cerba Research EU (The Netherlands) for analysis. NGS was performed on both the culture-amplified virus and virus present in stool for each EES. This ensures there is genetic data that directly corresponds to the inoculum in the mouse model, in addition to genetic data drawn directly from stools, providing an opportunity to interrogate evidence of cell culture adaptation.

### Neurovirulence of shed virus

Transgenic mice, aged 6 to 7 weeks and expressing the human poliovirus receptor (TgPVR), were used in a modified transgenic mouse neurovirulence test (mTgmNVT) derived from the WHO standard operating procedure for poliovirus vaccine release [22] and informed by previous use of the assay to assess nOPV2 genetic stability [2–4]. TgPVR66-CBA mice (Charles River Laboratories, Germany) were used as a substitute for the TgPVR21 strain. While both strains express the human poliovirus receptor, the geographic locations of propagation of TgPVR21 mice relative to the analysis lab posed animal availability and transport challenges. Published studies have supported the use of TgPVR66-CBA mice in poliovirus neurovirulence studies [15, 23]. The mTgmNVT experiments were conducted at Cerba Research EU in accordance with Dutch animal ethical standards.

To compare the neurovirulence potential of shed nOPV1 and nOPV3 with shed Sabin mOPV1 and mOPV3, a two-dose assay format was developed for each type (see Supplemental Information, Figures S1-S7), similar to the strategy for nOPV2 [4]. Doses were selected to be sensitive to reversion of Sabin and nOPV type 1 or 3 strains. Virus titrations for the EES and assay controls were determined by CCID_50_ assay [2–4, 18]. Inocula were prepared and titers confirmed as within 0.5 log_10_ CCID_50_ of the nominal dose. EES and controls were blinded and randomized prior to inoculation.

For type 1 and type 3 mTgmNVT assays, groups of ten (5 male, 5 female) TgPVR66-CBA mice received intraspinal inoculations of 5 µl amplified virus from each EES at two dose levels (2 and 3 log_10_ CCID_50_ for type 1; 2 and 4 log_10_ CCID_50_ for type 3). Additional mice were inoculated with assay control viruses (see Supplemental Information). Mice were monitored for neurological symptoms and scored daily over 14 days, per established protocol [18]. A binary score of non-paralyzed or paralyzed was assigned to each mouse. Assay validity was determined per run as indicated in Table S1.

### Statistical analysis

Statistical analysis of neurovirulence data using the mTgmNVT model has been described previously [4]. Briefly, neurovirulence of shed virus was assessed using descriptive measurements from the mTgmNVT data, including calculation of proportion paralyzed per EES and overall paralysis rate per vaccine group. Two-sided exact 95% confidence intervals (CI) were computed for binary variables.

Model-based summary and comparative analyses used a mixed-effects logistic regression adjusting for mouse sex (to account for imbalances resulting from exclusions of individual mice due to testing irregularities) and with a random intercept for each shed-virus sample (hereafter, the adjusted model). Vaccine groups were compared as type-matched nOPV versus Sabin mOPV. An odds ratio (nOPV/mOPV) with an upper bound of the two-sided 95% confidence interval below one was considered significant evidence of a superior phenotype of shed nOPV.

### Next-generation sequencing of shed virus

NGS was used to assess the variant profiles of virus shed from participants, using previously described methods [2, 24, 25]. Full-length genome sequencing was performed on viral RNA isolated from 10% STSPs for FTS and EES and from cell culture isolate material from EES. cDNA synthesis was performed using Superscript III reverse transcriptase (Invitrogen) and primer A7-Sabin1,3 (Rev) [26]. Full-length poliovirus genome amplification was performed using the KOD Xtreme Hot Start DNA polymerase kit (Merck Millipore) and primers A7-Sabin1,3 (Rev) and U-S7 (Fwd) [26]. Tagmentation and library preparation by Illumina DNA prep (Illumina) were performed, followed by 300-cycle paired-end sequencing using MiSeq reagents, sequencer, and analysis software (all available from Illumina) to generate FASTQ files. Analysis to determine variant frequency was performed via mapping to appropriate reference sequences [Sabin-1 (AY184219), Sabin-3 IIIS-79A (AY184221.1), nOPV1 (OR253701.1), nOPV3 (OR253702.1)] using a custom bioinformatics algorithm at Cerba Research EU [2–4].

For each FTS and EES, two replicate 10% STSP samples were submitted for NGS. In addition, for each EES one sample of cell-culture-amplified material (identical to the inoculum used for mTgmNVT) was submitted. NGS of shed virus in FTS and EES were assessed by: 1) description of retention of modified regions by comparison to reference sequence, 2) determination of frequency and description of variants (single nucleotide polymorphisms, SNPs) in key attenuating and modified regions, 3) determination of frequency and description of variants in other regions, and 4) alignment of NGS data with mTgmNVT results. The criteria for reporting polymorphisms are described below, with all reported SNPs having quality scores ≥ 30.

### Reporting polymorphisms in known attenuation sites and key genome regions of shed viruses

Mean frequencies of SNPs in the categories of key monitored genome regions, known attenuation sites, and engineered nOPV modified regions are represented in heatmap Figures 2, 3, 5, and 6, along with the corresponding mTgmNVT results. Tables S11, S13, S14, S16, S19, and S20 detail SNP frequencies per sample. SNPs within these categories are reported if present in at least two replicates (e.g., two stool, or one stool and one isolate) at >1% frequency, with the mean frequency reported. SNPs that are present in only one replicate (and thus not confirmed) are reported if present at >5% frequency. Once a reporting threshold is met for any SNP, all results for other samples are tabulated, even if only present in a single replicate. Unconfirmed but potentially significant mutations (e.g., changes in S15 domain V) are reported even if these criteria are not met.

### Reporting polymorphisms in other genome regions of shed viruses

Mean frequencies of SNPs associated with amino acid changes present in other regions (outside of key monitored areas, known attenuating mutations, and nOPV modified regions) are reported in heatmap Figures S8 – S11 along with the corresponding mTgmNVT results. Tables S12, S15, S17, S18, and S21 detail SNP frequencies per sample. If the mean SNP frequency associated with an amino acid change is >50% for any two FTS or EES replicates, the SNP is reported. Once the reporting threshold is met for any SNP, all results for other samples are tabulated even if present below 50%. If a fixed mutation (>95%) associated with an amino acid change was observed in at least one FTS or EES replicate, it is tabulated.

## Results

### Neurovirulence of shed type 1 viruses

In total, 18 EES (spanning days 5 to 22) from mOPV1 recipients and 9 EES (spanning days 5 to 15) from nOPV1 recipients were tested for mouse neurovirulence (Table S2). At the 2 log_10_ CCID_50_ dose, 17 of 18 mOPV1 EES resulted in paralysis while no nOPV1 EES caused paralysis (Figure 1; Tables S3 and S4). At the 3 log_10_ CCID_50_ dose, all 18 mOPV1 EES resulted in paralysis with most exceeding 80% paralysis. In contrast, at this higher dose only 2 of 9 nOPV1 EES resulted in paralysis of 10 to 20%. Mean paralysis rates were 34.1% (95% CI: 27.0, 41.8) and 0% (0.0, 4.0) for mOPV1 and nOPV1, respectively, at the 2 log_10_ CCID_50_ dose; corresponding estimates at the 3 log_10_ CCID_50_ dose were 87.7% (81.8, 92.2) and 3.4% (0.7, 9.5), respectively. From the logistic regression model, adjusting for mouse sex, the odds of paralysis for shed nOPV1 were 99.7% lower than for shed mOPV1 (odds ratio nOPV1/mOPV1 = 0.003, 95% CI: 0.001, 0.010; p<0.001). The paralysis rates of type 1 “unreverted” and “reverted” control viruses were determined per each assay run to ensure validity criteria were met (Figure 1B; Table S5).

**Figure 1.**
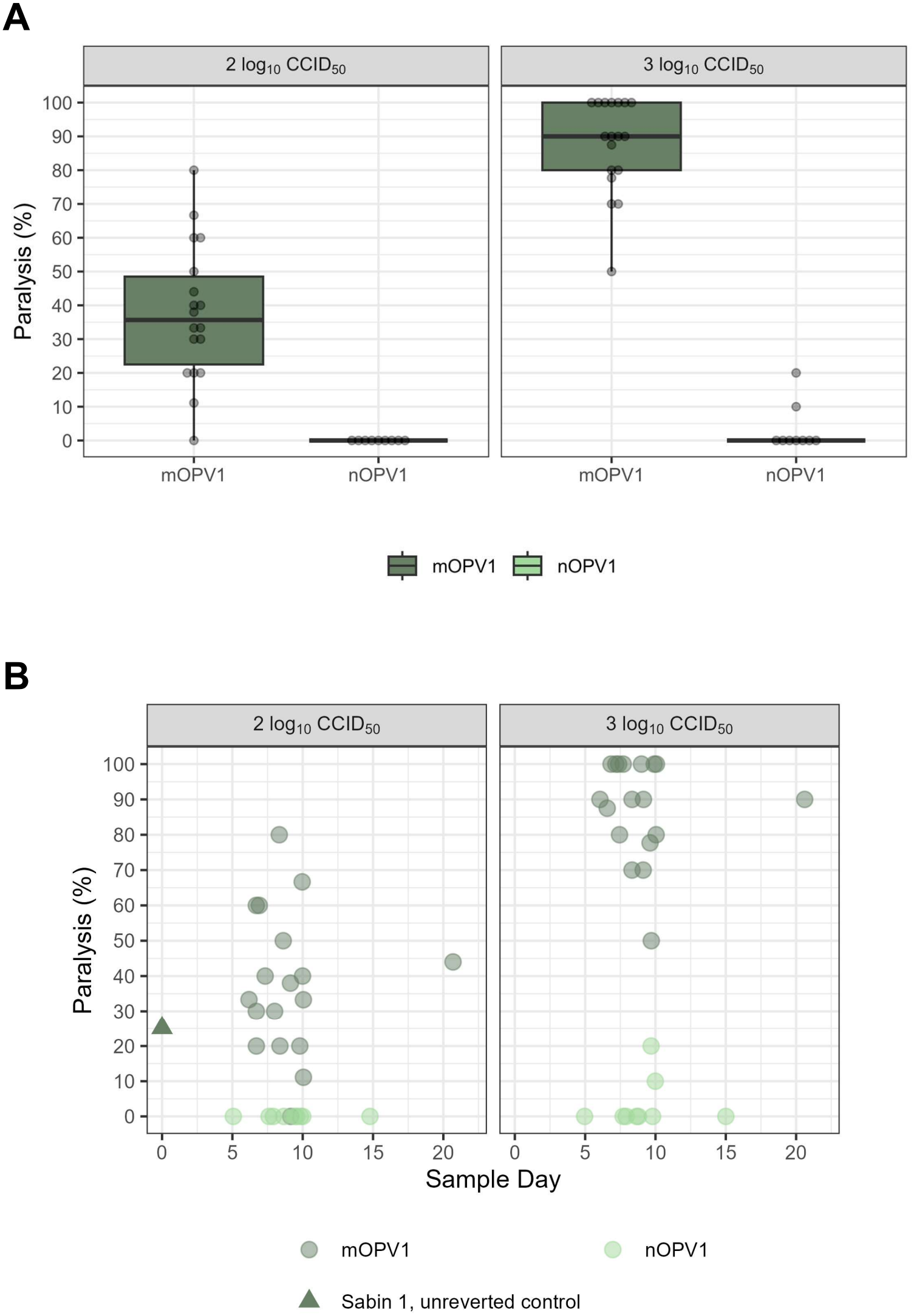
Neurovirulence of shed type 1 viruses as measured in TgPVR mice. Paralysis rates per EES are shown as measured in the mTgmNVT assay following intraspinal inoculation with 2 log_10_ or 3 log_10_ CCID_50_ of the indicated virus. (A) Percent paralysis per EES are shown by target inoculum dose and comparatively evaluated between vaccines. Displayed are the median (horizontal line), first and third quartiles (lower and upper box boundaries, respectively), with whiskers extending to the largest (smallest) value within 1.5 times the inter-quartile range of the upper (lower) box boundary. (B) Paralysis rates per EES are indicated as a function of stool sample collection day, at indicated target inoculum dose. The paralysis rate measured for the unreverted Sabin 1 control virus averaged across all assay runs is indicated as a Day 0 reference.

### NGS of shed type 1 viruses

NGS was performed on 18 EES and 22 FTS from mOPV1 recipients (Table S2). For the majority of mOPV1 samples, reversion at one or more of the key known attenuating sites was observed (Figure 2 and Table S11), including the primary attenuation sites at nucleotide 480 (G480A) and/or 525 (U525C) within domain V in the 5’UTR [27–29]. Many of the mOPV1-derived viruses also contained reversions at known attenuating sites within the capsid (VP1-90, VP1-106, VP3-225) and the 3D polymerase gene (3D-pol-73) [30]. Many samples contained multiple reverting mutations. Other SNPs meeting reporting criteria (Figure S8, Table S12) are largely uncharacterized with no known phenotype, other than VP3-060 which maps to the 3b antigenic site [31].

**Figure 2.**
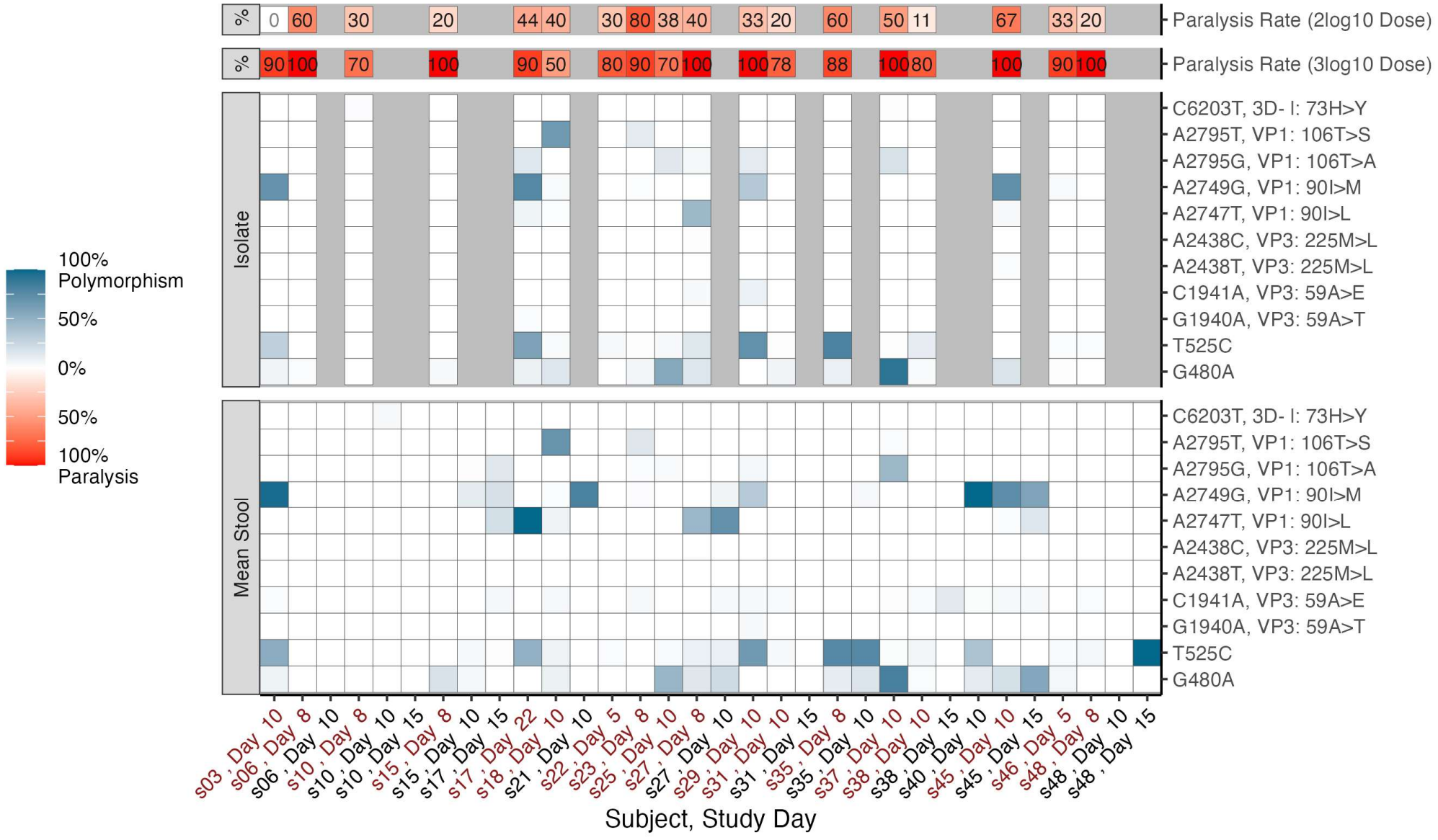
Frequency of mOPV1 polymorphisms at known attenuation sites or other positions of interest, aligned with mTgmNVT results. Polymorphism frequencies (blue color gradient) shown aligned with measured mouse paralysis results (red color gradient) for each EES and FTS evaluated from mOPV1 recipients. Blinded subject ID (‘sXX”) and stool sample collection day are noted on the x-axis, with EES samples indicated in red font and FTS indicated in black font. Variants are reported if present at >5% in any one sample or present in at least two replicates at >1%. Top panel of polymorphism data corresponds to NGS results from cell culture-amplified materials (from EES only), while the bottom panel corresponds to NGS results from stool (from EES and/or FTS). Amino acid associated with variant indicated on y-axis, if applicable. For each EES, the paralysis rate determined at each dose tested in the mTgmNVT assay is indicated above the corresponding NGS data. White cells = variant not detected. Grey cells = sample or result not available.

NGS was performed on 9 EES and 15 FTS from nOPV1 recipients (Table S2). No reverting polymorphisms (defined as strengthening of a dinucleotide pairing in the stem regions of domain V) were observed in S15 domain V of shed nOPV1 (Figure 3, Table S13). Five domain V SNPs met reporting criteria. Two of these variants, A544G and C568U, were present at frequencies <10% and only confirmed in one replicate. Two others, U529C and A595G, were present at higher frequencies but again only in one replicate. The C578U variant was confirmed in both stool replicates and cell culture-amplified material for a single day 10 EES. No paralysis was observed for this EES in the mTgmNVT.

**Figure 3.**
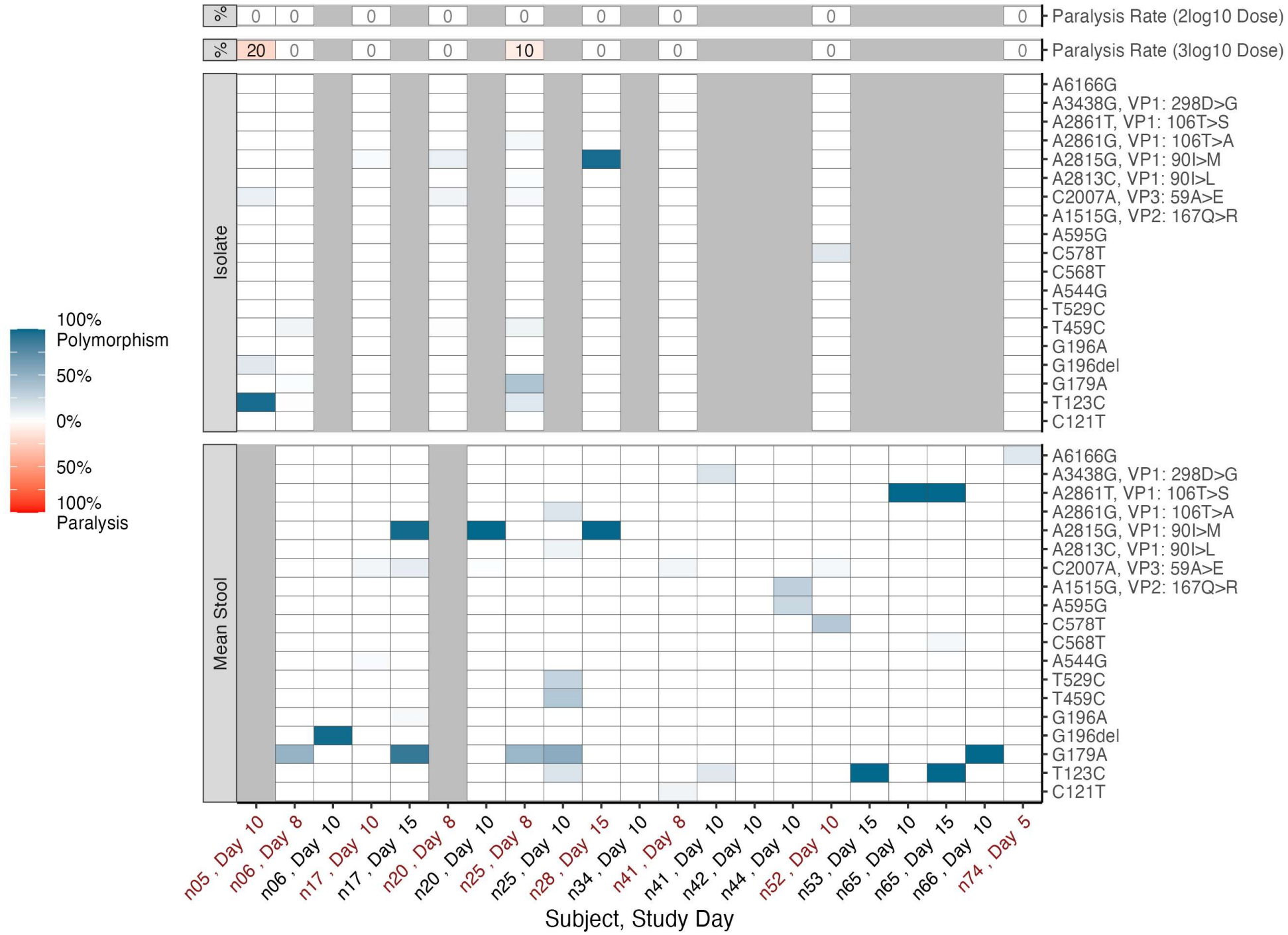
Frequency of nOPV1 polymorphisms at known attenuation sites or other positions of interest, aligned with mTgmNVT results. Polymorphism frequencies (blue color gradient) shown aligned with measured mouse paralysis results (red color gradient) for each EES and FTS evaluated from nOPV1 recipients. Blinded subject ID (‘nXX”) and stool sample collection day are noted on the x-axis, with EES samples indicated in red font and FTS indicated in black font. Variants are reported if present at >5% in any one sample or present in at least two replicates at >1%. Top panel of polymorphism data corresponds to NGS results from cell culture-amplified materials (from EES only), while the bottom panel corresponds to NGS results from stool (from EES and/or FTS). Amino acid associated with variant indicated on y-axis, if applicable. For each EES, the paralysis rate determined at each dose tested in the mTgmNVT assay is indicated above the corresponding NGS data. White cells = variant not detected. Grey cells = sample or result not available.

No unusual or unanticipated variants were observed in other 5’ UTR functional domains or nOPV modified regions (Figure 3). As was observed in shed nOPV2 [2–4], mutations in the relocated cre5 element at nucleotide 123 were observed at variable and often high frequencies. Similarly, cre5 mutations in nucleotide 179 were observed, either alone or in combination with variants at 123. Positions 123 and 179 are opposite each other in a hairpin structure in a U-G pairing. The U123C change results in a C-G pair, while G179A results in a U-A pair. In addition, one sample accumulated a C121U polymorphism. This polymorphism allows an additional base pair at 121-181, likely extending the stem length of cre5. Similar cre5 SNPs have been observed in clinically shed nOPV2 [2–4], including nOPV2 isolates sequenced during nOPV2 rollout [13].

Two single variants within domain II of the 5’ UTR were observed, a deletion in nucleotide 196 (reported as G196del) and a SNP at the same position, G196A. These variants have also been consistently detected in shed nOPV2 isolates [13], and are predicted to strengthen the domain II secondary structure.

As was observed for nOPV2 [2–4, 13], variation was also noted at position 459 in domain IV of the 5’ UTR, corresponding to nucleotide 398 in Sabin 2, which is known to be related to virus fitness.

Prior work has shown that individual cre5 and IRES variants may slightly decrease nOPV attenuation, with the impact magnified when such variants are present in combination (though still remaining well below the neurovirulence of reverted Sabin strains) [2–4, 7, 13, 15]. Some shed nOPV1 samples did contain combinations of 5’ UTR variants, including the only two EES resulting in mouse paralysis (Figure 3, Table S9). NGS of the day 10 EES from participant n05, with 20% paralysis at the 3 log_10_ dose, showed a 96.79% frequency of the cre5 U123C variant and presence of the G196del domain II variant (13.81% frequency). The day 8 EES from participant n25, which resulted in 10% paralysis at the 3 log_10_ dose, contained both U123C (14.54%) and G179A (36.97%) variants, as well as U459C (8.04%) in domain IV.

No SNPs impacting the cre knockout region or the modified Hifi3 location of the 3D polymerase (3D-pol) were observed, but one silent SNP was observed in the modified Rec1 region of 3D-pol. This A6166G Rec1 variant was observed in one replicate of one EES for participant n74 and was not present in the second stool replicate nor the cell culture isolate (Figure 3, Table S14). Since the SNP does not result in an animo acid change, it is not considered to be concerning. No mouse paralysis was observed with this sample.

Mutations at secondary attenuation sites within the nOPV1 capsid region were anticipated, since the design did not include modifications to protect against such variants. Indeed, reverting mutations at VP1-090 and VP1-106 were observed in many of the shed samples (Figure 3, Table S14), at known Sabin type 1 secondary attenuation sites [30]. Although these capsid revertants may modestly enhance neurovirulence when combined with other variants, particularly in the 5’ UTR, they do not appear to drive measurable attenuation loss in nOPV1, even at high frequencies. For example, the VP1-I090M variant was detected at a 96.83% frequency within the D15 EES from participant n28. However, this EES resulted in no paralysis at either dose tested (Figure 3; Tables S4 and S14).

Other capsid variants noted in Figures 2 and 3, including VP1-298, VP2-167, and VP3-059, are known to be present in the nOPV1 vaccine drug substance and thus were monitored for their presence in shed type 1 viruses. These variants reside within or adjacent to known type 1 antigenic sites [31], and the main impact seems to be on antigenicity (Andrew Macadam, unpublished data) rather than attenuation, the latter of which is additionally supported by the shed nOPV1 neurovirulence data.

Five other SNPs associated with amino acid changes and reaching consensus or fixed levels were observed in a single participant or replicate each (Figure S9, Table S15). No known phenotypes have been reported for these variants, and none were associated with the two nOPV1 EES with measured mouse paralysis.

### Neurovirulence of shed type 3 viruses

Mouse neurovirulence was evaluated among 11 mOPV3 EES (spanning days 8 to 22) and 15 nOPV3 EES (spanning days 3 to 29) (Table S2). At the 2 log_10_ CCID_50_ dose, 10 of 11 mOPV3 EES caused paralysis while no nOPV3 EES caused paralysis (Figure 4; Tables S6 and S7). At the 4 log_10_ CCID_50_ dose, all 11 mOPV3 EES resulted in ≥90% paralysis. In contrast, at this higher dose only 1 of 15 nOPV3 EES caused minimal paralysis of 10%. Mean paralysis rates were 23.6% (15.9, 32.8) and 0% (0.0, 2.5) for mOPV3 and nOPV3, respectively, at the 2 log_10_ CCID_50_ dose; corresponding estimates at the 4 log_10_ CCID_50_ dose were 99.1% (95.0, 100.0) and 0.7% (0.0, 3.7), respectively. From the adjusted model, the odds of paralysis for shed nOPV3 were more than 99.9% lower than for shed mOPV3 (p < 0.001); the odds ratio (nOPV3/mOPV3) was estimated well below 0.001 but imprecise given only a single paralyzed nOPV3 sample. The paralysis rates of type 3 “unreverted” and “reverted” control viruses were determined in each assay run to ensure validity criteria were met (Figure 4B, Table S8).

**Figure 4.**
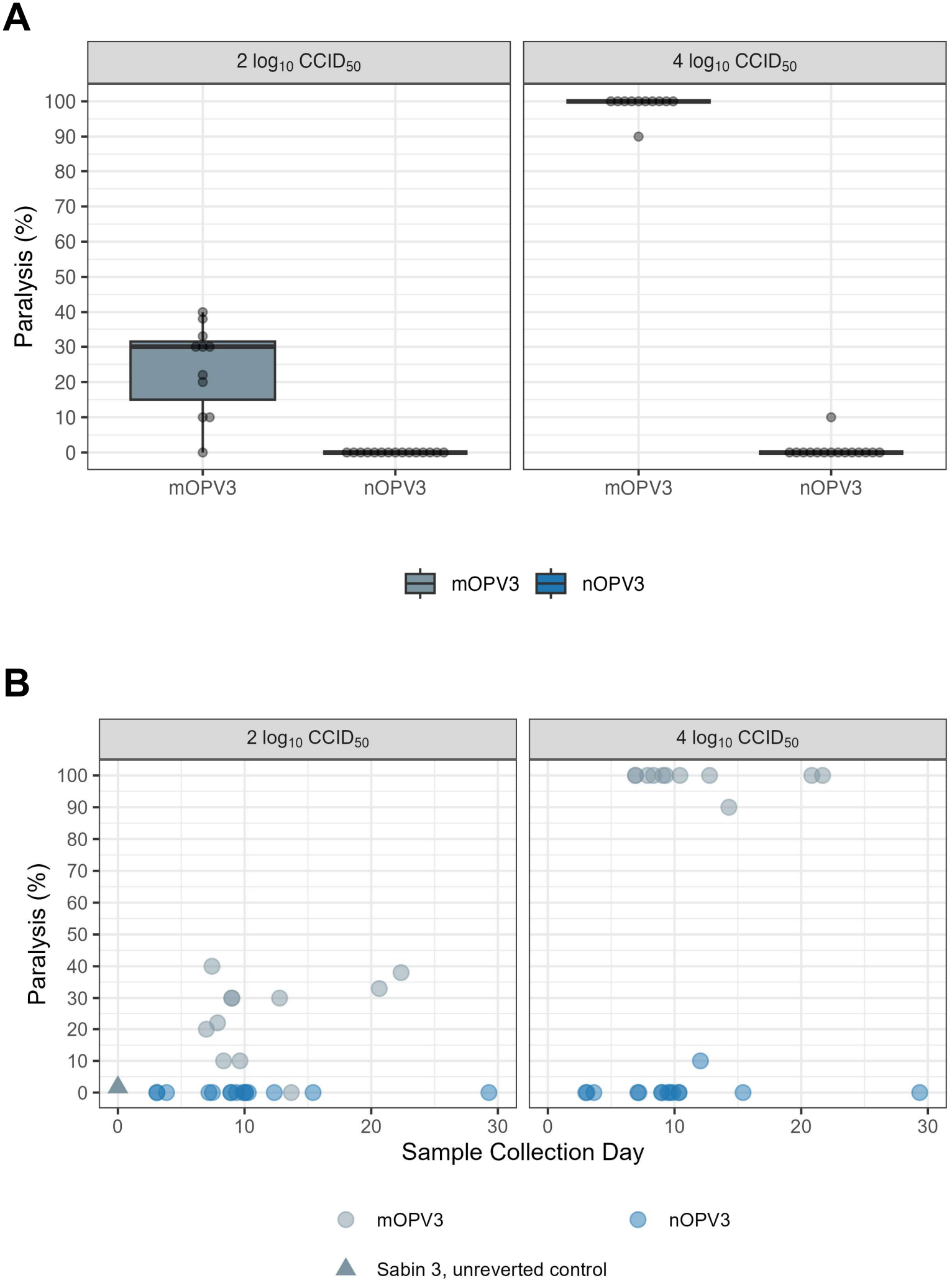
Neurovirulence of shed type 3 viruses as measured in TgPVR mice. Paralysis rates per EES are shown as measured in the mTgmNVT assay following intraspinal inoculation with 2 log_10_ or 4 log_10_ CCID_50_ of the indicated virus. (A) Percent paralysis per EES are shown by target inoculum dose and comparatively evaluated between vaccines. Displayed are the median (horizontal line), first and third quartiles (lower and upper box boundaries, respectively), with whiskers extending to the largest (smallest) value within 1.5 times the inter-quartile range of the upper (lower) box boundary. (B) Paralysis rates per EES are indicated as a function of stool sample collection day at indicated target inoculum dose. The paralysis rate measured for the unreverted Sabin 3 control virus averaged across all assay runs is indicated as a Day 0 reference.

### NGS of shed type 3 viruses

NGS was performed on 11 EES and 25 FTS from mOPV3 recipients (Table S2). Reversion at one or more of the known Sabin 3 attenuating sites was observed for the majority of mOPV3 samples (Figure 5 and Table S16). This included the primary site of attenuation in the Sabin 3 5’UTR at nucleotide 472 (U472C) [32–34], which resides in a stem structure within domain V and in a UG base pair with nucleotide 537. Nucleotide 472 rapidly reverts to a C in mOPV3 vaccinees, which increases the thermodynamic stability of domain V structure via a CG base pairing with 537 and in turn increases neurovirulence. All mOPV3 EES causing high paralysis rates in mice at the 4 log_10_ CCID_50_ dose had at least one of these variants.

**Figure 5.**
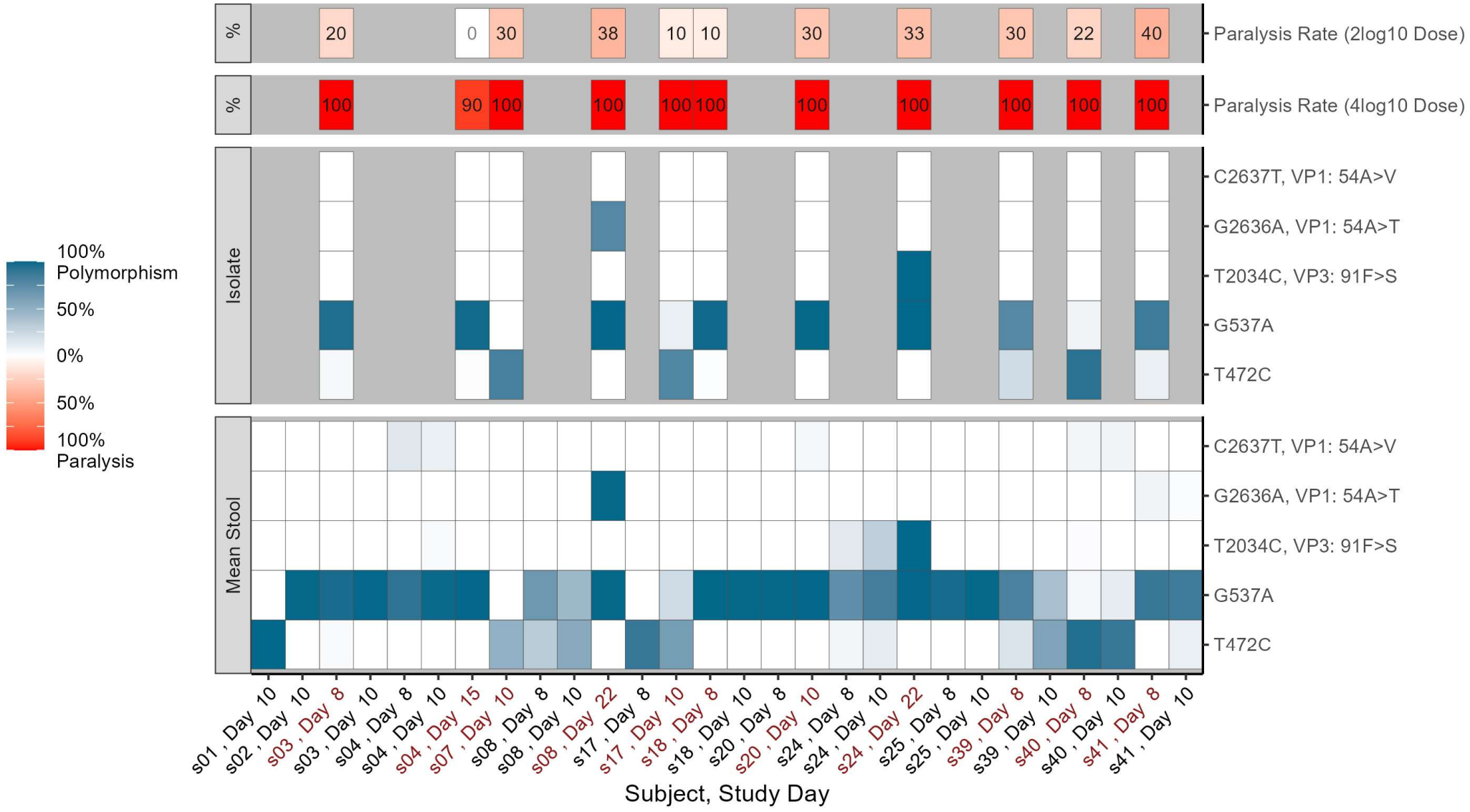
Frequency of mOPV3 polymorphisms at known attenuation sites or other positions of interest, aligned with mTgmNVT results. Polymorphism frequencies (blue color gradient) shown aligned with measured mouse paralysis results (red color gradient) for each EES and FTS evaluated from mOPV3 recipients. Blinded subject ID (‘sXX”) and stool sample collection day are noted on the x-axis, with EES samples indicated in red font and FTS indicated in black font. Variants are reported if present at >5% in any one sample or present in at least two replicates at >1%. Top panel of polymorphism data corresponds to NGS results from cell culture-amplified materials (from EES only), while the bottom panel corresponds to NGS results from stool (from EES and/or FTS). Amino acid associated with variant indicated on y-axis, if applicable. For each EES, the paralysis rate determined at each dose tested in the mTgmNVT assay is indicated above the corresponding NGS data. White cells = variant not detected. Grey cells = sample or result not available.

A mutation in the complementary 537 nucleotide (G537A) has been found in some Sabin 3-like shed virus isolates [35] and occurs at low levels in some Sabin OPV3 seed strains and manufactured lots (Javier Martin, personal communication), which importantly have passed neurovirulence testing for lot release. This includes the SOJ-based source of mOPV3 used for this study [18], which likely accounts for the high G537A frequency in shed mOPV3 samples (Figure 5). The UA pairing that G537A provides does thermodynamically strengthen domain V and diminishes attenuation, but to a lesser extent than the U472C variant (Figure S2) [36].

In addition to the 5’UTR variants, two mOPV3-associated capsid revertants were consistently detected at VP1-054 (A>V or A>T) and VP3-091 (F>S). VP3-091 is the major determinant of the Sabin 3 temperature-sensitive phenotype [32, 37, 38]. While back-mutations to the wildtype serine do occur, it is common for second-site mutations to arise (including at VP1-054) which suppress the phenotype (Figure 5) [35, 39]. Many shed mOPV3 viruses contained multiple such reverting mutations.

A multitude of mOPV3 SNPs in other regions met reporting criteria (Figure S10, Tables S17-18). Many are largely uncharacterized without known phenotype, although some have been reported at low frequencies in mOPV3 vaccine batches and in shed Sabin 3 isolates [35] [40]. The variant at VP3-077 maps to the 3b antigenic site [31].

NGS was performed on 15 EES and 17 FTS from nOPV3 recipients (Table S2). Importantly, no reverting polymorphisms were observed in S15 domain V of shed nOPV3. Only one domain V variant (A566G) met reporting criteria (Figure 6), which is a mutation of an nOPV engineered change in domain V to the Sabin nucleotide, which weakens, rather than strengthens the dinucleotide pairing. This variant was present in one of two D10 stool replicates (15.2%) and the cell culture amplified material (3.3%) from a single participant (Figure 6, Table S19). It was also present in one of two D8 stool replicates at 1.3% for a second subject but was not present in that participant’s D10 stools or cell culture isolate (Table S19). This variant was also reported at low frequencies in prior nOPV2 studies [3, 4]. While this variant was identified in the only nOPV3 EES demonstrating mouse paralysis (10% paralysis, at the higher 4 log_10_ CCID_50_ dose), it is not expected to contribute to attenuation loss. Instead, the higher frequency variants present in the other 5’ UTR regions (Figure 6, Table S10) known to impact nOPV attenuation are the likely contributors.

**Figure 6.**
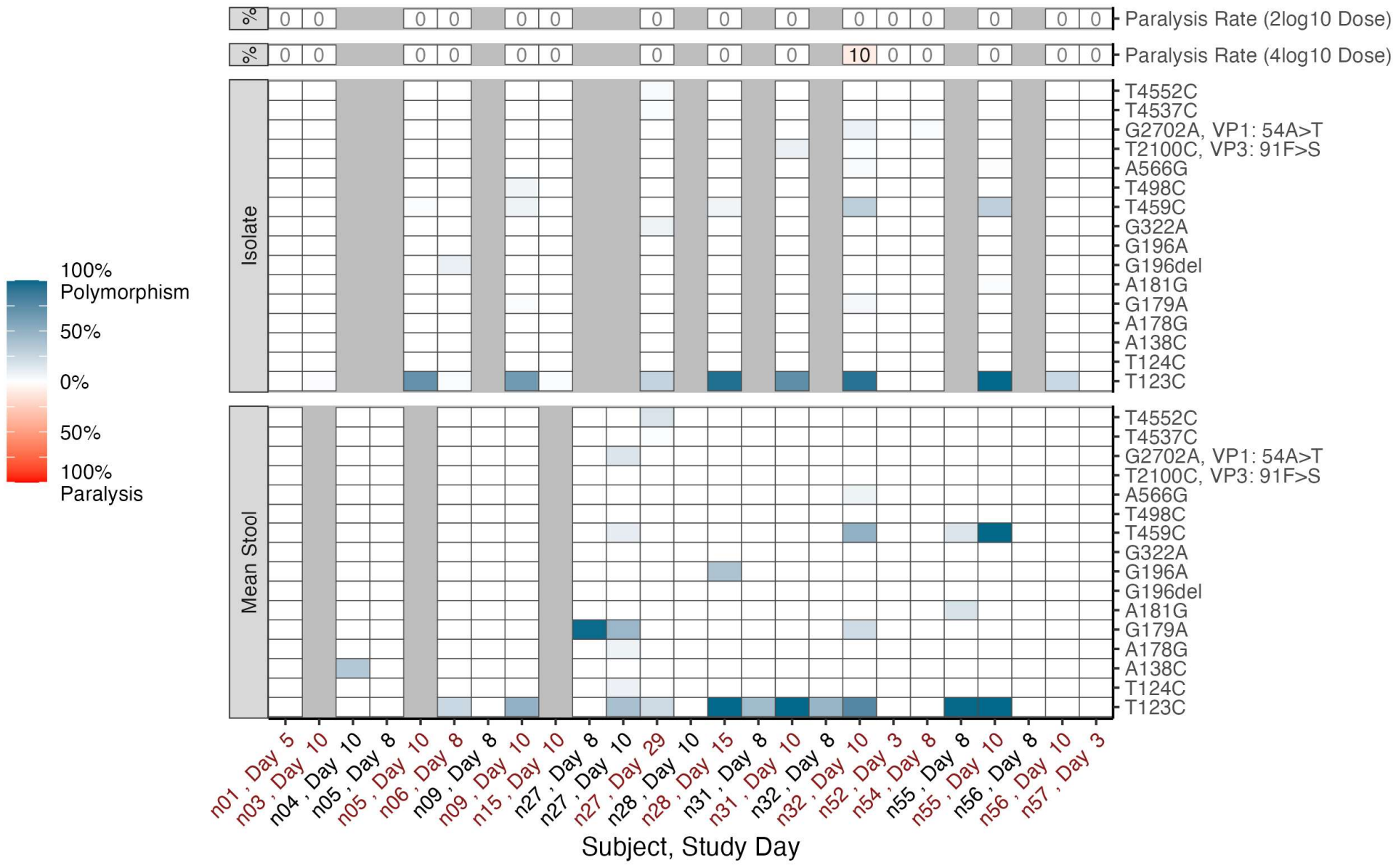
Frequency of nOPV3 polymorphisms at known attenuation sites or other positions of interest, aligned with mTgmNVT results. Polymorphism frequencies (blue color gradient) shown aligned with measured mouse paralysis results (red color gradient) for each EES and FTS evaluated from nOPV3 recipients. Blinded subject ID (‘nXX”) and stool sample collection day are noted on the x-axis, with EES samples indicated in red font and FTS indicated in black font. Variants are reported if present at >5% in any one sample or present in at least two replicates at >1%. Top panel of polymorphism data corresponds to NGS results from cell culture-amplified materials (from EES only), while the bottom panel corresponds to NGS results from stool (from EES and/or FTS). Amino acid associated with variant indicated on y-axis, if applicable. For each EES, the paralysis rate determined at each dose tested in the mTgmNVT assay is indicated above the corresponding NGS data. White cells = variant not detected. Grey cells = sample or result not available.

No unusual nOPV3 variants were observed in other 5’ UTR functional domains or in engineered nOPV modifications. As observed for nOPV1, cre5 mutations at nucleotide 123 were observed at variable levels near 100%. Mutations in nucleotide 179 within cre5 were also observed, either alone or in combination with variants at 123. Also observed were the A181G and C121U polymorphisms. These cre5 polymorphisms, described in prior studies of nOPV2, strengthen the hairpin structure [2–4, 13]. Two newly reported cre5 polymorphisms at nucleotides 124 and 178 were also observed (Figure 6, Table S19). These positions lie opposite each other, forming a U-A dinucleotide pair. A single D10 stool replicate from one participant yielded a double variant of T124C and A178G, which would result in a slightly stronger C-G pairing. However, it was not present in the participant’s D8 or D26 stool or cell culture material, and no mouse paralysis was observed from the D26 EES.

Much like shed nOPV1 and nOPV2 [13], two single domain II variants were observed, a deletion in nucleotide 196 (reported as G196del) and a G196A SNP. These likely strengthen the IRES secondary structure. Variants were also noted at positions G322A, U459C, and U498C, which reside within domain IV of the 5’ UTR and represent back-mutations to the wild type 2 residues. These domain IV changes likely stabilize the IRES structure and may relate to adaptation of viral fitness. All three domain IV SNPs were observed in past studies of nOPVs [2–4, 13, 15]. While G322A and U498C were observed rarely and with low frequency, U459C was observed with regularity in shed nOPVs. This variant corresponds to nucleotide 398 in Sabin 2, with variants at that position understood to be important to the genetic evolution of Sabin 2 towards decreased attenuation.

Prior work has shown that cre5 and IRES variants may slightly decrease nOPV attenuation individually, with impact magnified when such variants are present in combination (though remaining well below the neurovirulence of reverted Sabin strains) [7, 15]. Accordingly, as anticipated, some nOPV3 samples in this study did contain combinations of cre5 and IRES variants, with the majority demonstrating no mouse paralysis (Figure 6). The sole nOPV3 EES with any observable paralysis (10%, only at the higher 4 log_10_ dose) contained a combination of U123C (93.04%), G179A (4.77%), and U459C (30.01%) variants (Table S10).

No SNPs impacting the engineered nOPV3 modifications in 3D-polymerase were observed. Two variants in the engineered cre knockout region were observed at U4552C and U4537C (Figure 6), in a single D29 EES from one participant. The two SNPs are neither paired nor strengthening and would not restore native cre function, based on structure prediction.

Mutations at secondary attenuation sites within the nOPV3 capsid region were anticipated and largely mirrored those observed in shed mOPV3, including reversion at VP1-054 and VP3-091 (Figure 6, Table S20). They occurred at lower frequencies in shed nOPV3 than shed mOPV3 and did not yield substantial nOPV1 attenuation loss.

Other nOPV3 SNPs associated with amino acid changes and reaching consensus or fixed levels were observed in either a single participant or single replicate each (Figure S11, Table S21). No known phenotypes associated with these variants have been reported nor do their positions within the genome generally raise concern given their limited presence within the shed nOPV3 samples.

## Discussion and Conclusions

The primary objective of nOPV development has been to substantially reduce the potential for reversion to virulence observed with Sabin OPVs following replication in the gut. Our results, drawn from a combination of NGS and mTgmNVT applied to clinically shed virus, demonstrate strong support for improved genetic stability of nOPV1 and nOPV3, building upon results observed in preclinical studies and drawing parallels from prior clinical evaluations of nOPV2 [2–4] as well as substantial data from nOPV2 deployment.

As expected, Sabin mOPV1 and mOPV3 reverted rapidly, mainly at the primary attenuation sites in domain V and often in combination with reversions at other key structural and nonstructural genome sites, with these genetic reversions appearing soon after vaccination. Accordingly, these shed Sabin viruses demonstrated high paralysis rates in the mouse model, much higher than that exhibited by the parental Sabin OPV vaccines (Figures 1B, 4B; Tables S5, S8) [18].

In contrast, shed nOPV1 and nOPV3 demonstrated improved genetic stability. Observed variants aligned well with what is known about the nOPV2 backbone evolution, particularly in the 5’UTR, and variants observed in Sabin-origin capsid regions generally offered limited fitness gains. Importantly, these variants maintained an attenuated phenotype during replication in the human gut, with minimal neurovirulence potential in the mouse model, and significantly lower mouse paralysis rates at each dose level, for each nOPV relative to its type-matched Sabin-strain comparator. These results are supportive of enhanced nOPV1 and nOPV3 phenotypic stability compared to their Sabin counterparts.

Importantly, there was no loss of engineered nOPV modifications nor any reverting mutations in domain V for shed nOPV1 or nOPV3. The nOPV S15 domain V design is stabilized through exclusive use of C-G and U-A genetic pairs in stem regions (Figure 7). As a result, strengthening of a base-pair would require two specific mutations in the same virus. That is, a U-A base-pair would require either simultaneous mutation of both positions or sequential A to G and then U to C changes to become a stronger G-C pair. The absence of nOPV1 and nOPV3 genetic variants showing such pair strengthening is consistent with the predicted genetic stability of the engineered design. Of the five nOPV1 variants in domain V that were observed in the current data set, four were only confirmed in one replicate. The fifth, a C578U variant, was confirmed in both stool replicates as well as in cell culture amplified material but for only a single nOPV1 recipient. No known phenotype is directly associated with this SNP, however studies in which this lower domain V stem region is disrupted typically result in viruses with lowered fitness [41]. Furthermore, no paralysis was observed in the mTgmNVT model for any of the nOPV1 EES featuring any of these domain V variants. Only a single domain V variant arose in shed nOPV3. This A566G mutation does constitute a change in a nOPV engineered site back to the original Sabin nucleotide. However, this variant does not impact any potential dinucleotide pairing, rather it is located in a small domain V loop with the stabilized domain V structure retained (Figure 7). The A566G variant has also been reported at low frequencies in prior nOPV2 genetic stability studies in children and infants [3, 4]. The nature of these shed nOPV1 and nOPV3 domain V variants is in stark contrast to the rapid genetic reversion and selection that was observed in that same region for the majority of shed mOPV1 and mOPV3 samples, which resulted in high levels of phenotypic reversion and loss of attenuation within the mouse model.

**Figure 7.**
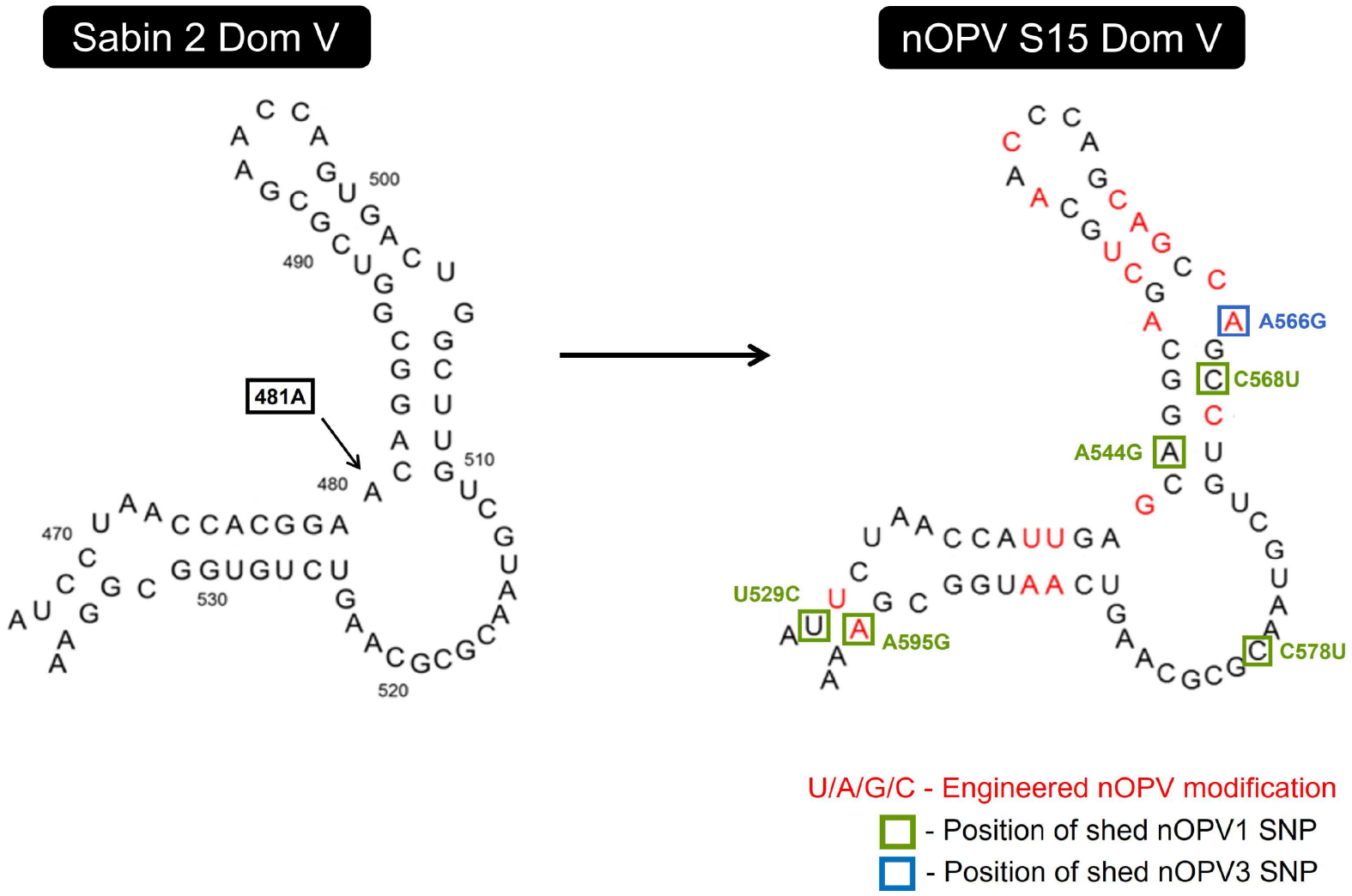
Polymorphisms observed in shed nOPV mapped onto predicted RNA secondary structure of S15 domain V. The predicted RNA secondary structure for the Sabin 2 domain V is compared to the modified S15 domain V present in nOPV. The key site of reversion in Sabin 2 is noted at position 481. Engineered S15 domain V modifications are shown in red text. Positions of variants observed in shed nOPV1 or nOPV3 are shown in green or blue boxes, respectively.

No unusual variants were observed in other 5’ UTR domains or nOPV engineered regions in shed nOPV1 or nOPV3. Polymorphisms in the relocated cre5 region that have been regularly observed in shed nOPV2 were also observed in shed nOPV1 and nOPV3. These variants have been predicted to minimally increase virus fitness likely through strengthening of secondary structures within these regions. Also similar to what has been observed with shed nOPV2, combinations of variants in these 5’ UTR positions were present in shed nOPV1 and nOPV3. The cumulative impact of multiple 5’UTR variants can result in measurable changes in neurovirulence; however, nOPVs featuring these variant combinations still remain much more attenuated than their Sabin counterparts with single domain V revertants. Accordingly, while the only two nOPV1 EES that resulted in any neurovirulence within the mouse model do contain combinations of variants in these 5’ UTR positions (Table S9), a low percentage of 10-20% paralysis resulted even at the higher 3 log_10_ dosage. Likewise, the only nOPV3 EES that resulted in any paralysis contained multiple 5’ UTR variants (Table S10), though importantly a similar constellation of variants was observed among other nOPV3 EES that showed no paralysis. These data demonstrate that shed nOPV1 and nOPV3 containing several variants still remain far more attenuated when compared to their reverted Sabin counterparts, consistent with previous evidence using molecular clones [7, 15].

As anticipated, there was accumulation of mutations at secondary attenuation sites within the capsid regions of shed nOPV1 and nOPV3, since the design strategies did not include modifications to prohibit such variants. This includes known Sabin secondary attenuation determinants [30, 32, 34, 37, 38] which could be anticipated to contribute to a decrease in attenuation when present in combination with 5’UTR variants. However, these capsid variants do not appear to be significant drivers of loss of attenuation in nOPV1 or nOPV3, as their presence alone does not lead to an observable loss of attenuation even when present at high frequencies. While it is not possible to directly map these results to risk of paralysis in humans, the data support the superior genetic and phenotypic stability of nOPV1 and nOPV3 compared to their Sabin OPV counterparts, which, in turn, supported the progression of nOPV1 and nOPV3 to Phase 2 clinical testing in relevant target populations, including previously vaccinated children and infants, as well as polio vaccine naïve neonates (NCT05644184, NCT05654467). These studies will include additional examination of the genetic stability of nOPV1 and nOPV3 shed from infants.

Polio eradication remains an achievable goal, but it will require steadfast continued commitment to robust surveillance and sweeping routine immunization programs. Creative new tools are being developed to bolster these endeavors, with nOPV1 and nOPV3 providing promising alternatives to Sabin OPV strains.

## Data Availability

All data produced in the present study are available upon reasonable request to the authors.

## Acknowledgements

This work was supported by the Gates Foundation (INV007007). Investigator support was provided by the U.S. National Institute of Allergy and Infectious Diseases, National Institutes of Health, under awards K23AI175660 (JWC) and P20GM125498 (JWC). We express our gratitude to the teams at Cerba Research EU for execution of the neurovirulence and next-generation sequencing assays, with particular thanks to Geunho Choi. We would like to thank Annelet Vincent, Ray Campagnoli, and Ling Wei at the U.S. Centers for Disease Control and Prevention for contributions to the stool testing pipeline. We would also like to thank the participants and the team at the clinical sites for conducting the phase 1 trial. The findings and conclusions in this report are those of the authors and do not necessarily represent the official position of the U.S. Department of Health and Human Services, U.S. Centers for Disease Control and Prevention, or other contributing agencies. All authors attest they meet the ICMJE criteria for authorship.

## CRediT Authorship Contribution Statement

**Jennifer L Konopka-Anstadt:** Conceptualization; Supervision; Methodology; Formal analysis; Visualization; Writing – Original draft. **Laina D Mercer:** Conceptualization; Methodology; Formal analysis; Visualization; Software; Writing – Original draft. **Carrie Trujillo:** Conceptualization; Project administration; Writing – Review & editing. **Arlene C Seña:** Investigation; Resources; Writing – Review & editing. **E Ross Colgate:** Investigation; Resources; Writing – Review & editing. **Jessica W Crothers:** Investigation; Resources; Writing – Review & editing. **Peter F Wright:** Investigation; Resources; Writing – Review & editing. **Mohamed Al-Ibrahim:** Investigation; Resources; Writing – Review & editing. **Chris Lamberigts:** Investigation; Resources; Data curation; Writing – Review & editing. **Jeroen Strating:** Investigation; Resources; Data curation; Writing – Review & editing. **Talha Abid:** Investigation; Resources; Data curation; Writing – Review & editing. **Bernardo A Mainou:** Investigation; Resources; Data curation; Writing – Review & editing. **Cara C. Burns:** Investigation; Resources; Data curation; Writing – Review & editing. **Raul Andino:** Resources; Writing – Review & editing. **Erman Tritama:** Resources; Writing – Review & editing. **Andrew Macadam:** Resources; Methodology; Formal analysis; Writing – Review & editing**. Ananda S Bandyopadhyay:** Conceptualization; Writing – Review & editing**, John O Konz:** Conceptualization; Supervision; Formal analysis; Writing – Review & editing**, Chris Gast:** Conceptualization; Supervision; Formal analysis; Writing – Review & editing

## Author Declarations

The authors declare that they have no known competing financial interests or personal relationships that could have appeared to influence the work reported in this paper.

## Clinical Trials

The results of this clinical trial and any associated work have been posted in a registry. This clinical trial was registered with number NCT04529538 (ClinicalTrials.gov).

## Studies in Humans

This study was performed in compliance with relevant laws, regulatory frameworks and guidelines where the research took place. This study was approved by the Advarra Institutional Review Board and the University of Vermont Institutional Review Board (Approval No. Pro00045927 and STUDY00001242).

Written informed consent to take part in the study and to publish the article has been obtained from all participants or their legal representatives. The privacy rights of participants have been observed.

This study includes human biological materials, and consent was obtained by donors, or their next of kin or legal representatives, for use in this study and for publication of the article. The samples used in this research were not sourced from executed prisoners or prisoners of conscience.

## Animal Ethics

This study was conducted in accordance with Dutch and European animal ethical standards (Dutch Experiments on Animals Act (Wet op de dierproeven, Wod), implementing Directive 2010/63/EU, and in accordance with the Guide for the Care and Use of Laboratory Animals (8th edition, National Research Council, 2011)).

The overarching project license was approved by the Central Authority for Scientific Procedures on Animals (Centrale Commissie Dierproeven, CCD, project license no. AVD27700202216268 following ethical review by the Dutch Animal Experiments Committee (Dierexperimentencommissie, DEC). Individual experimental protocols were reviewed and approved by the local Animal Welfare Body of Cerba Research EU (Instantie voor Dierenwelzijn, IvD, protocol no. AVD27700202216268-WP02).

