## Supplemental Info for "Enhanced genetic and phenotypic stability of novel type 1 and type 3 oral polio vaccine viruses shed from adult recipients"

### Supplemental Information and Figures

#### Development of mTgmNVT assay for poliovirus types 1 and 3

To establish type-specific assay parameters for the poliovirus (PV) modified transgenic mouse neurovirulence test (mTgmNVT), the neurovirulence of putative type 1 and type 3 control and reference viruses was assessed in several development runs. In these tests, mice transgenic for the PV receptor (TgPVR) were inoculated intraspinally at various doses with putative control and reference viruses of varying neurovirulence levels. This setup enabled an evaluation of the ability of the mTgmNVT to differentiate between viruses with various levels of attenuation and reversion. Based on the outcome of the assay development described below, the two-dose assay format and validity criteria (i.e., number of mice, inoculation dose, and acceptable paralysis rate thresholds) were determined for the type 1 and type 3 mTgmNVT assays (Table S1).

##### *Determination of the optimal inoculation dose*

The goal of the mTgmNVT assay is the ability to discriminate between reverted Sabin 1 or Sabin 3 OPV viruses and reverted nOPV1 or nOPV3 viruses. To select the optimal dose level and number of mice to be tested, paralysis data were collected for putative control and reference viruses at a range of inoculation doses (Figures S1 and S2). A binomial logistic generalized linear regression model was fitted to the data obtained from each mTgmNVT, providing an estimate of mouse paralysis rate as a function of dose. These data show that control and reference viruses have the anticipated phenotype but also suggest that small deviations from the target dose can have a large impact on the paralysis rate. For example, a deviation from 2.0 to 2.5 $\log_{10}$ $CCID_{50}$ in the Sabin 1 reference strain SO+2/I results in modeled paralysis rate increase from 25% to 60% (Figure S1), while the same 0.5 $\log_{10}$ dose difference from 2.0 to 2.5 $\log_{10}$ $CCID_{50}$ in the Sabin 3 SOJ vaccine seed passaged 10 times (SOJ seed p10) results in a paralysis rate increase from 40% to 80% (Figure S2).

From the modeled paralysis rate estimates, the largest difference between Sabin 1 p11 (Sabin 1 that has reverted after 11 passages in cell culture) and nOPV1-123C/181G/215C (a cloned nOPV1 virus featuring mutations known to decrease attenuation) was determined. The largest difference in the curves was found around a dose of 2.5 $\log_{10}$ $CCID_{50}$. Next, a simulation approach was used to assess the power to statistically differentiate between reverted Sabin 1 and nOPV1 at different dose levels, over different numbers of subjects, number of mice, and amount of excess variability at different inoculation doses (Figure S3). A dose level of 2.5 $\log_{10}$ $CCID_{50}$ showed the highest overall power across all conditions and was determined to be the optimal dose level. Based on these results, 2.5 $\log_{10}$ $CCID_{50}$ was determined to be an appropriate inoculum dose level for the type 1 clinical samples.

For type 3, since minimal paralysis is observed from reverted nOPV3 strains, paralysis rate estimates were modeled using Sabin 3 strains. The largest difference between Sabin 3 SOJ seed p1 (unreverted Sabin 3), Sabin 3/537A and SOJ seed p10 (both reverted forms of Sabin 3) was determined to be at 3.0 $\log_{10}$ $CCID_{50}$ (Figure S2). Based on these results, 3.0 $\log_{10}$ $CCID_{50}$ was determined to be an appropriate inoculum dose level for the comparison of type 3 clinical samples.

However, at these optimal inoculation doses, the large impact of small deviations from the target dose and variation observed results in overlapping ranges of paralysis rates for the putative reverted (“positive”) control virus and the unreverted (“negative”) control viruses (Figures S4 and S5). This overlap complicates the identification of a single dose appropriate for both controls. For clinical specimens the impact of small deviations could similarly result in failure to differentiate between reverted and unreverted viruses if tested in a single-dose format. Given these challenges, a two-dose format was selected for both the type 1 and type 3 mTgmNVT assay. For type 1, it was determined that clinical specimens would be tested at 2.0 and 3.0 $\log_{10}$ $CCID_{50}$ to facilitate a model-based evaluation of samples at the optimal dose of 2.5 $\log_{10}$ $CCID_{50}$. For type 3, it was determined that clinical specimens would be tested at 2.0 and 4.0 $\log_{10}$ $CCID_{50}$ to facilitate a model-based evaluation of samples at the optimal dose of 3.0 $\log_{10}$ $CCID_{50}$. In the two-dose format, the unreverted (negative) control viruses are tested at the lower dose level and the reverted (positive) control viruses are tested at the higher dose level. A similar two-dose mTgmNVT format was qualified and used to support the assessment of nOPV2 genetic stability in clinical studies [1].

##### *Determination of suitable controls*

A suitable positive, i.e., reverted, virus control consistently causes a high level of paralysis in TgPVR mice at the proposed high inoculation dose. Data collected from the assay development runs (Figure S1) indicate that inoculation with Sabin 1 S1/480A at or near the targeted inoculation dose of 3.0 $\log_{10}$ $CCID_{50}$ results in the high paralysis rates anticipated for this domain V reverted Sabin 1 strain. Based on these results, S1/480A was selected as the type 1 “reverted” positive control virus to be tested in 20 mice for each assay run. The average modeled paralysis rate for S1/480A at 3.0 $\log_{10}$ $CCID_{50}$ based on the development runs was approximately 90% (Figure S4). The threshold for a valid assay was set to >64% (≥11/17) to ensure a low probability of rejecting runs that are within the expected variability at this paralysis rate while also minimizing the opportunity for runs with unusually low paralysis rates. These parameters also allow for up to 3 mouse exclusions due to procedural complications (e.g., trauma due to intraspinal inoculation procedure).

Both Sabin 1 p1 and SO+2/I were tested as putative negative, i.e., unreverted, controls to represent unreverted Sabin 1 during development runs. Initial tests were mostly run with Sabin 1 p1. While paralysis rates were similar for both strains (Figure S1), the SO+2/I virus is the WHO Sabin 1 standard and was therefore selected as the negative control virus to better ensure consistency from the standard source. The average modeled paralysis at 2.0 $\log_{10}$ $CCID_{50}$ based on the development runs was approximately 25% (Figure S4). The threshold for a valid assay (as tested in 10 mice) was set to <45% (≤4/9) to ensure a low probability of rejecting runs that are within the expected variability at this paralysis rate while also minimizing the opportunity for runs with unusually high paralysis rates. These parameters also allow for up to 1 mouse exclusion due to procedural complications.

A similar format was adopted for type 3, with controls tested at 2.0 $\log_{10}$ (10 mice) and at 4.0 $\log_{10}$ $CCID_{50}$ (20 mice) for the unreverted (negative) control virus Sabin 3 SOJ seed p1 and the reverted (positive) control virus Sabin 3 S3/537A, respectively (Figure S5). The threshold for a valid assay was set to >76% mice paralyzed (≥13/17) for S3/537A to ensure a low probability of rejecting runs that are within the expected variability at this paralysis rate while also minimizing the opportunity for runs with unusually low paralysis rates (and allowing for up to 3 mouse exclusions per run). The threshold for a valid assay was set to <34% mice paralyzed (≤3/9) for SOJ seed p1 to ensure a low probability of rejecting runs that are within the expected variability at this paralysis rate while also minimizing the opportunity for runs with unusually high paralysis rates (and allowing for up to 1 mouse exclusion per run).

##### *Summary*

To facilitate a comparative assessment of the neurovirulence potential of clinically shed Sabin versus nOPV strains for types 1 and 3, assay parameters and validity criteria were developed in a type-specific manner for the mTgmNVT. Based on the outcome of this assay development, the established two-dose assay parameters and validity criteria for the type 1 and type 3 mTgmNVT assays are summarized in Table S1.

For type 1 clinical samples, testing occurred at 2.0 and 3.0 $\log_{10}$ $CCID_{50}$, with comparisons between Sabin 1 and nOPV1 samples made at the modeled midpoint of 2.5 $\log_{10}$ $CCID_{50}$. For type 1 assay controls, S1/480A was selected as the positive “reverted” virus control with testing set at the 3.0 $\log_{10}$ $CCID_{50}$ dose, while SO+2/I serves as the negative “unreverted” Sabin 1 virus control with testing at the 2.0 $\log_{10}$ $CCID_{50}$ dose. The assay controls are monitored throughout testing of clinical specimens, with type 1 validity parameters set at >64% of mice paralyzed for the positive control virus and <45% of mice paralyzed for the negative control virus. Trending data from subsequent assay qualification runs indicated that the paralysis rate is consistently within acceptance criteria (Figure S6).

For type 3 clinical samples, testing occurred at 2.0 and 4.0 $\log_{10}$ $CCID_{50}$, with comparisons between Sabin 3 and nOPV3 samples made at the modeled midpoint of 3.0 $\log_{10}$ $CCID_{50}$. For type 3 assay controls, S3/537A was selected as the positive “reverted” virus control with testing set at the 4.0 $\log_{10}$ $CCID_{50}$ dose, while SOJ seed p1 served as the negative “unreverted” virus control with testing set at the 2.0 $\log_{10}$ $CCID_{50}$ dose. The assay controls are monitored throughout testing of clinical specimens, with type 3 validity parameters set at >76% of mice paralyzed for the positive control virus and <34% of mice paralyzed for the negative control virus. Trending data from subsequent assay qualification runs indicated that the paralysis rate is consistently within acceptance criteria (Figure S7).

**Table S1. Established assay parameters and validity criteria for mTgmNVT**

| Virus | | Target Dose ($CCID_{50}$)[1] | # of mice | Assay validity criterion[2] |
| --- | --- | --- | --- | --- |
| Type 1 | SO+2/I | 2 $\log_{10}$ | 10 | < 45% mice paralyzed |
| | S1/480A | 3 $\log_{10}$ | 20 | > 64% mice paralyzed |
| | EES | 2 $\log_{10}$<br>3 $\log_{10}$ | 10 at each dose | |
| Type 3 | SOJ seed | 2 $\log_{10}$ | 10 | < 34% mice paralyzed |
| | S3/537A | 4 $\log_{10}$ | 20 | > 76% mice paralyzed |
| | EES | 2 $\log_{10}$<br>4 $\log_{10}$ | 10 at each dose | |

[1]Inocula are back-titered following each NV run to determine the actual dose delivered. For a run to be considered valid, the actual dose for control viruses must be within +/- 0.3 $\log_{10}$ $CCID_{50}$ of the target dose. Otherwise, the full run is invalid and must be repeated. For any individual EES, the actual dose must be within +/- 0.5 $\log_{10}$ $CCID_{50}$ of the target dose. If the criterion is not met, testing of that individual EES must be repeated.

[2]In addition to the paralysis parameters, if >20% of mice are excluded from a control group then the assay run would not pass validity criteria and the entire impacted run would be repeated. If >20% of mice are excluded from an individual EES test group, that specific EES would not pass validity criteria and would be retested.

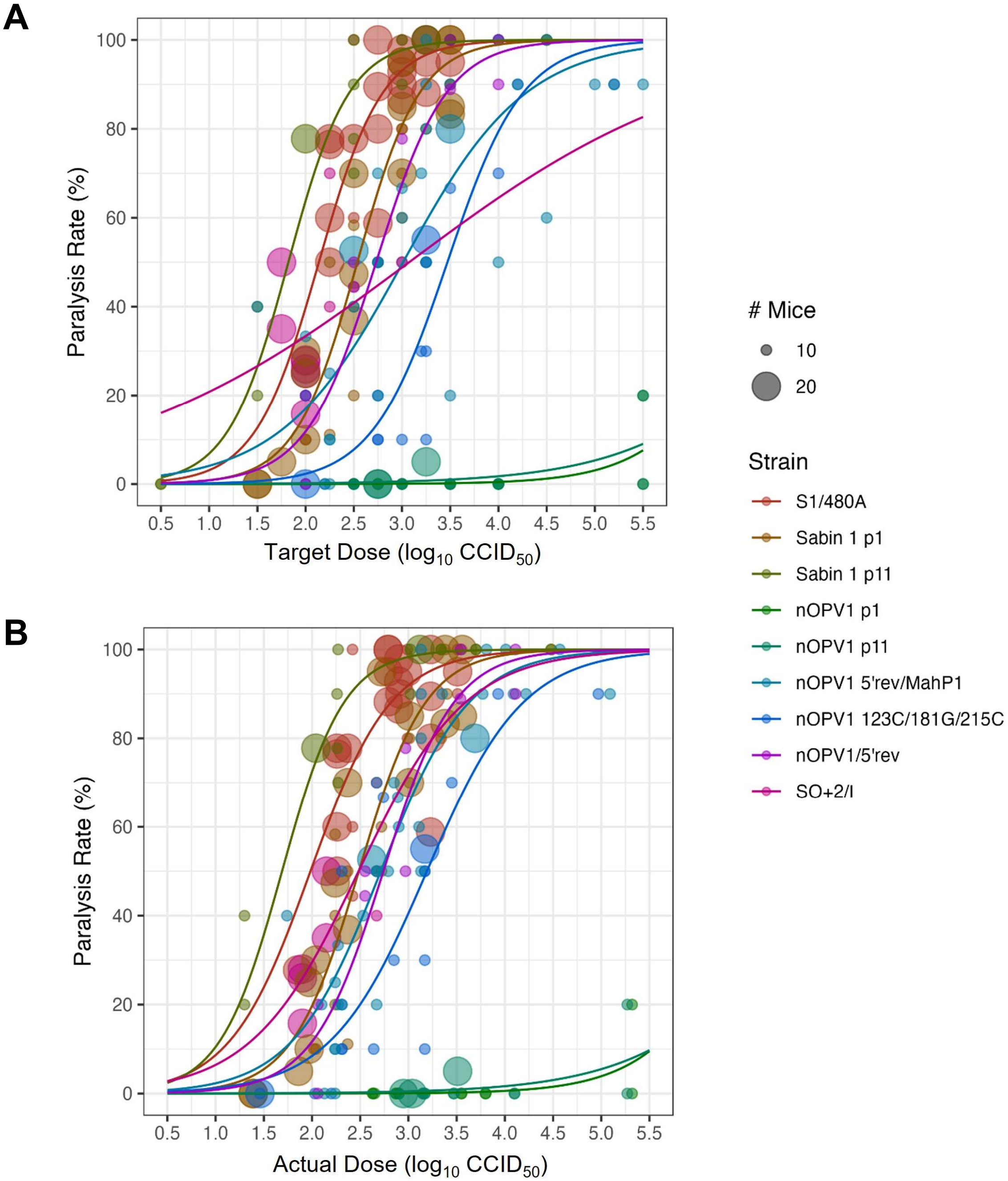


**Figure S1.** Summary of type 1 mTgmNVT development runs with paralysis rates at day 14 for each virus plotted against **A)** target dose versus **B)** actual dose (as determined by inoculum back titration).

SO+2/I: Sabin 1 reference strain; S1/480A: Sabin 1 clone containing the 480A variant within domain V; Sabin 1 p1: Sabin 1 clone passaged one time in cell culture; Sabin 1 p11: Sabin 1 clone passaged 11 times in cell culture; nOPV1 p1: nOPV1 clone passaged one time in cell culture; nOPV1 p11: nOPV1 clone passaged one time in cell culture; nOPV1 5’rev/MahP1: nOPV1 clone containing 5’ UTR variants 123C, 181G, 215C, 322A, 459C, and 498C, along with replacement of the Sabin 1 P1 region with wild type 1 strain Mahoney P1; nOPV1 123C/181G/215C: nOPV1 clone containing indicated 5’ UTR variants; nOPV1/5’rev: nOPV1 clone containing 5’ UTR variants 123C, 181G, 215C, 322A, 459C, and 498C

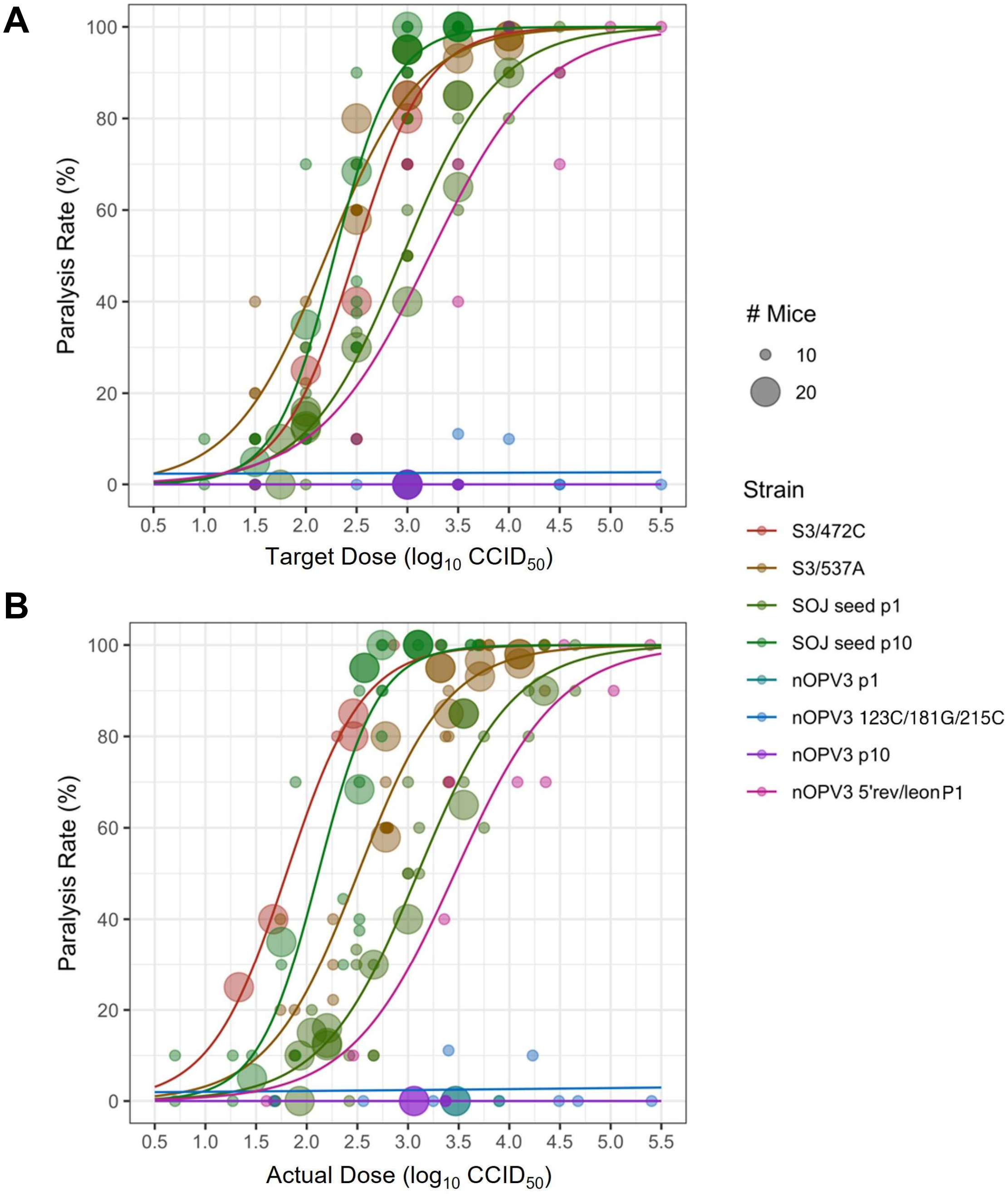


**Figure S2.** Summary of type 3 mTgmNVT development runs with paralysis rates on day 14 for each virus plotted against **A)** target dose versus **B)** actual dose (as determined by inoculum back titration).

S3/472C: Sabin 3 clone containing the 472C variant within domain V; S3/537A: Sabin 3 clone containing the 537A variant within domain V; SOJ seed p1: Sabin 3 reference strain passaged once in cell culture; SOJ seed p10: Sabin 3 reference strain passaged 10 times in cell culture; nOPV3 p1: nOPV3 passaged once in cell culture; nOPV3 123C/181G/215C: nOPV3 clone containing indicated 5’ UTR variants; nOPV3 p10: nOPV3 passaged 10 times in cell culture; nOPV3 5’rev/LeonP1:nOPV3 clone containing 5’ UTR variants 123C, 181G, 215C, 322A, 459C, and 498C

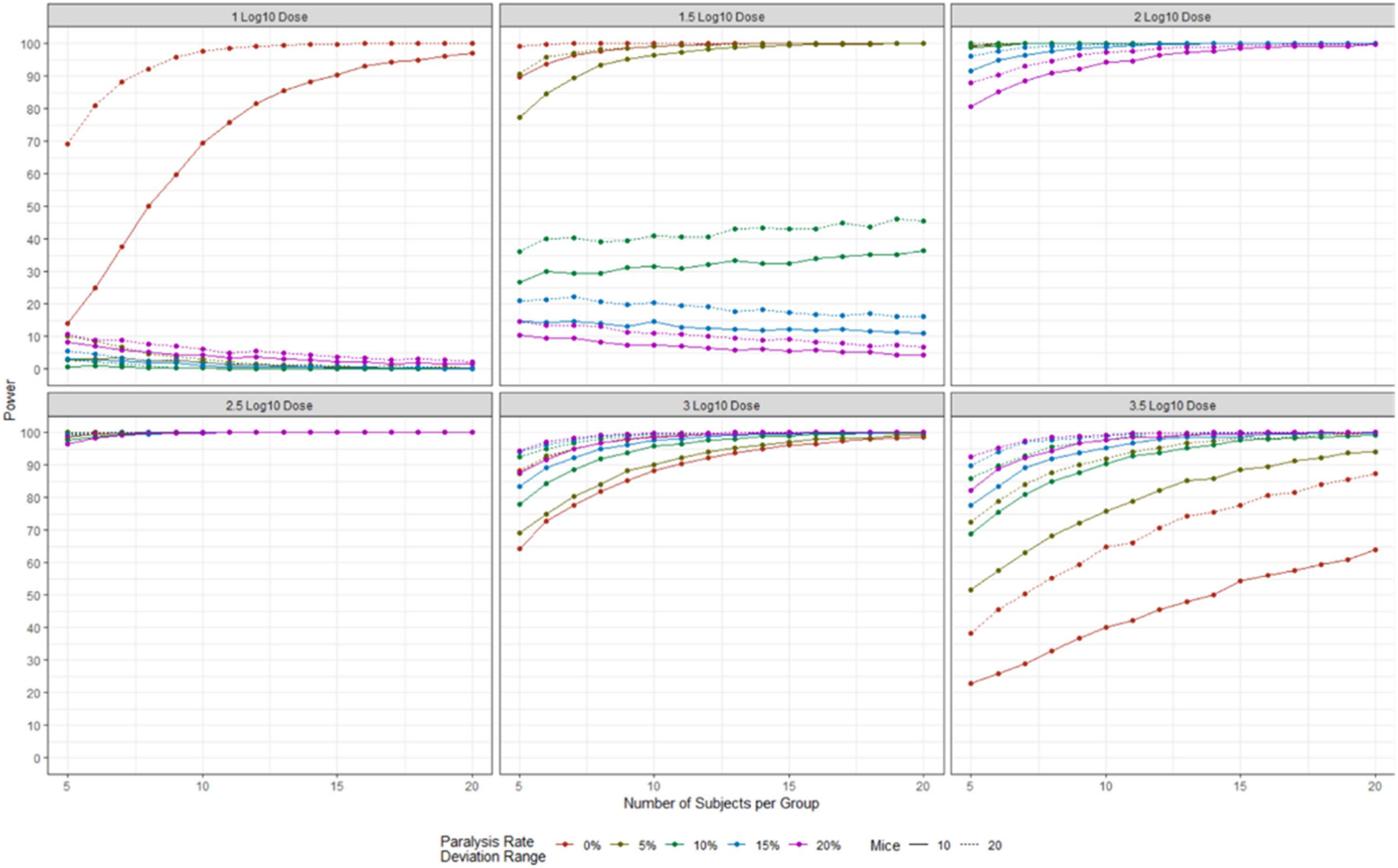


**Figure S3.** Simulation results of varying the number of subjects, number of mice, and amount of excess variability at different inoculation doses for type 1. Line color indicates the excess variability in paralysis rate at dose levels from 1.0 $log_{10}$ to 3.5 $log_{10}$ $CCID_{50}$ in 5% increments (0-20% in brown, olive, green, blue, and purple, respectively) with 10 (solid lines) or 20 mice (dashed lines).

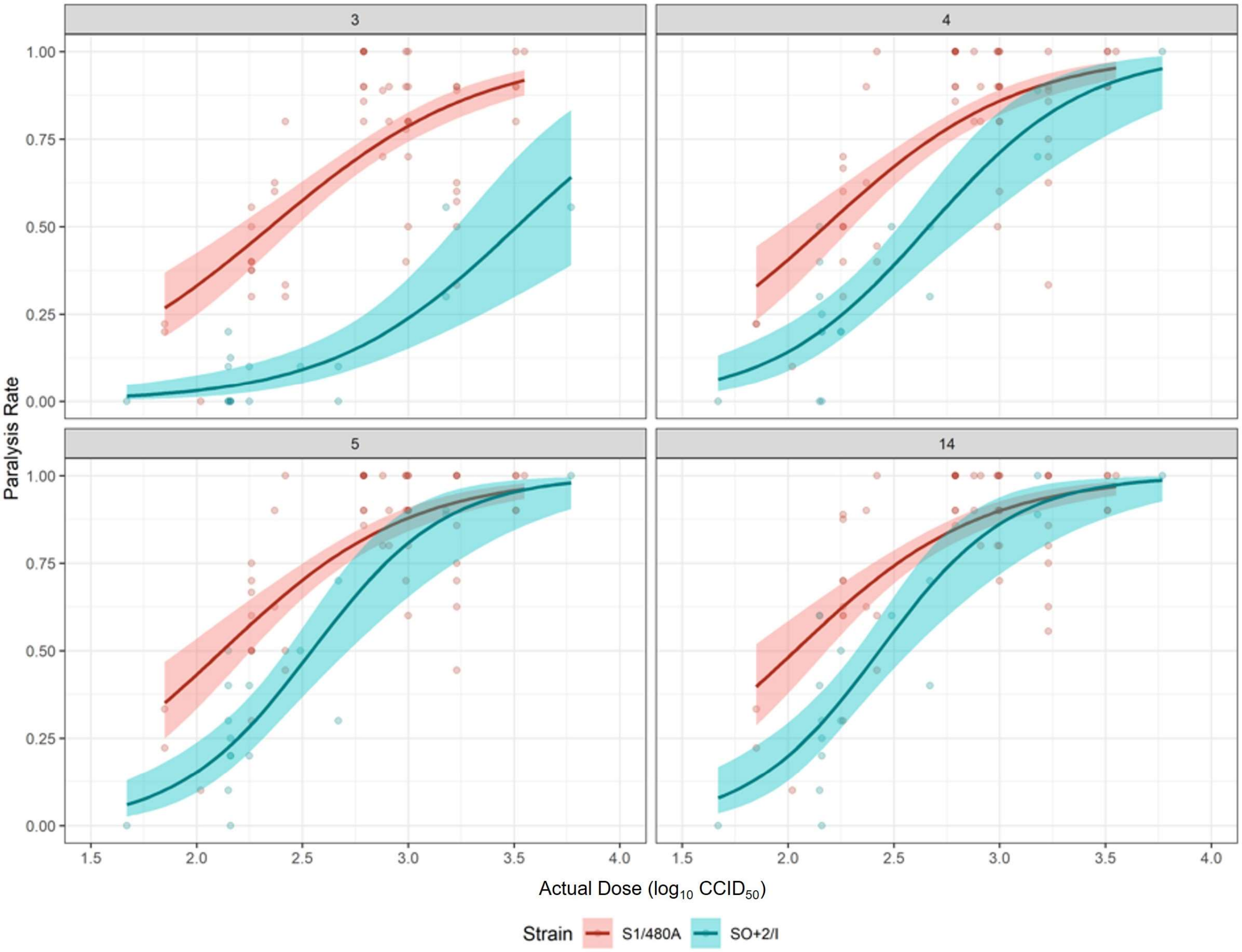


**Figure S4.** Modeled and observed paralysis rates by assay day (day 3, 4, 5 and 14) for Sabin 1 “reverted” positive control strain S1/480A and Sabin 1 “unreverted” negative control reference strain SO+2/I.

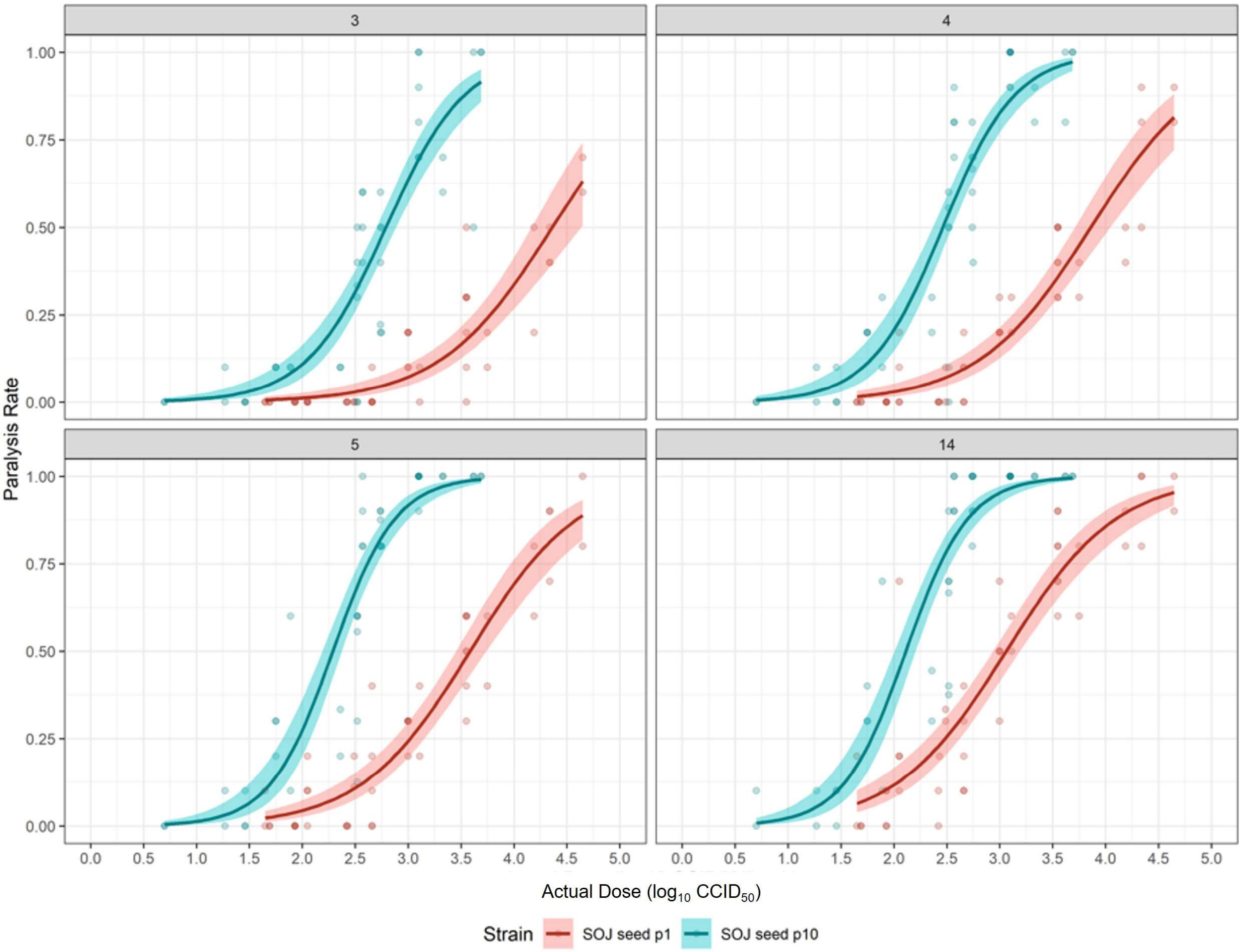


**Figure S5.** Modeled and observed paralysis rates by assay day (day 3, 4, 5, and 14) for Sabin 3 “reverted” positive control SOJ seed p10 strain and Sabin 3 “unreverted” SOJ seed p1 strain.

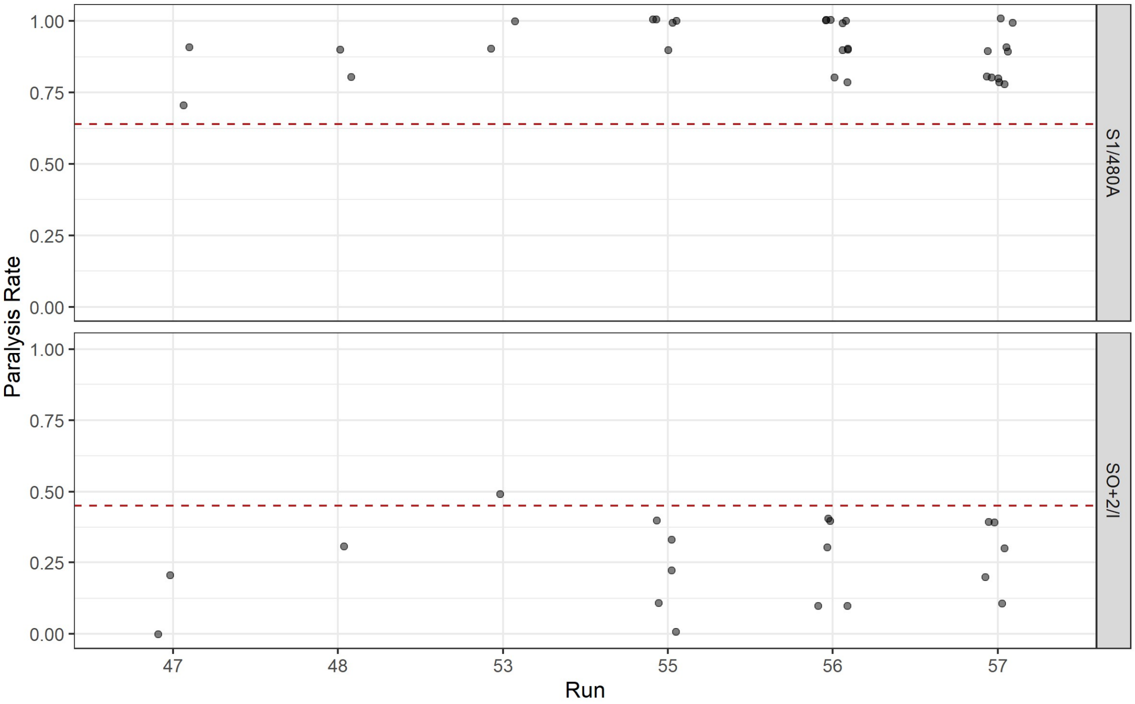


**Figure S6.** Control trending for type 1 over several mTgmNVT development runs. Dashed red lines indicate validity criteria set for paralysis rates (>64% for S1/480A; <45% for SO+2/I).

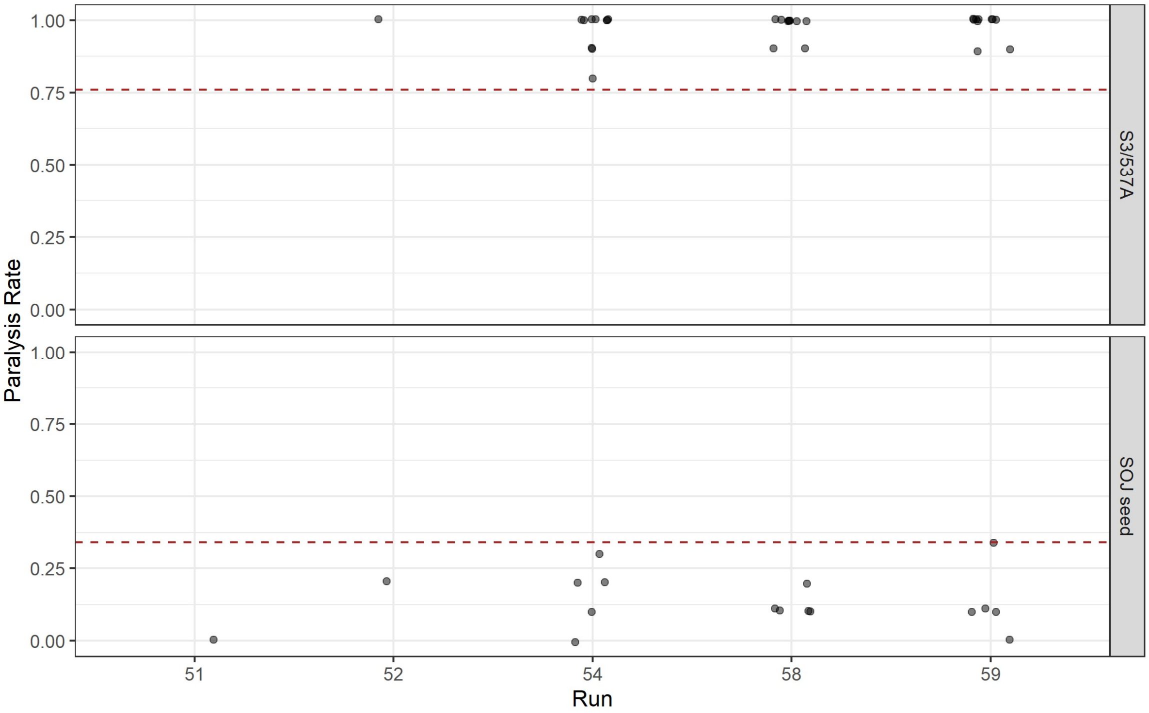


**Figure S7.** Control trending for type 3 over several mTgmNVT development runs. Dashed red lines indicate validity criteria set for paralysis rates (>76% for S3/537A; <34% for SOJ seed).

**Table S2. Summary of samples evaluated for genetic stability.**

| | Type 1 | | Type 3 | |
|---|---|---|---|---|
| | **Sabin mOPV1** | **nOPV1** | **Sabin mOPV3** | **nOPV3** |
| **Vaccinated participants** | 20 | 20 | 19 | 17 |
| **FTS stools successfully evaluated by NGS**[1] | 16 at D10, (31)<br>6 at D15, (10) | 11 at D10, (16)<br>4 at D15, (7) | 11 at D8, (22)<br>14 at D10, (25) | 9 at D8, (14)<br>8 at D10, (13) |
| **Evaluable EES versus total eligible EES**[2] | 18/18 | 10/11 | 11/13 | 15/15 |
| **EES day (D) range**[3] | D5-D22 | D5-D15 | D8-D22 | D3-D29 |
| **EES *stools* successfully sequenced via NGS versus total evaluable EES**[4] | 18/18, (36) | 7/10, (12) | 11/11, (21) | 12/15, (18) |
| **EES cell culture-amplified *isolates* successfully sequenced via NGS versus total evaluable EES**[5] | 18/18 | 9/10 | 11/11 | 15/15 |
| **EES cell culture-amplified isolates successfully NV tested versus total evaluable EES**[6] | 18/18 | 9/10 | 11/11 | 15/15 |

[1]Count includes only those FTS STSPs that were successfully sequenced via NGS or were not otherwise excluded as non-evaluable (see below). First value reflects the number of unique FTS STSPs evaluated from individual participants for each day of collection (day 10, day 15), with value following in parentheses reflecting the total number of FTS STSP replicates successfully sequenced (maximum of two replicates per participant).

[2]Number of EES from individual participants that were evaluable versus the total number of samples that were originally eligible as EES. One eligible nOPV1 EES and two eligible mOPV3 EES were excluded from analysis due to findings described below, under “*Description of EES Exclusions*.”

[3]Nominal study days shown.

[4]Number of EES STSPs from individual participants that were successfully sequenced via NGS versus the total number of evaluable EES. The value in parentheses reflects the total number of EES STSP replicates successfully sequenced (maximum of two replicates per participant). Note, some overlap occurred between samples selected as FTS and those that eventually qualified as EES-eligible (8 x mOPV1, 4 x nOPV1, 8 x mOPV3, 10 x nOPV3). In those cases, the samples are tallied in both the FTS and EES categories.

[5]Number of EES cell culture isolates derived from individual participants that were successfully sequenced via NGS versus the total number of evaluable EES.

[6]Number of EES cell culture isolates derived from individual participants that were successfully tested via mouse NVT versus the total number of evaluable EES.

#### Description of EES exclusions

In the context of the different vaccine products in use during this clinical study, the intensive stool collection conducted, and the sensitive molecular testing performed, an opportunity to observe potential specimen contamination events or vaccine virus transmission between close-contact participants was possible. As reported previously (2), six participants in cohorts with IPV-only vaccination history were excluded from the safety and per-protocol populations due to the genomic detection (via PCR and/or NGS testing) of the alternate vaccine used within the respective cohort in at least one shed stool sample.

For five of the six excluded participants, only a single stool sample, aliquot, or testing derivative demonstrated the unanticipated alternate vaccine profile, often detected at very low levels using extremely sensitive techniques, suggesting inadvertent cross-contamination during stool handling or testing may have occurred. This included retesting of original primary samples, testing of backup secondary samples, retesting of derivative materials, and examination of longitudinal samples from the impacted participants to arrive at the conclusion of limited, inadvertent cross-contamination for five cases. Results from the use of type-specific and nOPV-specific poliovirus PCR assays were utilized to rule out any further or more extensive contamination events. Additionally, robust internal assay controls were in place and provided further reassurance that no extensive testing anomalies were observed.

For the remaining one of six excluded participants, a nOPV1 recipient, multiple longitudinal stool samples demonstrated the presence of mOPV1 or a mixture of both mOPV1 and nOPV1, suggesting sample contamination alone was unlikely. During the study team’s investigation, this study participant reported sustained close contact with another study participant who was determined to have received the alternate study vaccine (mOPV1). As such, a transmission event was deemed to be the most probable root cause. Interestingly, no nOPV1 was detected in samples collected from the mOPV1 participant.

These exclusions impacted the ability to evaluate eligible EES from a total of three study participants, including one eligible nOPV1 EES and two eligible mOPV3 EES, which were excluded from the genetic stability testing (Table S2). The other three excluded study participants did not have stool samples meeting EES eligibility criteria and thus had no impact on genetic stability analyses.

### Table S3: Summary of EES neurovirulence results per subject, mOPV1

| Blinded Participant ID | Study day | | Dose ($\log_{10}$ $CCID_{50}$/5µl) | | # Mice paralyzed | # Mice evaluable | % Paralyzed |
|---|---|---|---|---|---|---|---|
| | **Nominal** | **Actual** | **Target** | **Measured** | | | |
| s46 | 5 | 6 | 2 | 2 | 3 | 9 | 33.3 |
| | | | 3 | 2.9 | 9 | 10 | 90 |
| s22 | 5 | 7 | 2 | 2 | 3 | 10 | 30 |
| | | | 3 | 3.3 | 8 | 10 | 80 |
| s06 | 8 | 7 | 2 | 2.1 | 6 | 10 | 60 |
| | | | 3 | 2.9 | 10 | 10 | 100 |
| s27 | 8 | 7 | 2 | 1.9 | 4 | 10 | 40 |
| | | | 3* | 3 | 10 | 10 | 100 |
| s35 | 8 | 7 | 2 | 2.1 | 6 | 10 | 60 |
| | | | 3 | 3.1 | 7 | 8 | 87.5 |
| s48 | 8 | 7 | 2 | 2 | 2 | 10 | 20 |
| | | | 3 | 3 | 9 | 9 | 100 |
| s10 | 8 | 8 | 2 | 1.9 | 3 | 10 | 30 |
| | | | 3 | 2.7 | 7 | 10 | 70 |
| s15 | 8 | 8 | 2 | 2.1 | 2 | 10 | 20 |
| | | | 3 | 3.2 | 10 | 10 | 100 |
| s23 | 8 | 8 | 2 | 2.5 | 2 | 10 | 80 |
| | | | 3 | 3.4 | 9 | 10 | 90 |
| s03 | 10 | 9 | 2 | 2.1 | 0 | 9 | 0 |
| | | | 3 | 3 | 9 | 10 | 90 |
| s25 | 10 | 9 | 2 | 2.1 | 3 | 8 | 38 |
| | | | 3 | 3 | 7 | 10 | 70 |
| s37 | 10 | 9 | 2 | 2.3 | 4 | 8 | 50 |
| | | | 3 | 3.2 | 9 | 9 | 100 |
| s38 | 10 | 10 | 2 | 2.3 | 1 | 9 | 11.1 |
| | | | 3 | 3.1 | 8 | 10 | 80 |
| s45 | 10 | 10 | 2 | 2 | 6 | 9 | 66.7 |
| | | | 3* | 3 | 10 | 10 | 33.3 |
| s29 | 10 | 10 | 2 | 2 | 3 | 9 | 33.3 |
| | | | 3* | 3 | 8 | 8 | 100 |
| s31 | 10 | 10 | 2 | 1.9 | 2 | 10 | 20 |
| | | | 3 | 3 | 7 | 9 | 77.7 |
| s18 | 10 | 10 | 2 | 2.2 | 4 | 10 | 40 |
| | | | 3 | 3.2 | 4 | 8 | 50 |
| s17 | 22 | 21 | 2 | 2.1 | 4 | 9 | 44 |
| | | | 3 | 3 | 9 | 10 | 90 |

* Indicates data from a repeat run, due to original run not meeting acceptance criteria (>20% of mice were excluded from the original run). Repeat run met all acceptance criteria.

**Table S4: Summary of EES neurovirulence results per subject, nOPV1**

| Blinded Participant ID | Study day | | Dose ($\log_{10}$ $CCID_{50}$/5µl) | | # Mice paralyzed | # Mice evaluable | % Paralyzed |
|---|---|---|---|---|---|---|---|
| | **Nominal** | **Actual** | **Target** | **Measured** | | | |
| n74 | 5 | 5 | 2 | 2.1 | 0 | 10 | 0 |
| | | | 3 | 3.3 | 0 | 10 | 0 |
| n06 | 8 | 8 | 2 | 1.9 | 0 | 10 | 0 |
| | | | 3 | 3 | 0 | 10 | 0 |
| n41 | 8 | 8 | 2 | 1.9 | 0 | 10 | 0 |
| | | | 3 | 2.7 | 0 | 10 | 0 |
| n20 | 8 | 9 | 2 | 2.1 | 0 | 10 | 0 |
| | | | 3 | 3.1 | 0 | 10 | 0 |
| n25 | 8 | 10 | 2 | 2.3 | 0 | 10 | 0 |
| | | | 3 | 3.2 | 1 | 10 | 10 |
| n17 | 10 | 9 | 2 | 2.1 | 0 | 10 | 0 |
| | | | 3 | 3.1 | 0 | 10 | 0 |
| n05 | 10 | 10 | 2 | 2.3 | 0 | 10 | 0 |
| | | | 3 | 3.3 | 2 | 10 | 20 |
| n52 | 10 | 10 | 2 | 2.2 | 0 | 10 | 0 |
| | | | 3 | 3.2 | 0 | 9 | 0 |
| n28 | 15 | 15 | 2 | 1.8 | 0 | 10 | 0 |
| | | | 3 | 3 | 0 | 10 | 0 |

**Table S5: Paralysis rates of type 1 control viruses tested concurrently with EES, per mTgmNVT run**

| mTgmNVT run # | Sabin 1 “unreverted” negative control (SO+2/I) | Sabin 1 “reverted” positive control (S1/480A) |
|---|---|---|
| | **% paralysis** | **% paralysis** |
| 1 | 40 | 94 |
| 2 | 0 | 70 |
| 3 | 30 | 77 |
| 4 | 11 | 89 |
| 5 | 30 | 85 |
| 6 | 40 | 75 |

All runs met established validity parameters for type 1 controls (<45% for SO+2/I; >64% for S1/480A).

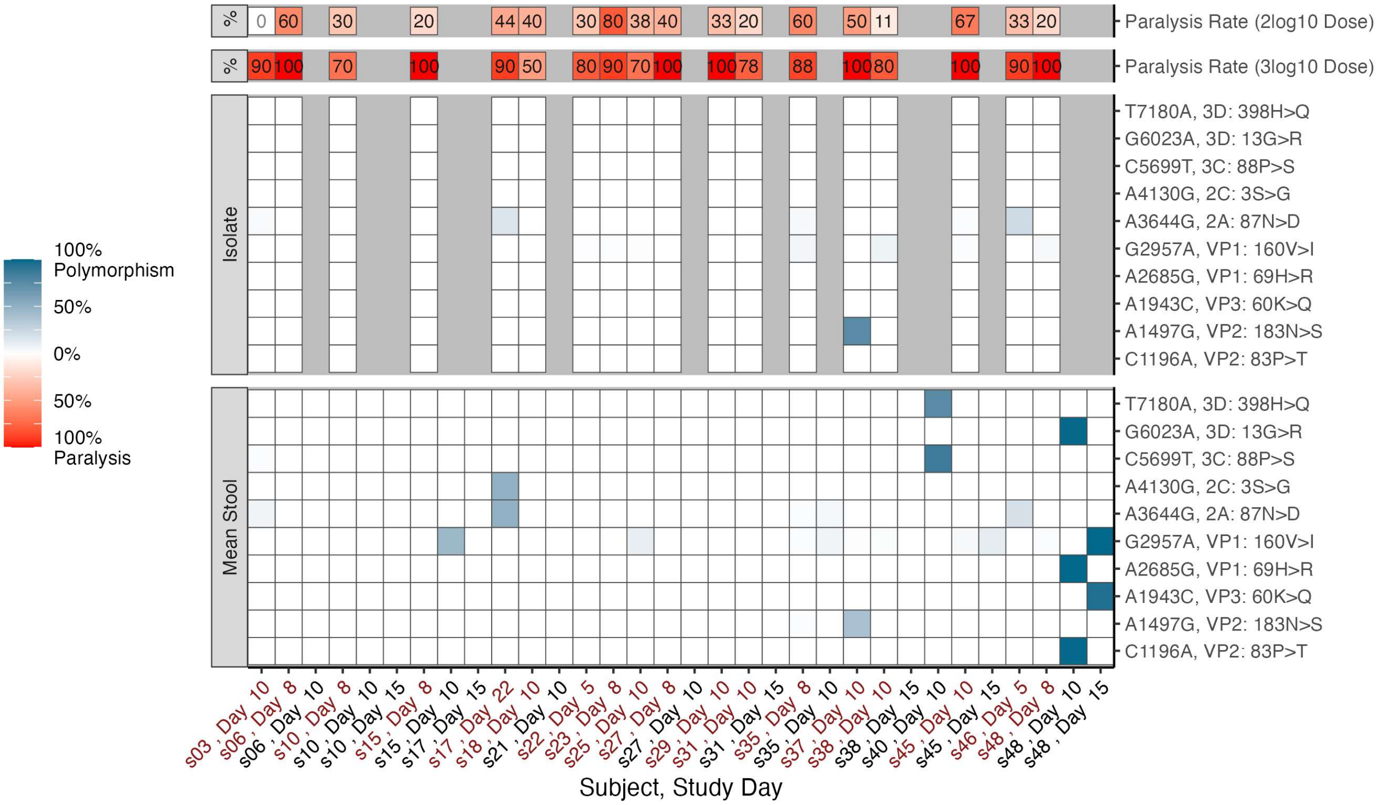


**Figure S8. Frequency of mOPV1 polymorphisms in other genome areas associated with amino acid changes at consensus or fixed levels, aligned with mTgmNVT results.** Polymorphism frequencies (blue color gradient) shown aligned with measured mouse paralysis results (red color gradient) for each EES and FTS evaluated from mOPV1 recipients. Blinded subject ID (‘sXX”) and stool sample collection day are noted on the x-axis, with EES samples indicated in red font and FTS indicated in black font. Variants with mean frequencies >50% in at least two replicates and that result in amino acid change are reported. Fixed mutations at >95% in any one or more replicates and that are associated with amino acid change are reported. Top panel of polymorphism data corresponds to NGS results from cell culture-amplified materials (from EES only), while the bottom panel corresponds to NGS results from stool (from EES and/or FTS). Amino acid associated with variant indicated on y-axis, if applicable. For each EES, the paralysis rate determined at each dose tested in the mTgmNVT assay is indicated above the corresponding NGS data. White cells = variant not detected. Grey cells = sample or result not available.

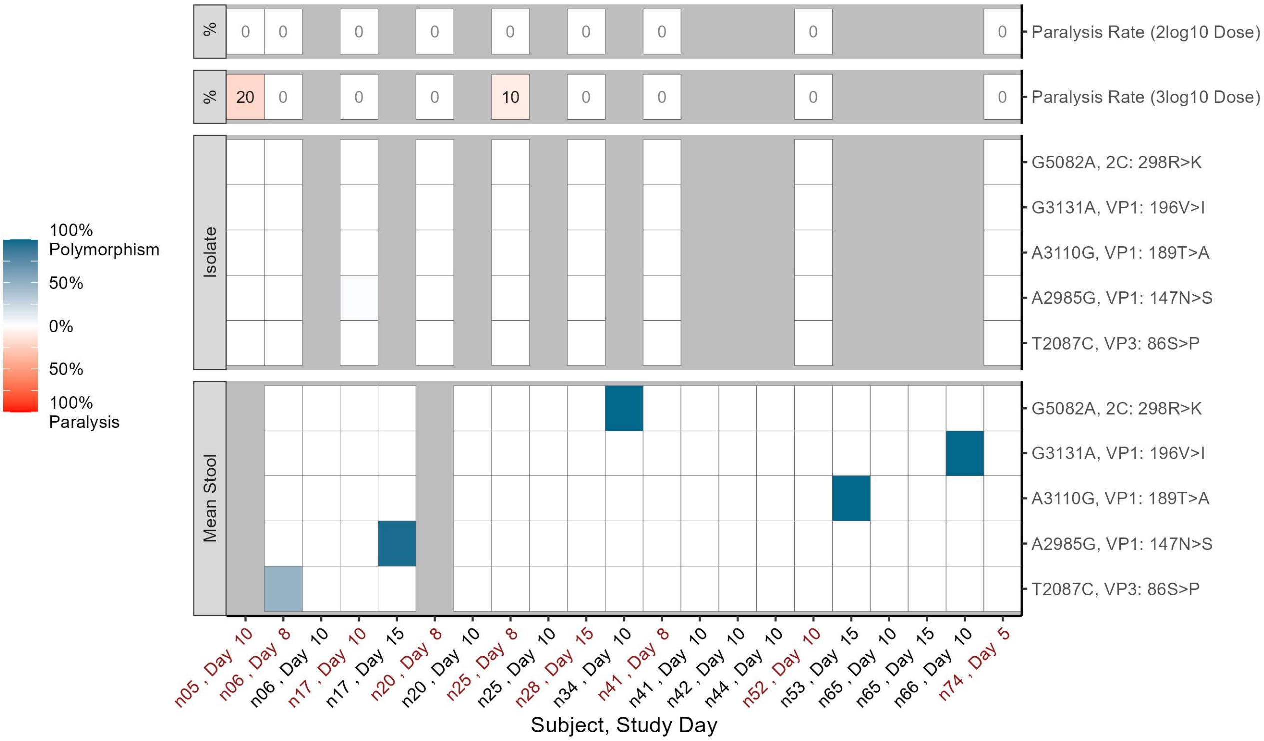


**Figure S9. Frequency of nOPV1 polymorphisms in other genome areas associated with amino acid changes at consensus or fixed levels, aligned with mTgmNVT results.** Polymorphism frequencies (blue color gradient) shown aligned with measured mouse paralysis results (red color gradient) for each EES and FTS evaluated from nOPV1 recipients. Blinded subject ID (‘nXX”) and stool sample collection day are noted on the x-axis, with EES samples indicated in red font and FTS indicated in black font. Variants with mean frequencies >50% in at least two replicates and that result in amino acid change are reported. Fixed mutations at >95% in any one or more replicates and that are associated with amino acid change are reported. Top panel of polymorphism data corresponds to NGS results from cell culture-amplified materials (from EES only), while the bottom panel corresponds to NGS results from stool (from EES and/or FTS). Amino acid associated with variant indicated on y-axis, if applicable. For each EES, the paralysis rate determined at each dose tested in the mTgmNVT assay is indicated above the corresponding NGS data. White cells = variant not detected. Grey cells = sample or result not available.

**Table S6: Summary of EES neurovirulence results per subject, mOPV3**

| Blinded Participant ID | Study day | | Dose ($\log_{10}$ $CCID_{50}$/5µl) | | # Mice paralyzed | # Mice evaluable | % Paralyzed |
| --- | --- | --- | --- | --- | --- | --- | --- |
| | **Nominal** | **Actual** | **Target** | **Measured** | | | |
| s03 | 8 | 7 | 2 | 1.7 | 2 | 10 | 20 |
| | | | 4 | 3.9 | 9 | 9 | 100 |
| s41 | 8 | 7 | 2 | 1.9 | 4 | 10 | 40 |
| | | | 4 | 4 | 10 | 10 | 100 |
| s40 | 8 | 8 | 2 | 2.2 | 2 | 9 | 22 |
| | | | 4 | 4.1 | 9 | 9 | 100 |
| s18 | 8 | 8 | 2 | 2.1 | 1 | 10 | 10 |
| | | | 4 | 4.2 | 10 | 10 | 100 |
| s07 | 10 | 9 | 2 | 1.5 | 3 | 10 | 30 |
| | | | 4 | 3.7 | 10 | 10 | 100 |
| s20 | 10 | 9 | 2 | 2 | 3 | 10 | 30 |
| | | | 4 | 4 | 10 | 10 | 100 |
| s17 | 10 | 10 | 2 | 2 | 1 | 10 | 10 |
| | | | 4 | 3.9 | 10 | 10 | 100 |
| s39 | 8 | 13 | 2 | 1.9 | 3 | 10 | 30 |
| | | | 4 | 4 | 10 | 10 | 100 |
| s04 | 15 | 14 | 2 | 2.2 | 0 | 10 | 0 |
| | | | 4 | 4.2 | 9 | 10 | 90 |
| s24 | 22 | 21 | 2 | 1.8 | 3 | 9 | 33 |
| | | | 4 | 3.9 | 10 | 10 | 100 |
| s08 | 22 | 22 | 2 | 2.2 | 3 | 8 | 38 |
| | | | 4 | 4.2 | 10 | 10 | 100 |

**Table S7: Summary of EES neurovirulence results per subject, nOPV3**

| Blinded Participant ID | Study day | | Dose ($\log_{10}$ $CCID_{50}$/5µl) | | # Mice paralyzed | # Mice evaluable | % Paralyzed |
|---|---|---|---|---|---|---|---|
| | **Nominal** | **Actual** | **Target** | **Measured** | | | |
| n52 | 3 | 3 | 2 | 2 | 0 | 10 | 0 |
| | | | 4 | 4 | 0 | 10 | 0 |
| n57 | 3 | 3 | 2^ | 1.6 | 0 | 10 | 0 |
| | | | 4^ | 3.6 | 0 | 9 | 0 |
| n01 | 5 | 4 | 2 | 2 | 0 | 10 | 0 |
| | | | 4 | 4.2 | 0 | 10 | 0 |
| n06 | 6 | 7 | 2^ | 1.8 | 0 | 10 | 0 |
| | | | 4^ | 3.6 | 0 | 10 | 0 |
| n54 | 8 | 7 | 2 | 1.9 | 0 | 10 | 0 |
| | | | 4 | 4 | 0 | 10 | 0 |
| n03 | 10 | 9 | 2 | 1.6 | 0 | 10 | 0 |
| | | | 4 | 3.9 | 0 | 9 | 0 |
| n09 | 10 | 9 | 2* | 2.1 | 0 | 10 | 0 |
| | | | 4 | 3.9 | 0 | 10 | 0 |
| n56 | 10 | 9 | 2 | 2.2 | 0 | 10 | 0 |
| | | | 4 | 3.9 | 0 | 10 | 0 |
| n05 | 10 | 10 | 2^ | 1.8 | 0 | 10 | 0 |
| | | | 4^ | 3.9 | 0 | 10 | 0 |
| n15 | 10 | 10 | 2 | 1.7 | 0 | 10 | 0 |
| | | | 4 | 3.7 | 0 | 10 | 0 |
| n31 | 10 | 10 | 2^ | 1.8 | 0 | 10 | 0 |
| | | | 4^ | 4 | 0 | 10 | 0 |
| n55 | 10 | 10 | 2 | 2.1 | 0 | 9 | 0 |
| | | | 4 | 3.9 | 0 | 10 | 0 |
| n32 | 10 | 12 | 2^ | 2.2 | 0 | 9 | 0 |
| | | | 4^ | 4 | 1 | 10 | 10 |
| n28 | 15 | 15 | 2 | 1.8 | 0 | 10 | 0 |
| | | | 4 | 3.8 | 0 | 10 | 0 |
| n27 | 29 | 29 | 2 | 1.8 | 0 | 10 | 0 |
| | | | 4 | 3.7 | 0 | 10 | 0 |

* Indicates data from a repeat run for an individual EES, due to original run not meeting acceptance criteria (>20% of mice were excluded from the original run of the EES). Repeat run met all acceptance criteria.

^ Indicates data from a repeat run for a full assay run, due to original run not meeting acceptance criteria (type 3 positive control demonstrated ≤76% paralysis, so all EES included in that run were repeated). Repeat run met all acceptance criteria.

**Table S8: Paralysis rates of type 3 control viruses tested concurrently with EES, per each mTgmNVT run**

| mTgmNVT run # | Sabin 3 “unreverted” negative control (SOJ seed p1) | Sabin 3 “reverted” positive control (S3/537A) |
|---|---|---|
| | **% paralysis** | **% paralysis** |
| 1 | 0 | 100 |
| 2 | 0 | 85 |
| 3 | 0 | 75 |
| 4 | 0 | 100 |
| 5 | 0 | 100 |
| 6 | 10 | 95 |

All runs except run #3 met established validity parameters for type 3 controls (<34% for SOJ seed; >76% for S3/537A). Test results from run #3 were invalid. Testing was repeated in run #6, during which established validity parameters were met.

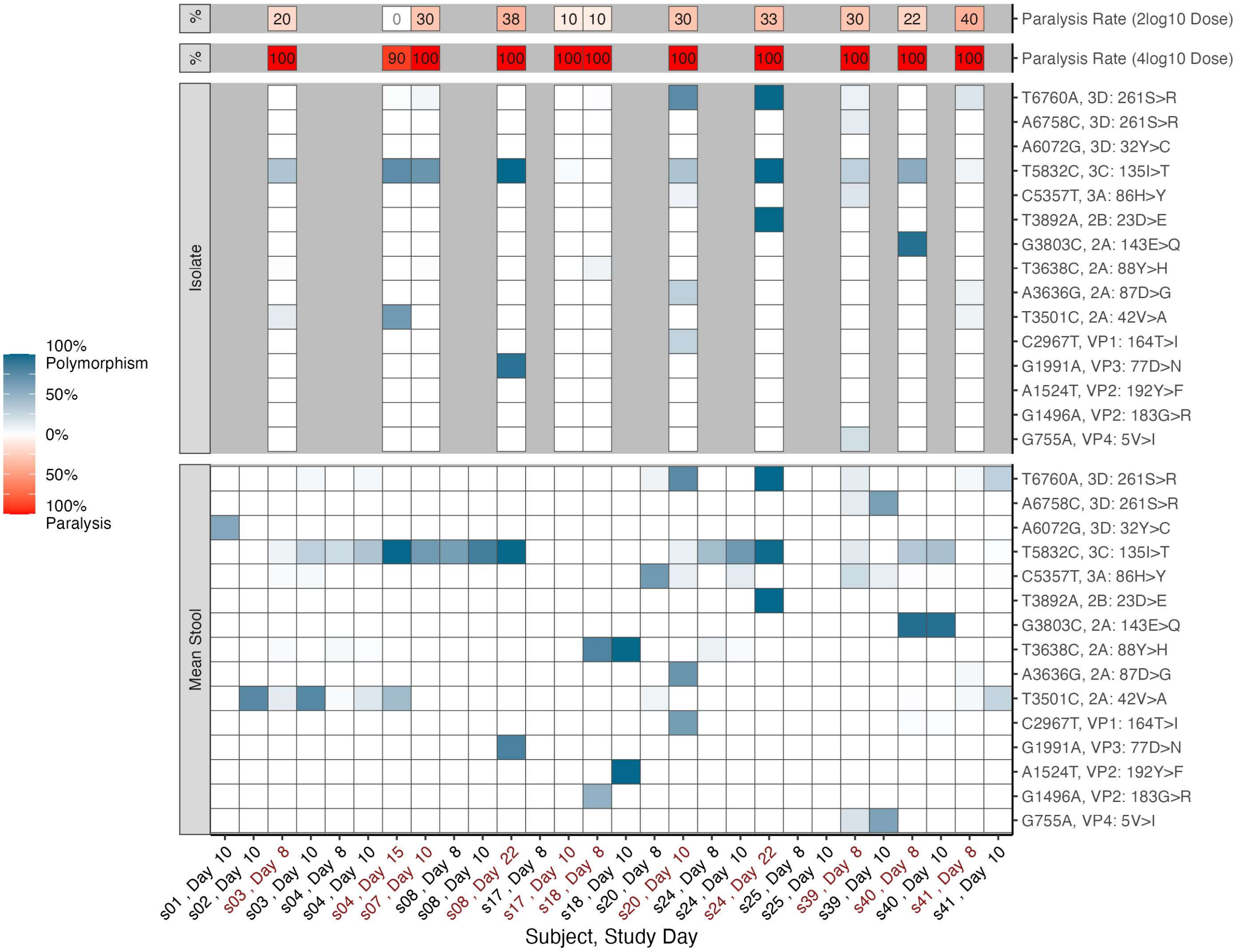


**Figure S10. Frequency of mOPV3 polymorphisms in other genome areas associated with amino acid changes at consensus or fixed levels, aligned with mTgmNVT results.** Polymorphism frequencies (blue color gradient) shown aligned with measured mouse paralysis results (red color gradient) for each EES and FTS evaluated from mOPV3 recipients. Blinded subject ID (‘sXX”) and stool sample collection day are noted on the x-axis, with EES samples indicated in red font and FTS indicated in black font. Variants with mean frequencies >50% in at least two replicates and that result in amino acid change are reported. Fixed mutations at >95% in any one or more replicates and that are associated with amino acid change are reported. Top panel of polymorphism data corresponds to NGS results from cell culture-amplified materials (from EES only), while the bottom panel corresponds to NGS results from stool (from EES and/or FTS). Amino acid associated with variant indicated on y-axis, if applicable. For each EES, the paralysis rate determined at each dose tested in the mTgmNVT assay is indicated above the corresponding NGS data. White cells = variant not detected. Grey cells = sample or result not available.

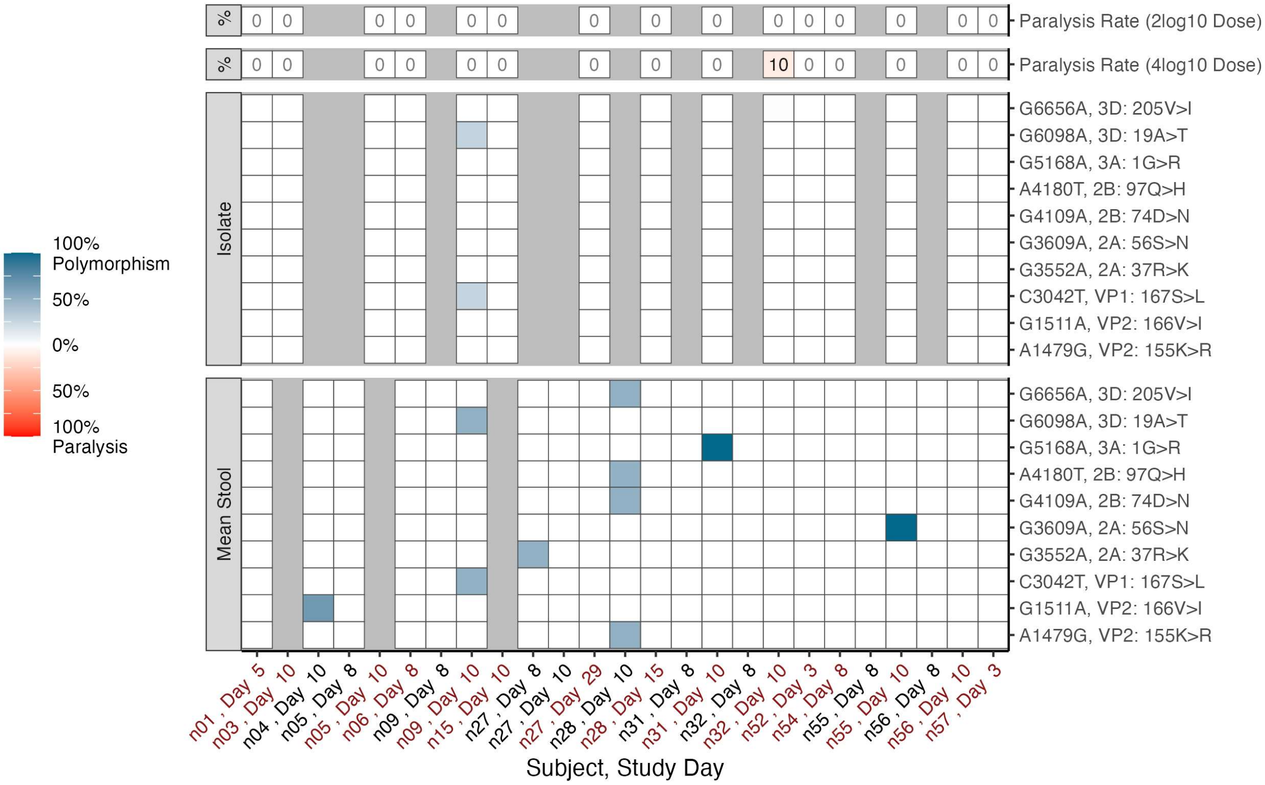


**Figure S11. Frequency of nOPV3 polymorphisms in other genome areas associated with amino acid changes at consensus or fixed levels, aligned with mTgmNVT results.** Polymorphism frequencies (blue color gradient) shown aligned with measured mouse paralysis results (red color gradient) for each EES and FTS evaluated from nOPV3 recipients. Blinded subject ID (‘nXX”) and stool sample collection day are noted on the x-axis, with EES samples indicated in red font and FTS indicated in black font. Variants with mean frequencies >50% in at least two replicates and that result in amino acid change are reported. Fixed mutations at >95% in any one or more replicates and that are associated with amino acid change are reported. Top panel of polymorphism data corresponds to NGS results from cell culture-amplified materials (from EES only), while the bottom panel corresponds to NGS results from stool (from EES and/or FTS). Amino acid associated with variant indicated on y-axis, if applicable. For each EES, the paralysis rate determined at each dose tested in the mTgmNVT assay is indicated above the corresponding NGS data. White cells = variant not detected. Grey cells = sample or result not available.

**Table S9. Key polymorphisms in nOPV1 EES with paralysis observed during mTgmNVT.**

| Blinded Participant ID | EES Day | % Paralysis (mTgmNVT) | | % SNP in EES Cell Culture Isolate | | | | | |
|---|---|---|---|---|---|---|---|---|---|
| | | 2 $log_{10}$ $CCID_{50}$ Dose | 3 $log_{10}$ $CCID_{50}$ Dose | Cre5 | | Domain IV | VP3 | VP1 | |
| | | | | T123C | G179A | T459C | C2007A, 59A>E | A2813C, 90I>L | A2861G, 106T>A |
| n05 | 10 | 0 | 20 | 96.8 | - | - | 9.6 | - | - |
| n25 | 8 | 0 | 10 | 14.5 | 37 | 8.1 | 4.1 | 1.8 | 4.3 |

**Table S10. Key polymorphisms in nOPV3 EES with paralysis observed during mTgmNVT.**

| Blinded Participant ID | EES Day | % Paralysis (mTgmNVT) | | % SNP in EES Cell Culture Isolate | | | | | |
|---|---|---|---|---|---|---|---|---|---|
| | | 2 $log_{10}$ $CCID_{50}$ Dose | 4 $log_{10}$ $CCID_{50}$ Dose | Cre5 | | Domain IV | Domain V | VP3 | VP1 |
| | | | | T123C | G179A | T459C | A566G | T2100C, 91F>S | G2702A, 54A>T |
| n32 | 10 | 0 | 10 | 93 | 4.8 | 30 | 3.3 | 1.1 | 8.5 |

### Table S11: mOPV1, polymorphisms in known attenuation sites and other positions of interest

| | | | | | | % SNP Frequency | | | | | | | | | | |
|---|---|---|---|---|---|---|---|---|---|---|---|---|---|---|---|---|
| | | | % Paralysis (mTgmNVT) | | | Dom V | | VP3 | | | | VP1 | | | | 3D-pol |
| Participant ID | Sample Type | Day | 2 $log_{10}$ $CCID_{50}$ Dose | 3 $log_{10}$ $CCID_{50}$ Dose | Available Samples | G480A | T525C | G1940A, 59A>T | C1941A, 59A>E | A2438T, 225M>L | A2438C, 225M>L | A2747T, 90I>L | A2749G, 90I>M | A2795G, 106T>A | A2795T, 106T>S | C6203T, 73H>Y |
| s03 | EES | 10 | 0 | 90 | ST1,ST2,ISOL | 8.1,7.2,6.3 | 59.3,46,28.7 | 0,0,0 | 3.8,0,0 | 0,0,0 | 0,0,0 | 0,0,0 | 99.8,93.7,70.4 | 0,0,0 | 0,0,0 | 0,0,0 |
| s06 | EES | 8 | 60 | 100 | ST1,ST2,ISOL | 0,0,2.2 | 0,0,0 | 0,0,0 | 0,0,0 | 0,0,0 | 0,0,0 | 0,0,0 | 0,0,0 | 0,0,0 | 0,0,0 | 0,0,0 |
| s06 | FTS | 10 | | | ST1,ST2 | 0,0 | 0,0 | 0,0 | 0,0 | 0,0 | 0,0 | 0,0 | 0,0 | 0,0 | 0,0 | 0,0 |
| s10 | EES | 8 | 30 | 70 | ST1,ST2,ISOL | 0,0,0 | 0,0,0 | 0,0,0 | 0,0,0 | 0,0,0 | 0,0,0 | 0,0,0 | 0,0,0 | 0,0,0 | 0,0,0 | 0,0,1.6 |
| s10 | FTS | 10 | | | ST1,ST2 | 0,0 | 0,0 | 0,0 | 0,0 | 0,0 | 0,0 | 0,0 | 0,0 | 0,0 | 0,0 | 7.5,0 |
| s10 | FTS | 15 | | | ST2 | 0 | 0 | 0 | 0 | 0 | 0 | 0 | 0 | 0 | 0 | 0 |
| s15 | EES | 8 | 20 | 100 | ST1,ST2,ISOL | 6.9,28.8,3.5 | 0,0,0 | 0,0,0 | 0,0,0 | 0,0,0 | 0,0,0 | 0,0,0 | 0,0,0 | 0,0,0 | 0,0,0 | 0,0,0 |
| s15 | FTS | 10 | | | ST1,ST2 | 0,8.6 | 7.7,0 | 0,0 | 0,0 | 0,0 | 0,0 | 0,0 | 6.9,17.3 | 0,2.6 | 0,0 | 0,0 |
| s17 | FTS | 15 | | | ST1,ST2 | 0,0 | 1.4,1.3 | 0,0 | 4.6,4 | 0,0 | 0,0 | 17.2,23.3 | 20.9,16.1 | 15.4,13.1 | 0,0 | 0,0 |
| s17 | EES | 22 | 44 | 90 | ST1,ST2,ISOL | 0,0,8.7 | 0,99.7,59.2 | 0,0,2.4 | 0,0,0 | 0,0,0 | 0,0,0 | 99.8,99.7,7.1 | 0,0,77.1 | 0,0,14.5 | 0,0,0 | 0,0,0 |
| s18 | EES | 10 | 40 | 50 | ST1,ST2,ISOL | 9.4,8.2,15 | 4.4,10,3.1 | 0,1.4,0 | 4.2,4,0 | 0,0,0 | 0,0,0 | 8.3,6.1,1.2 | 0,3.5,3.3 | 0,0,0 | 67.9,71.2,65.3 | 0,0,0 |
| s21 | FTS | 10 | | | ST1,ST2 | 0,0 | 0,0 | 0,0 | 0,0 | 0,0 | 0,0 | 0,0 | 99.6,64.2 | 0,0 | 0,0 | 0,0 |
| s22 | EES | 5 | 30 | 80 | ST1,ST2,ISOL | 0,0,0 | 3.4,0,4.1 | 0,0,0 | 0,0,0 | 0,0,0 | 0,0,0 | 0,0,0 | 0,0,0 | 0,0,0 | 0,0,0 | 0,0,0 |
| s23 | EES | 8 | 80 | 90 | ST1,ST2,ISOL | 0,0,5.5 | 0,0,1.3 | 0,0,0 | 2.8,4.2,0 | 0,0,0 | 0,0,0 | 0,0,0 | 3.1,0,1.2 | 4.6,0,0 | 10.9,18.5,12.2 | 0,0,0 |
| s25 | EES | 10 | 38 | 70 | ST1,ST2,ISOL | 47,46.2,55.9 | 6.1,0,3.5 | 0,0,0 | 0,0,0 | 0,0,0 | 0,0,0 | 0,0,0 | 0,0,0 | 0,6.8,13.8 | 0,0,0 | 0,0,0 |
| s27 | EES | 8 | 40 | 100 | ST1,ST2,ISOL | 14.2,15.3,15.8 | 8.5,8.6,14.6 | 0,0,0 | 0,0,3.5 | 0,0,0 | 1.6,0,1.5 | 42.1,50.1,44.4 | 0,0,0 | 1,0,4.6 | 0,0,0 | 0,0,0 |
| s27 | FTS | 10 | | | ST1,ST2 | 23.2,21.8 | 8.9,10.6 | 0,0 | 4,3.1 | 0,0 | 0,0 | 68.2,73.2 | 7.6,4.3 | 0,0 | 0,0 | 0,0 |
| s29 | EES | 10 | 33.3 | 100 | ST1,ST2,ISOL | 0,0,0 | 73.7,55,71.3 | 7.4,0,0 | 0,6.8,8.6 | 0,0,0 | 0,0,0 | 0,0,0 | 35.6,31,34.6 | 7.7,1.4,12.4 | 0,1.1,0 | 0,0,0 |
| s31 | EES | 10 | 20 | 77.7 | ST1,ST2,ISOL | 0,0,6.1 | 6.1,1.4,1.3 | 0,0,0 | 3.8,2,0 | 0,0,0 | 0,0,0 | 0,0,0 | 0,0,0 | 0,0,0 | 0,0,0 | 0,0,0 |
| s31 | FTS | 15 | | | ST1,ST2 | 0,0 | 0,0 | 0,0 | 0,0 | 0,0 | 0,0 | 0,0 | 0,0 | 0,0 | 0,0 | 0,0 |
| s35 | EES | 8 | 60 | 87.5 | ST1,ST2,ISOL | 5.3,17,9.6 | 79.2,75.3,80.3 | 0,0,0 | 0,0,0 | 0,0,0 | 0,0,0 | 0,0,0 | 0,0,0 | 0,0,0 | 0,0,0 | 0,0,0 |
| s35 | FTS | 10 | | | ST1,ST2 | 10.5,21.8 | 80.4,73.3 | 0,0 | 0,0 | 0,0 | 0,0 | 0,1.2 | 6.3,2 | 0,1.6 | 0,0 | 0,0 |
| s37 | EES | 10 | 50 | 100 | ST1,ST2,ISOL | 85.7,79.1,91.4 | 1.7,2.5,1.5 | 0,0,0 | 0,2.5,0 | 0,0,0 | 0,0,0 | 0,0,0 | 1.1,0,0 | 49.5,39.2,18.2 | 0,5.1,0 | 0,0,1.3 |
| s38 | EES | 10 | 11.1 | 80 | ST1,ST2,ISOL | 3.3,2.2,3.1 | 2.9,7.7,11.1 | 0,0,0 | 3.8,2.9,0 | 0,0,0 | 0,0,0 | 0,0,0 | 0,0,0 | 0,0,0 | 0,0,0 | 0,0,0 |
| s38 | FTS | 15 | | | ST2 | 0 | 0 | 0 | 13.3 | 0 | 0 | 0 | 0 | 0 | 0 | 0 |
| s40 | FTS | 10 | | | ST1,ST2 | 12.1,12 | 40,37.3 | 0,0 | 0,4.2 | 0,0 | 0,0 | 0,0 | 99.8,99.8 | 0,0 | 0,0 | 0,0 |

| | | | % Paralysis (mTgmNVT) | | | % SNP Frequency | | | | | | | | | | |
|---|---|---|---|---|---|---|---|---|---|---|---|---|---|---|---|---|
| | | | | | | Dom V | | VP3 | | | | VP1 | | | | 3D-pol |
| Participant ID | Sample Type | Day | 2 $log_{10}$ $CCID_{50}$ Dose | 3 $log_{10}$ $CCID_{50}$ Dose | Available Samples | G480A | T525C | G1940A, 59A>T | C1941A, 59A>E | A2438T, 225M>L | A2438C, 225M>L | A2747T, 90I>L | A2749G, 90I>M | A2795G, 106T>A | A2795T, 106T>S | C6203T, 73H>Y |
| s45 | EES | 10 | 66.7 | 100 | ST1,ST2,ISOL | 24.5,13.6,17.2 | 0,0,0 | 0,0,0 | 2,5.8,0 | 0,1.4,2.6 | 0,0,0 | 3.3,2.1,4.2 | 77.8,69.3,72.2 | 0,0,0 | 0,0,0 | 0,0,0 |
| s45 | FTS | 15 | | | ST1,ST2 | 75,37 | 0,0 | 0,0 | 0,8.2 | 0,0 | 0,0 | 8.3,21.5 | 56.3,61.4 | 0,0 | 0,0 | 0,0 |
| s46 | EES | 5 | 33.3 | 90 | ST1,ST2,ISOL | 6.2,3.4,1.3 | 2.5,3.9,1.9 | 0,0,0 | 0,0,0 | 0,0,0 | 0,0,0 | 0,0,0 | 0,0,2.9 | 0,0,0 | 0,0,0 | 0,0,0 |
| s48 | EES | 8 | 20 | 100 | ST1,ST2,ISOL | 0,0,0 | 9.6,0,1.9 | 0,0,0 | 0,5.2,0 | 0,0,0 | 0,0,0 | 0,0,0 | 0,0,0 | 0,0,0 | 0,0,0 | 0,0,0 |
| s48 | FTS | 10 | | | ST1 | 0 | 0 | 0 | 0 | 0 | 0 | 0 | 0 | 0 | 0 | 0 |
| s48 | FTS | 15 | | | ST1,ST2 | 0,0 | 99.9,99.7 | 0,0 | 0,0 | 0,0 | 0,0 | 0,0 | 0,0 | 0,0 | 0,0 | 0,0 |

### Table S12: mOPV1, other polymorphisms associated with amino acid changes at consensus or fixed levels

| | | | % Paralysis (mTgmNVT) | | | % SNP Frequency | | | | | | | | | |
|---|---|---|---|---|---|---|---|---|---|---|---|---|---|---|---|
| | | | | | | VP2 | | VP3 | VP1 | | 2A | 2C | 3C-prot | 3D-pol | |
| **Participant ID** | **Sample Type** | **Day** | **2 $log_{10}$ $CCID_{50}$ Dose** | **3 $log_{10}$ $CCID_{50}$ Dose** | **Available Samples** | **C1196A, 83P>T** | **A1497G, 183N>S** | **A1943C, 60K>Q** | **A2685G, 69H>R** | **G2957A, 160V>I** | **A3644G, 87N>D** | **A4130G, 3S>G** | **C5699T, 88P>S** | **G6023A, 13G>R** | **T7180A, 398H>Q** |
| s03 | EES | 10 | 0 | 90 | ST1,ST2,ISOL | 0,0,0 | 0,0,0 | 0,0,0 | 0,0,0 | 0,0,0 | 14.1,0,3.2 | 0,0,0 | 0,4.4,0 | 0,0,0 | 0,0,0 |
| s06 | EES | 8 | 60 | 100 | ST1,ST2,ISOL | 0,0,0 | 0,0,0 | 0,0,0 | 0,0,0 | 0,0,0 | 0,0,0 | 0,0,0 | 0,0,0 | 0,0,0 | 0,0,0 |
| s06 | FTS | 10 | | | ST1,ST2 | 0,0 | 0,0 | 0,0 | 0,0 | 0,0 | 0,0 | 0,0 | 0,0 | 0,0 | 0,0 |
| s10 | EES | 8 | 30 | 70 | ST1,ST2,ISOL | 0,0,0 | 0,0,0 | 0,0,0 | 0,0,0 | 0,0,0 | 0,0,0 | 0,0,0 | 0,0,0 | 0,0,0 | 0,0,0 |
| s10 | FTS | 10 | | | ST1,ST2 | 0,0 | 0,0 | 0,0 | 0,0 | 0,0 | 0,0 | 0,0 | 0,0 | 0,0 | 0,0 |
| s10 | FTS | 15 | | | ST2 | 0 | 0 | 0 | 0 | 0 | 0 | 0 | 0 | 0 | 0 |
| s15 | EES | 8 | 20 | 100 | ST1,ST2,ISOL | 0,0,0 | 0,0,0 | 0,0,0 | 0,0,0 | 0,0,0 | 0,0,0 | 0,0,0 | 0,0,0 | 0,0,0 | 0,0,0 |
| s15 | FTS | 10 | | | ST1,ST2 | 0,0 | 0,0 | 0,0 | 0,0 | 47.6,41.3 | 0,0 | 0,0 | 0,0 | 0,0 | 0,0 |
| s17 | FTS | 15 | | | ST1,ST2 | 0,0 | 0,0 | 0,0 | 0,0 | 0,0 | 0,1.2 | 0,0 | 0,0 | 0,0 | 0,0 |
| s17 | EES | 22 | 44 | 90 | ST1,ST2,ISOL | 0,0,0 | 0,0,0 | 0,0,0 | 0,0,0 | 0,0,0 | 99.7,0,16 | 99.9,0,0 | 0,0,0 | 0,0,0 | 0,0,0 |
| s18 | EES | 10 | 40 | 50 | ST1,ST2,ISOL | 0,0,0 | 0,0,0 | 0,0,0 | 0,0,0 | 0,0,0 | 0,0,0 | 0,0,0 | 0,0,0 | 0,0,0 | 0,0,0 |
| s21 | FTS | 10 | | | ST1,ST2 | 0,0 | 0,0 | 0,0 | 0,0 | 0,0 | 0,0 | 0,0 | 0,0 | 0,0 | 0,0 |
| s22 | EES | 5 | 30 | 80 | ST1,ST2,ISOL | 0,0,0 | 0,0,0 | 0,0,0 | 0,0,0 | 1.6,0,1 | 0,0,0 | 0,0,0 | 0,0,0 | 0,0,0 | 0,0,0 |
| s23 | EES | 8 | 80 | 90 | ST1,ST2,ISOL | 0,0,0 | 0,0,0 | 0,0,0 | 0,0,0 | 0,0,1.2 | 0,0,0 | 0,0,0 | 0,0,0 | 0,0,0 | 0,0,0 |
| s25 | EES | 10 | 38 | 70 | ST1,ST2,ISOL | 0,0,0 | 0,0,0 | 0,0,0 | 0,0,0 | 15.2,5.6,1.2 | 0,0,0 | 0,1.4,0 | 0,0,0 | 0,1.1,0 | 0,0,0 |
| s27 | EES | 8 | 40 | 100 | ST1,ST2,ISOL | 0,0,0 | 0,0,0 | 0,0,0 | 0,0,0 | 0,0,0 | 0,0,0 | 0,0,0 | 0,0,0 | 0,0,0 | 0,0,0 |
| s27 | FTS | 10 | | | ST1,ST2 | 0,0 | 0,0 | 0,0 | 0,0 | 0,0 | 1,0 | 0,0 | 0,0 | 0,0 | 0,0 |
| s29 | EES | 10 | 33.3 | 100 | ST1,ST2,ISOL | 0,0,0 | 0,1,0 | 0,0,0 | 0,0,0 | 0,0,0 | 0,0,0 | 0,0,0 | 0,1.1,0 | 0,0,0 | 0,0,0 |
| s31 | EES | 10 | 20 | 77.7 | ST1,ST2,ISOL | 0,0,0 | 0,0,0 | 0,0,0 | 0,0,0 | 0,0,0 | 0,0,0 | 0,0,0 | 0,0,0 | 0,0,0 | 0,0,0 |
| s31 | FTS | 15 | | | ST1,ST2 | 0,0 | 0,0 | 0,0 | 0,0 | 0,0 | 0,0 | 0,0 | 0,0 | 0,0 | 0,0 |
| s35 | EES | 8 | 60 | 87.5 | ST1,ST2,ISOL | 0,0,0 | 0,5.1,0 | 0,0,0 | 0,0,0 | 1.4,2.1,5.3 | 3.8,0,3.6 | 0,0,0 | 0,0,0 | 0,0,0 | 0,0,0 |
| s35 | FTS | 10 | | | ST1,ST2 | 0,0 | 0,0 | 0,0 | 0,0 | 7,5.2 | 8.3,2.2 | 0,0 | 0,0 | 0,0 | 0,0 |
| s37 | EES | 10 | 50 | 100 | ST1,ST2,ISOL | 0,0,0 | 37.9,41.1,74.8 | 0,0,0 | 0,0,0 | 1.7,1.2,0 | 0,1.4,0 | 0,0,0 | 0,0,0 | 0,0,0 | 0,0,0 |
| s38 | EES | 10 | 11.1 | 80 | ST1,ST2,ISOL | 0,0,0 | 0,0,0 | 0,0,0 | 0,0,0 | 1.4,2.9,7.5 | 0,0,0 | 0,0,0 | 0,1.8,0 | 0,0,0 | 0,0,0 |
| s38 | FTS | 15 | | | ST2 | 0 | 0 | 0 | 0 | 0 | 0 | 0 | 0 | 0 | 0 |
| s40 | FTS | 10 | | | ST1,ST2 | 0,0 | 0,0 | 0,0 | 0,0 | 0,0 | 0,0 | 0,0 | 85.7,85.4 | 0,0 | 75.5,74.2 |

| Participant ID | Sample Type | Day | % Paralysis (mTgmNVT) | | Available Samples | % SNP Frequency | | | | | | | | | |
|---|---|---|---|---|---|---|---|---|---|---|---|---|---|---|---|
| | | | | | | VP2 | | VP3 | VP1 | | 2A | 2C | 3C-prot | 3D-pol | |
| | | | 2 $log_{10}$ $CCID_{50}$ Dose | 3 $log_{10}$ $CCID_{50}$ Dose | | C1196A, 83P>T | A1497G, 183N>S | A1943C, 60K>Q | A2685G, 69H>R | G2957A, 160V>I | A3644G, 87N>D | A4130G, 3S>G | C5699T, 88P>S | G6023A, 13G>R | T7180A, 398H>Q |
| s45 | EES | 10 | 66.7 | 100 | ST1,ST2,ISOL | 0,0,0 | 0,0,0 | 0,1.2,0 | 0,0,0 | 5.4,2.3,1.9 | 0,0,1.9 | 0,0,0 | 0,0,0 | 0,0,0 | 0,0,0 |
| s45 | FTS | 15 | | | ST1,ST2 | 0,0 | 0,0 | 0,0 | 0,0 | 19,3.9 | 0,0 | 0,0 | 0,0 | 0,0 | 0,0 |
| s46 | EES | 5 | 33.3 | 90 | ST1,ST2,ISOL | 0,0,0 | 0,0,0 | 0,0,0 | 0,0,0 | 0,0,0 | 15.8,21.3,22.3 | 0,0,0 | 0,0,0 | 0,0,0 | 0,0,0 |
| s48 | EES | 8 | 20 | 100 | ST1,ST2,ISOL | 0,0,0 | 0,0,0 | 0,0,0 | 0,0,0 | 0,4.9,4.1 | 0,0,0 | 0,0,0 | 0,0,0 | 0,0,0 | 0,0,0 |
| s48 | FTS | 10 | | | ST1 | 99.5 | 0 | 0 | 99.8 | 0 | 0 | 0 | 0 | 99.4 | 0 |
| s48 | FTS | 15 | | | ST1,ST2 | 0,0 | 0,0 | 98,91.8 | 0,0 | 99.8,99.9 | 0,0 | 0,0 | 0,0 | 0,0 | 0,0 |

### Table S13: nOPV1, polymorphisms of interest in the 5’ UTR

| | | | % Paralysis (mTgmNVT) | | | % SNP Frequency | | | | | | | | | | |
|---|---|---|---|---|---|---|---|---|---|---|---|---|---|---|---|---|
| | | | | | | cre5 | | | Dom II | | Dom IV | Dom V | | | | |
| **Participant ID** | **Sample Type** | **Day** | **2 $log_{10}$ $CCID_{50}$ Dose** | **3 $log_{10}$ $CCID_{50}$ Dose** | **Available Samples** | **C121T** | **T123C** | **G179A** | **G196del** | **G196A** | **T459C** | **T529C** | **A544G** | **C568T** | **C578T** | **A595G** |
| n05 | EES | 10 | 0 | 20 | ISOL | 0 | 96.8 | 0 | 13.8 | 0 | 0 | 0 | 0 | 0 | 0 | 0 |
| n06 | EES | 8 | 0 | 0 | ST1,ST2,ISOL | 0,0,0 | 0,0,1.5 | 96.5,0,2.7 | 0,0,0 | 0,0,0 | 0,0,6.3 | 0,0,0 | 0,0,0 | 0,0,0 | 0,0,0 | 0,0,0 |
| n06 | FTS | 10 | | | ST2 | 0 | 0 | 0 | 98.2 | 0 | 0 | 0 | 0 | 0 | 0 | 0 |
| n17 | EES | 10 | 0 | 0 | ST1,ST2,ISOL | 0,0,0 | 0,0,0 | 0,0,0 | 0,0,0 | 0,0,0 | 0,0,0 | 0,0,0 | 5.6,0,0 | 0,0,0 | 0,0,0 | 0,0,0 |
| n17 | FTS | 15 | | | ST1,ST2 | 0,0 | 0,0 | 96.8,80.8 | 0,0 | 3.2,3.8 | 0,0 | 0,0 | 0,0 | 0,0 | 0,0 | 0,0 |
| n20 | EES | 8 | 0 | 0 | ISOL | 0 | 0 | 0 | 0 | 0 | 1.4 | 0 | 0 | 0 | 0 | 0 |
| n20 | FTS | 10 | | | ST1,ST2 | 0,0 | 0,0 | 0,0 | 0,0 | 0,0 | 0,0 | 0,0 | 0,0 | 0,0 | 0,0 | 0,0 |
| n25 | EES | 8 | 0 | 10 | ST1,ISOL | 0,0 | 0,14.5 | 46.2,37 | 0,0 | 0,0 | 0,8.1 | 0,0 | 0,0 | 0,0 | 0,0 | 0,0 |
| n25 | FTS | 10 | | | ST1,ST2 | 0,0 | 0,33.2 | 56.5,51.6 | 0,0 | 0,0 | 55.2,15 | 55.2,0 | 0,0 | 0,0 | 0,0 | 0,0 |
| n28 | EES | 15 | 0 | 0 | ST1,ISOL | 0,0 | 0,0 | 0,0 | 0,0 | 0,0 | 0,0 | 0,0 | 0,0 | 0,0 | 0,0 | 0,0 |
| n34 | FTS | 10 | | | ST1 | 0 | 0 | 0 | 0 | 0 | 0 | 0 | 0 | 0 | 0 | 0 |
| n41 | EES | 8 | 0 | 0 | ST1,ST2,ISOL | 0,14.1,0 | 0,0,0 | 0,0,0 | 0,0,0 | 0,0,0 | 0,0,0 | 0,0,0 | 0,0,0 | 0,0,0 | 0,0,0 | 0,0,0 |
| n41 | FTS | 10 | | | ST1,ST2 | 0,0 | 27.2,0 | 0,0 | 1.3,0 | 0,0 | 0,0 | 0,0 | 0,0 | 0,0 | 0,0 | 0,0 |
| n42 | FTS | 10 | | | ST2 | 0 | 0 | 0 | 0 | 0 | 0 | 0 | 0 | 0 | 0 | 0 |
| n44 | FTS | 10 | | | ST2 | 0 | 0 | 0 | 0 | 0 | 0 | 0 | 0 | 0 | 0 | 24.6 |
| n52 | EES | 10 | 0 | 0 | ST1,ST2,ISOL | 0,0,0 | 0,0,0 | 0,0,0 | 0,0,0 | 0,0,0 | 0,0,0 | 0,0,0 | 0,0,0 | 0,0,0 | 37.9,30,14.2 | 0,0,0 |
| n53 | FTS | 15 | | | ST1,ST2 | 0,0 | 99.9,99.8 | 0,0 | 0,0 | 0,0 | 0,0 | 0,0 | 0,0 | 0,0 | 0,0 | 0,0 |
| n65 | FTS | 10 | | | ST2 | 0 | 0 | 0 | 0 | 0 | 0 | 0 | 0 | 0 | 0 | 0 |
| n65 | FTS | 15 | | | ST1,ST2 | 0,0 | 100,99.9 | 0,0 | 0,0 | 0,0 | 0,0 | 0,0 | 0,0 | 0,9 | 0,0 | 0,0 |
| n66 | FTS | 10 | | | ST1 | 0 | 0 | 99.9 | 0 | 0 | 0 | 0 | 0 | 0 | 0 | 0 |
| n74 | EES | 5 | 0 | 0 | ST1,ST2,ISOL | 0,0,0 | 0,0,0 | 0,0,0 | 0,0,0 | 0,0,0 | 0,0,0 | 0,0,0 | 0,0,0 | 0,0,0 | 0,0,0 | 0,0,0 |

### Table S14: nOPV1, polymorphisms of interest in other areas of the genome

| | | | % Paralysis (mTgmNVT) | | | % SNP Frequency | | | | | | | |
|---|---|---|---|---|---|---|---|---|---|---|---|---|---|
| | | | | | | VP2 | VP3 | VP1 | | | | | 3D-pol |
| Participant ID | Sample Type | Day | 2 $log_{10}$ $CCID_{50}$ Dose | 3 $log_{10}$ $CCID_{50}$ Dose | Available Samples | A1515G, 167Q>R | C2007A, 59A>E | A2813C, 90I>L | A2815G, 90I>M | A2861G, 106T>A | A2861T, 106T>S | A3438G, 298D>G | A6166G |
| n05 | EES | 10 | 0 | 20 | ISOL | 0 | 9.6 | 0 | 0 | 0 | 0 | 0 | 0 |
| n06 | EES | 8 | 0 | 0 | ST1,ST2,ISOL | 0,0,0 | 0,0,0 | 0,0,0 | 0,0,0 | 0,0,0 | 0,0,0 | 0,0,0 | 0,0,0 |
| n06 | FTS | 10 | | | ST2 | 0 | 0 | 0 | 0 | 0 | 0 | 0 | 0 |
| n17 | EES | 10 | 0 | 0 | ST1,ST2,ISOL | 0,0,0 | 11.3,0,0 | 0,0,0 | 0,0,3 | 0,0,0 | 0,0,0 | 0,0,0 | 0,0,0 |
| n17 | FTS | 15 | | | ST1,ST2 | 0,0 | 15.6,6.5 | 0,0 | 99.8,96.2 | 0,0 | 0,0 | 0,0 | 0,0 |
| n20 | EES | 8 | 0 | 0 | ISOL | 0 | 6 | 0 | 10.1 | 0 | 0 | 0 | 0 |
| n20 | FTS | 10 | | | ST1,ST2 | 0,0 | 2.3,0 | 0,0 | 99.8,99.9 | 0,0 | 0,0 | 0,0 | 0,0 |
| n25 | EES | 8 | 0 | 10 | ST1,ISOL | 0,0 | 0,4.1 | 0,1.8 | 0,0 | 0,4.3 | 0,0 | 0,0 | 0,0 |
| n25 | FTS | 10 | | | ST1,ST2 | 0,0 | 0,0 | 0,16.7 | 0,0 | 0,32.7 | 0,0 | 0,0 | 0,0 |
| n28 | EES | 15 | 0 | 0 | ST1,ISOL | 0,0 | 0,0 | 0,0 | 99.7,96.8 | 0,0 | 0,0 | 0,0 | 0,0 |
| n34 | FTS | 10 | | | ST1 | 0 | 0 | 0 | 0 | 0 | 0 | 0 | 0 |
| n41 | EES | 8 | 0 | 0 | ST1,ST2,ISOL | 0,0,0 | 11.1,0,0 | 0,0,0 | 0,0,0 | 0,0,0 | 0,0,0 | 0,0,1.3 | 0,0,0 |
| n41 | FTS | 10 | | | ST1,ST2 | 0,0 | 0,0 | 0,0 | 0,0 | 0,0 | 0,0 | 34.4,0 | 0,0 |
| n42 | FTS | 10 | | | ST2 | 0 | 0 | 0 | 0 | 0 | 0 | 0 | 0 |
| n44 | FTS | 10 | | | ST2 | 29.3 | 0 | 0 | 0 | 0 | 0 | 0 | 0 |
| n52 | EES | 10 | 0 | 0 | ST1,ST2,ISOL | 0,0,0 | 0,9.9,0 | 0,0,0 | 0,0,0 | 0,0,0 | 0,0,0 | 0,0,0 | 0,0,0 |
| n53 | FTS | 15 | | | ST1,ST2 | 0,0 | 0,0 | 0,0 | 0,0 | 0,0 | 0,0 | 0,0 | 0,0 |
| n65 | FTS | 10 | | | ST2 | 0 | 0 | 0 | 0 | 0 | 99.9 | 0 | 0 |
| n65 | FTS | 15 | | | ST1,ST2 | 0,0 | 0,0 | 0,0 | 0,0 | 0,0 | 99.9,99.9 | 0,0 | 0,0 |
| n66 | FTS | 10 | | | ST1 | 0 | 0 | 0 | 0 | 0 | 0 | 0 | 0 |
| n74 | EES | 5 | 0 | 0 | ST1,ST2,ISOL | 0,0,0 | 0,0,0 | 0,0,0 | 0,0,0 | 0,0,0 | 0,0,0 | 0,0,0 | 0,28.7,0 |

### Table S15: nOPV1, other polymorphisms associated with amino acid changes at consensus or fixed levels

| | | | % Paralysis (mTgmNVT) | | | % SNP Frequency | | | | |
|---|---|---|---|---|---|---|---|---|---|---|
| | | | | | | VP3 | VP1 | | | 2C |
| Participant ID | Sample Type | Day | 2 $log_{10}$ $CCID_{50}$ Dose | 3 $log_{10}$ $CCID_{50}$ Dose | Available Samples | T2087C, 86S>P | A2985G, 147N>S | A3110G, 189T>A | G3131A, 196V>I | G5082A, 298R>K |
| n05 | EES | 10 | 0 | 20 | ISOL | 0 | 0 | 0 | 0 | 0 |
| n06 | EES | 8 | 0 | 0 | ST1,ST2,ISOL | 96.7,0,0 | 0,0,0 | 0,0,0 | 0,0,0 | 0,0,0 |
| n06 | FTS | 10 | | | ST2 | 0 | 0 | 0 | 0 | 0 |
| n17 | EES | 10 | 0 | 0 | ST1,ST2,ISOL | 0,0,0 | 0,0,2.5 | 0,0,0 | 0,0,0 | 0,0,0 |
| n17 | FTS | 15 | | | ST1,ST2 | 0,0 | 99.9,93 | 0,0 | 0,0 | 0,0 |
| n20 | EES | 8 | 0 | 0 | ISOL | 0 | 0 | 0 | 0 | 0 |
| n20 | FTS | 10 | | | ST1,ST2 | 0,0 | 0,0 | 0,0 | 0,0 | 0,0 |
| n25 | EES | 8 | 0 | 10 | ST1,ISOL | 0,0 | 0,0 | 0,0 | 0,0 | 0,0 |
| n25 | FTS | 10 | | | ST1,ST2 | 0,0 | 0,0 | 0,0 | 0,0 | 0,0 |
| n28 | EES | 15 | 0 | 0 | ST1,ISOL | 0,0 | 0,0 | 0,0 | 0,0 | 0,0 |
| n34 | FTS | 10 | | | ST1 | 0 | 0 | 0 | 0 | 99.9 |
| n41 | EES | 8 | 0 | 0 | ST1,ST2,ISOL | 0,0,0 | 0,0,0 | 0,0,0 | 0,0,0 | 0,0,0 |
| n41 | FTS | 10 | | | ST1,ST2 | 0,0 | 0,0 | 0,0 | 0,0 | 0,0 |
| n42 | FTS | 10 | | | ST2 | 0 | 0 | 0 | 0 | 0 |
| n44 | FTS | 10 | | | ST2 | 0 | 0 | 0 | 0 | 0 |
| n52 | EES | 10 | 0 | 0 | ST1,ST2,ISOL | 0,0,0 | 0,0,0 | 0,0,0 | 0,0,0 | 0,0,0 |
| n53 | FTS | 15 | | | ST1,ST2 | 0,0 | 0,0 | 99.9,99.9 | 0,0 | 0,0 |
| n65 | FTS | 10 | | | ST2 | 0 | 0 | 0 | 0 | 0 |
| n65 | FTS | 15 | | | ST1,ST2 | 0,0 | 0,0 | 0,0 | 0,0 | 0,0 |
| n66 | FTS | 10 | | | ST1 | 0 | 0 | 0 | 99.8 | 0 |
| n74 | EES | 5 | 0 | 0 | ST1,ST2,ISOL | 0,0,0 | 0,0,0 | 0,0,0 | 0,0,0 | 0,0,0 |

### Table S16: mOPV3, polymorphisms in known attenuation sites

| | | | % Paralysis (mTgmNVT) | | | % SNP Frequency | | | | |
|---|---|---|---|---|---|---|---|---|---|---|
| | | | | | | Dom V | | VP3 | VP1 | |
| Participant ID | Sample Type | Day | 2 $log_{10}$ $CCID_{50}$ Dose | 3 $log_{10}$ $CCID_{50}$ Dose | Available Samples | T472C | G537A | T2034C, 91F>S | G2636A, 54A>T | C2637T, 54A>V |
| s01 | FTS | 10 | | | ST1 | 99.7 | 0 | 0 | 0 | 0 |
| s02 | FTS | 10 | | | ST1,ST2 | 0,0 | 99.4,99.5 | 0,0 | 0,0 | 0,0 |
| s03 | EES | 8 | 20 | 100 | ST1,ST2,ISOL | 2,3.7,4 | 97.5,95.3,95.4 | 0,0,0 | 0,0,0 | 0,0,0 |
| s03 | FTS | 10 | | | ST1,ST2 | 0,0 | 99.8,99.3 | 0,0 | 0,0 | 0,0 |
| s04 | FTS | 8 | | | ST1,ST2 | 0,0 | 93,89.2 | 0,0 | 0,0 | 20.7,7.4 |
| s04 | FTS | 10 | | | ST1,ST2 | 0,0 | 97.9,99.6 | 0,6.2 | 0,0 | 10.8,7.5 |
| s04 | EES | 15 | 0 | 90 | ST2,ISOL | 0,1.4 | 99.7,98.2 | 0,0 | 0,0 | 0,0 |
| s07 | EES | 10 | 30 | 100 | ST1,ST2,ISOL | 0,99.7,82.2 | 0,0,0 | 0,0,0 | 0,0,0 | 0,0,0 |
| s08 | FTS | 8 | | | ST1,ST2 | 35.5,29.2 | 64,69.4 | 0,0 | 0,0 | 0,0 |
| s08 | FTS | 10 | | | ST1,ST2 | 62,47.4 | 37.1,51.7 | 0,0 | 0,0 | 0,0 |
| s08 | EES | 22 | 38 | 100 | ST1,ST2,ISOL | 0,0,0 | 99.5,99.5,99.7 | 0,0,0 | 99.5,99.6,77.6 | 0,0,0 |
| s17 | FTS | 8 | | | ST1,ST2 | 99.7,76.9 | 0,0 | 0,0 | 0,0 | 0,0 |
| s17 | EES | 10 | 10 | 100 | ST1,ST2,ISOL | 68.8,56.4,78.3 | 0,43.2,9.5 | 0,0,0 | 0,0,0 | 0,0,0 |
| s18 | EES | 8 | 10 | 100 | ST1,ST2,ISOL | 0,0,1.2 | 99.5,99.8,98.3 | 0,0,0 | 0,0,0 | 0,0,0 |
| s18 | FTS | 10 | | | ST1,ST2 | 0,0 | 99.5,99.5 | 0,0 | 0,0 | 0,0 |
| s20 | FTS | 8 | | | ST1,ST2 | 0,0 | 99.5,99.7 | 0,0 | 0,0 | 0,0 |
| s20 | EES | 10 | 30 | 100 | ST1,ST2,ISOL | 0,0,0 | 99.8,99.5,99.6 | 0,0,0 | 0,0,0 | 0,9.9,0 |
| s24 | FTS | 8 | | | ST1,ST2 | 6,5.3 | 84.8,60.5 | 10.7,15.8 | 0,0 | 0,0 |
| s24 | FTS | 10 | | | ST1,ST2 | 22.6,0 | 68.2,99.8 | 14.2,44.5 | 0,0 | 0,0 |
| s24 | EES | 22 | 33 | 100 | ST1,ST2,ISOL | 0,0,0 | 99.7,99.6,99.7 | 99.8,99.8,99.8 | 0,0,0 | 0,0,0 |
| s25 | FTS | 8 | | | ST1,ST2 | 0,0 | 94.8,99.5 | 0,0 | 0,0 | 0,0 |
| s25 | FTS | 10 | | | ST2 | 0 | 99.6 | 0 | 0 | 0 |
| s39 | EES | 8 | 30 | 100 | ST1,ST2,ISOL | 35.5,0,21 | 63.3,99.4,77.6 | 0,0,0 | 0,0,0 | 0,0,0 |
| s39 | FTS | 10 | | | ST2 | 58.6 | 40.3 | 0 | 0 | 0 |
| s40 | EES | 8 | 22 | 100 | ST1,ST2,ISOL | 97.2,91.9,92.4 | 2.6,7.7,6.9 | 0,3.1,0 | 0,0,0 | 1.4,10.1,0 |
| s40 | FTS | 10 | | | ST1,ST2 | 88.2,88.9 | 11.3,10.5 | 0,0 | 0,0 | 5.1,7.3 |

| Participant ID | Sample Type | Day | % Paralysis (mTgmNVT) | | Available Samples | % SNP Frequency | | | | |
|---|---|---|---|---|---|---|---|---|---|---|
| | | | | | | Dom V | | VP3 | VP1 | |
| | | | 2 $log_{10}$ $CCID_{50}$ Dose | 3 $log_{10}$ $CCID_{50}$ Dose | | T472C | G537A | T2034C, 91F>S | G2636A, 54A>T | C2637T, 54A>V |
| s41 | EES | 8 | 40 | 100 | ST1,ST2,ISOL | 0,0,9.1 | 99.5,77.5,86.7 | 0,0,0 | 11.9,0,0 | 0,0,0 |
| s41 | FTS | 10 | | | ST1,ST2 | 8,11.3 | 87.5,84.2 | 0,0 | 3.3,2 | 0,0 |

### Table S17: mOPV3, other polymorphisms in P1-P2 that are associated with amino acid changes at consensus or fixed levels

| | | | % Paralysis (mTgmNVT) | | | % SNP Frequency | | | | | | | | | |
|---|---|---|---|---|---|---|---|---|---|---|---|---|---|---|---|
| | | | | | | VP4 | VP2 | | VP3 | VP1 | 2A | | | | 2B |
| Participant ID | Sample Type | Day | 2 $log_{10}$ $CCID_{50}$ Dose | 3 $log_{10}$ $CCID_{50}$ Dose | Available Samples | G755A, 5V>I | G1496A, 183G>R | A1524T, 192Y>F | G1991A, 77D>N | C2967T, 164T>I | T3501C, 42V>A | A3636G, 87D>G | T3638C, 88Y>H | G3803C, 143E>Q | T3892A, 23D>E |
| s01 | FTS | 10 | | | ST1 | 0 | 0 | 0 | 0 | 0 | 0 | 0 | 0 | 0 | 0 |
| s02 | FTS | 10 | | | ST1,ST2 | 0,0 | 0,0 | 0,0 | 0,0 | 0,0 | 99.6,53.2 | 0,0 | 0,0 | 0,0 | 0,0 |
| s03 | EES | 8 | 20 | 100 | ST1,ST2,ISOL | 0,0,0 | 0,0,0 | 0,0,0 | 0,0,0 | 0,1.2,0 | 11.3,13.9,11.8 | 0,0,0 | 3.7,2.5,1.3 | 0,0,0 | 0,0,0 |
| s03 | FTS | 10 | | | ST1,ST2 | 0,0 | 0,0 | 0,0 | 0,0 | 0,0 | 86.4,67.1 | 0,0 | 0,0 | 0,0 | 0,0 |
| s04 | FTS | 8 | | | ST1,ST2 | 0,0 | 0,0 | 0,0 | 0,0 | 0,0 | 6.4,0 | 0,0 | 0,7.8 | 0,0 | 0,0 |
| s04 | FTS | 10 | | | ST1,ST2 | 0,0 | 0,0 | 0,0 | 0,0 | 0,0 | 17.1,12.7 | 0,0 | 3.4,0 | 0,0 | 0,0 |
| s04 | EES | 15 | 0 | 90 | ST2,ISOL | 0,0 | 0,0 | 0,0 | 0,0 | 0,0 | 42.5,64.6 | 0,0 | 0,0 | 0,0 | 0,0 |
| s07 | EES | 10 | 30 | 100 | ST1,ST2,ISOL | 0,0,0 | 0,0,0 | 0,0,0 | 0,0,0 | 0,0,0 | 0,0,0 | 0,0,0 | 0,0,1.3 | 0,0,0 | 0,0,0 |
| s08 | FTS | 8 | | | ST1,ST2 | 0,0 | 0,0 | 0,0 | 0,0 | 0,0 | 0,0 | 0,0 | 0,0 | 0,0 | 0,0 |
| s08 | FTS | 10 | | | ST1,ST2 | 0,0 | 0,0 | 0,0 | 0,0 | 0,0 | 0,0 | 0,0 | 0,0 | 0,0 | 0,0 |
| s08 | EES | 22 | 38 | 100 | ST1,ST2,ISOL | 0,0,0 | 0,0,0 | 0,0,0 | 99.7,64.2,92.2 | 0,0,0 | 0,0,0 | 0,0,0 | 0,0,0 | 0,0,0 | 0,0,0 |
| s17 | FTS | 8 | | | ST1,ST2 | 0,0 | 0,0 | 0,0 | 0,0 | 0,0 | 0,0 | 0,0 | 0,0 | 0,0 | 0,0 |
| s17 | EES | 10 | 10 | 100 | ST1,ST2,ISOL | 0,0,0 | 0,0,0 | 0,0,0 | 0,0,0 | 0,0,0 | 0,0,0 | 0,0,0 | 0,0,0 | 0,0,0 | 0,0,0 |
| s18 | EES | 8 | 10 | 100 | ST1,ST2,ISOL | 0,0,0 | 99.7,0,0 | 0,0,0 | 0,0,0 | 0,0,0 | 0,0,0 | 0,0,0 | 99.6,59.5,7.3 | 0,0,0 | 0,0,0 |
| s18 | FTS | 10 | | | ST1,ST2 | 0,0 | 0,0 | 99.7,99.6 | 0,0 | 0,0 | 0,0 | 0,0 | 99.6,99.5 | 0,0 | 0,0 |
| s20 | FTS | 8 | | | ST1,ST2 | 0,0 | 0,0 | 0,0 | 0,0 | 0,0 | 0,13.5 | 0,0 | 0,0 | 0,0 | 0,0 |
| s20 | EES | 10 | 30 | 100 | ST1,ST2,ISOL | 0,0,0 | 0,0,0 | 0,0,0 | 0,0,0 | 56.5,70,27.6 | 0,0,0 | 68.2,68.3,29.6 | 0,0,0 | 0,0,0 | 0,0,0 |
| s24 | FTS | 8 | | | ST1,ST2 | 0,0 | 0,0 | 0,0 | 0,0 | 0,0 | 0,0 | 0,0 | 8.7,8.9 | 0,0 | 0,0 |
| s24 | FTS | 10 | | | ST1,ST2 | 0,0 | 0,0 | 0,0 | 0,0 | 0,0 | 0,0 | 0,0 | 6.2,0 | 0,0 | 0,0 |
| s24 | EES | 22 | 33 | 100 | ST1,ST2,ISOL | 0,0,0 | 0,0,0 | 0,0,0 | 0,0,0 | 0,0,0 | 0,0,0 | 0,0,0 | 0,0,0 | 0,0,0 | 99.8,99.8,99.6 |
| s25 | FTS | 8 | | | ST1,ST2 | 0,0 | 0,0 | 0,0 | 0,0 | 0,0 | 0,0 | 0,0 | 0,0 | 0,0 | 0,0 |
| s25 | FTS | 10 | | | ST2 | 0 | 0 | 0 | 0 | 0 | 0 | 0 | 0 | 0 | 0 |
| s39 | EES | 8 | 30 | 100 | ST1,ST2,ISOL | 35.7,0,20.9 | 0,0,0 | 0,0,0 | 0,0,0 | 0,0,0 | 0,0,0 | 0,0,0 | 0,0,0 | 0,0,0 | 0,0,0 |
| s39 | FTS | 10 | | | ST2 | 59.4 | 0 | 0 | 0 | 0 | 0 | 0 | 0 | 0 | 0 |
| s40 | EES | 8 | 22 | 100 | ST1,ST2,ISOL | 0,0,0 | 0,0,0 | 0,0,0 | 0,0,0 | 1.1,3.6,0 | 0,1.9,0 | 0,0,0 | 0,0,0 | 97,91,93.8 | 0,0,0 |
| s40 | FTS | 10 | | | ST1,ST2 | 0,0 | 0,0 | 0,0 | 0,0 | 2.3,2.4 | 0,0 | 0,0 | 0,0 | 93.2,93.7 | 0,0 |

| | | | % Paralysis (mTgmNVT) | | | % SNP Frequency | | | | | | | | | |
|---|---|---|---|---|---|---|---|---|---|---|---|---|---|---|---|
| | | | | | | VP4 | VP2 | | VP3 | VP1 | 2A | | | | 2B |
| **Participant ID** | **Sample Type** | **Day** | **2 $log_{10}$ $CCID_{50}$ Dose** | **3 $log_{10}$ $CCID_{50}$ Dose** | **Available Samples** | **G755A, 5V>I** | **G1496A, 183G>R** | **A1524T, 192Y>F** | **G1991A, 77D>N** | **C2967T, 164T>I** | **T3501C, 42V>A** | **A3636G, 87D>G** | **T3638C, 88Y>H** | **G3803C, 143E>Q** | **T3892A, 23D>E** |
| s41 | EES | 8 | 40 | 100 | ST1,ST2,ISOL | 0,0,0 | 0,0,0 | 0,0,0 | 0,0,0 | 0,0,0 | 9.7,0,8.1 | 10,0,8.1 | 0,0,0 | 0,0,0 | 0,0,0 |
| s41 | FTS | 10 | | | ST1,ST2 | 0,0 | 0,0 | 0,0 | 0,0 | 0,0 | 28.5,24.7 | 0,0 | 0,0 | 0,0 | 0,0 |

### Table S18: mOPV3, other polymorphisms in P3 that are associated with amino acid changes at consensus or fixed levels

| | | | % Paralysis (mTgmNVT) | | | % SNP Frequency | | | | |
| --- | --- | --- | --- | --- | --- | --- | --- | --- | --- | --- |
| | | | | | | **3A** | **3C-pro** | **3D-pol** | | |
| **Participant ID** | **Sample Type** | **Day** | **2 $log_{10}$ $CCID_{50}$ Dose** | **3 $log_{10}$ $CCID_{50}$ Dose** | **Available Samples** | **C5357T, 86H>Y** | **T5832C, 135I>T** | **A6072G, 32Y>C** | **A6758C, 261S>R** | **T6760A, 261S>R** |
| s01 | FTS | 10 | | | ST1 | 0 | 0 | 56.2 | 0 | 0 |
| s02 | FTS | 10 | | | ST1,ST2 | 0,0 | 0,0 | 0,0 | 0,0 | 0,0 |
| s03 | EES | 8 | 20 | 100 | ST1,ST2,ISOL | 2.3,4.1,0 | 7.7,8.4,37.5 | 0,0,0 | 0,0,0 | 0,0,0 |
| s03 | FTS | 10 | | | ST1,ST2 | 8,0 | 41.4,17.5 | 0,0 | 0,0 | 10.3,0 |
| s04 | FTS | 8 | | | ST1,ST2 | 0,0 | 22.9,23.5 | 0,0 | 0,0 | 0,0 |
| s04 | FTS | 10 | | | ST1,ST2 | 0,0 | 36,37.4 | 0,0 | 0,0 | 2.5,7.8 |
| s04 | EES | 15 | 0 | 90 | ST2,ISOL | 0,0 | 99.7,74.5 | 0,0 | 0,0 | 0,2.1 |
| s07 | EES | 10 | 30 | 100 | ST1,ST2,ISOL | 0,0,0 | 29.4,99.6,68.4 | 0,0,0 | 0,0,0 | 0,0,5.4 |
| s08 | FTS | 8 | | | ST1,ST2 | 0,0 | 58.6,66.6 | 0,0 | 0,0 | 0,0 |
| s08 | FTS | 10 | | | ST1,ST2 | 0,0 | 82.1,87.3 | 0,0 | 0,0 | 0,0 |
| s08 | EES | 22 | 38 | 100 | ST1,ST2,ISOL | 0,0,0 | 99.6,99.6,99.8 | 0,0,0 | 0,0,0 | 0,0,0 |
| s17 | FTS | 8 | | | ST1,ST2 | 0,0 | 0,0 | 0,0 | 0,0 | 0,0 |
| s17 | EES | 10 | 10 | 100 | ST1,ST2,ISOL | 0,0,0 | 0,0,3.3 | 0,0,0 | 0,0,0 | 0,0,0 |
| s18 | EES | 8 | 10 | 100 | ST1,ST2,ISOL | 0,0,0 | 0,0,0 | 0,0,0 | 0,0,0 | 0,0,1.1 |
| s18 | FTS | 10 | | | ST1,ST2 | 0,0 | 0,0 | 0,0 | 0,0 | 0,0 |
| s20 | FTS | 8 | | | ST1,ST2 | 99.7,29.6 | 0,0 | 0,0 | 0,0 | 0,15 |
| s20 | EES | 10 | 30 | 100 | ST1,ST2,ISOL | 10.8,9.7,7.8 | 0,19,38.2 | 0,0,0 | 0,0,0 | 70.6,79.9,74.7 |
| s24 | FTS | 8 | | | ST1,ST2 | 0,0 | 47.9,35.9 | 0,0 | 0,0 | 0,0 |
| s24 | FTS | 10 | | | ST1,ST2 | 0,23.9 | 55.1,76.5 | 0,0 | 0,0 | 0,0 |
| s24 | EES | 22 | 33 | 100 | ST1,ST2,ISOL | 0,0,0 | 99.7,97,99.8 | 0,0,0 | 0,0,0 | 99.7,99.7,99.4 |
| s25 | FTS | 8 | | | ST1,ST2 | 0,0 | 0,0 | 0,0 | 0,0 | 0,0 |
| s25 | FTS | 10 | | | ST2 | 0 | 0 | 0 | 0 | 0 |
| s39 | EES | 8 | 30 | 100 | ST1,ST2,ISOL | 21.6,24,15.9 | 26,0,29.7 | 0,0,0 | 25.6,0,12 | 4.6,17.1,8.7 |
| s39 | FTS | 10 | | | ST2 | 10.6 | 0 | 0 | 60.7 | 0 |
| s40 | EES | 8 | 22 | 100 | ST1,ST2,ISOL | 2.2,0,0 | 43.1,24.9,54.1 | 0,0,0 | 0,0,0 | 0,0,0 |
| s40 | FTS | 10 | | | ST1,ST2 | 3,0 | 39.1,41.4 | 0,0 | 0,0 | 0,0 |

| | | | | | | % SNP Frequency | | | | |
|---|---|---|---|---|---|---|---|---|---|---|
| | | | % Paralysis (mTgmNVT) | | | 3A | 3C-pro | 3D-pol | | |
| Participant ID | Sample Type | Day | 2 $\log_{10}$ $CCID_{50}$ Dose | 3 $\log_{10}$ $CCID_{50}$ Dose | Available Samples | C5357T, 86H>Y | T5832C, 135I>T | A6072G, 32Y>C | A6758C, 261S>R | T6760A, 261S>R |
| s41 | EES | 8 | 40 | 100 | ST1,ST2,ISOL | 0,0,0 | 0,0,6.1 | 0,0,0 | 0,0,0 | 9.9,0,16.2 |
| s41 | FTS | 10 | | | ST1,ST2 | 0,2.9 | 0,3.5 | 0,0 | 0,0 | 26.4,31.3 |

### Table S19: nOPV3, polymorphisms of interest in the 5’ UTR

| | | | % Paralysis (mTgmNVT) | | | % SNP Frequency | | | | | | | | | | | |
|---|---|---|---|---|---|---|---|---|---|---|---|---|---|---|---|---|---|
| | | | | | | cre5 | | | | | | Dom II | | Dom IV | | | Dom V |
| Participant ID | Sample Type | Day | 2 $\log_{10}$ $CCID_{50}$ Dose | 3 $\log_{10}$ $CCID_{50}$ Dose | Available Samples | T123C | T124C | A138C | A178G | G179A | A181G | G196del | G196A | G322A | T459C | T498C | A566G |
| n01 | EES | 5 | 0 | 0 | ST1,ST2,ISOL | 0,0,0 | 0,0,0 | 0,0,0 | 0,0,0 | 0,0,0 | 0,0,0 | 0,0,0 | 0,0,0 | 0,0,0 | 0,0,0 | 0,0,0 | 0,0,0 |
| n03 | EES | 10 | 0 | 0 | ISOL | 1.6 | 0 | 0 | 0 | 0 | 0 | 0 | 0 | 0 | 0 | 0 | 0 |
| n04 | FTS | 10 | | | ST1,ST2 | 0,0 | 0,0 | 0,69.5 | 0,0 | 0,0 | 0,0 | 0,0 | 0,0 | 0,0 | 0,0 | 0,0 | 0,0 |
| n05 | FTS | 8 | | | ST2 | 0 | 0 | 0 | 0 | 0 | 0 | 0 | 0 | 0 | 0 | 0 | 0 |
| n05 | EES | 10 | 0 | 0 | ISOL | 70.8 | 0 | 0 | 0 | 0 | 0 | 0 | 0 | 0 | 1.6 | 0 | 0 |
| n06 | EES | 8 | 0 | 0 | ST1,ST2,ISOL | 0,48.9,2.5 | 0,0,0 | 0,0,0 | 0,0,0 | 0,0,0 | 0,0,0 | 0,0,9.2 | 0,0,0 | 0,0,0 | 0,0,0 | 0,0,0 | 0,0,0 |
| n09 | FTS | 8 | | | ST2 | 0 | 0 | 0 | 0 | 0 | 0 | 0 | 0 | 0 | 0 | 0 | 0 |
| n09 | EES | 10 | 0 | 0 | ST1,ST2,ISOL | 99.8,0,64.5 | 0,0,0 | 0,0,0 | 0,0,0 | 0,0,2.3 | 0,0,0 | 0,0,0 | 0,0,0 | 0,0,0 | 0,0,7.5 | 0,0,6.3 | 0,0,0 |
| n15 | EES | 10 | 0 | 0 | ISOL | 2 | 0 | 0 | 0 | 0 | 0 | 0 | 0 | 0 | 0 | 0 | 0 |
| n27 | FTS | 8 | | | ST1,ST2 | 0,0 | 0,0 | 0,0 | 0,0 | 98.1,99.1 | 0,0 | 0,0 | 0,0 | 0,0 | 0,0 | 0,0 | 0,0 |
| n27 | FTS | 10 | | | ST1,ST2 | 56.4,23.3 | 16.8,0 | 0,0 | 16.1,0 | 15.9,77 | 0,0 | 0,0 | 0,0 | 0,0 | 0,23 | 0,0 | 0,0 |
| n27 | EES | 29 | 0 | 0 | ST1,ST2,ISOL | 32,13,27 | 0,0,0 | 0,0,0 | 0,0,0 | 0,0,0 | 0,0,0 | 0,0,0 | 0,0,0 | 0,0,8.2 | 0,0,0 | 0,0,0 | 0,0,0 |
| n28 | FTS | 10 | | | ST1,ST2 | 0,0 | 0,0 | 0,0 | 0,0 | 0,0 | 0,0 | 0,0 | 0,0 | 0,0 | 0,0 | 0,0 | 0,0 |
| n28 | EES | 15 | 0 | 0 | ST1,ISOL | 99.8,94.5 | 0,0 | 0,0 | 0,0 | 0,0 | 0,0 | 0,0 | 37.7,0 | 0,0 | 0,6.6 | 0,0 | 0,0 |
| n31 | FTS | 8 | | | ST1,ST2 | 29.8,57 | 0,0 | 0,0 | 0,0 | 0,0 | 0,0 | 0,0 | 0,0 | 0,0 | 0,0 | 0,0 | 0,0 |
| n31 | EES | 10 | 0 | 0 | ST1,ISOL | 99.8,72.2 | 0,0 | 0,0 | 0,0 | 0,0 | 0,0 | 0,0 | 0,0 | 0,0 | 0,0 | 0,0 | 0,0 |
| n32 | FTS | 8 | | | ST1,ST2 | 15.7,78.6 | 0,0 | 0,0 | 0,0 | 0,0 | 0,0 | 0,0 | 0,0 | 0,0 | 0,0 | 0,0 | 0,0 |
| n32 | EES | 10 | 0 | 10 | ST1,ST2,ISOL | 99.8,56.1,93 | 0,0,0 | 0,0,0 | 0,0,0 | 0,44,4.8 | 0,0,0 | 0,0,0 | 0,0,0 | 0,0,0 | 43.1,56.6,30 | 0,0,0 | 0,15.2,3.3 |
| n52 | EES | 3 | 0 | 0 | ST1,ISOL | 0,0 | 0,0 | 0,0 | 0,0 | 0,0 | 0,0 | 0,0 | 0,0 | 0,0 | 0,0 | 0,0 | 0,0 |
| n54 | EES | 8 | 0 | 0 | ST2,ISOL | 0,0 | 0,0 | 0,0 | 0,0 | 0,0 | 0,0 | 0,0 | 0,0 | 0,0 | 0,0 | 0,0 | 0,0 |
| n55 | FTS | 8 | | | ST1,ST2 | 99.3,99.8 | 0,0 | 0,0 | 0,0 | 0,0 | 36.3,0 | 0,0 | 0,0 | 0,0 | 0,32.9 | 0,0 | 0,0 |
| n55 | EES | 10 | 0 | 0 | ST1,ISOL | 99.8,99.9 | 0,0 | 0,0 | 0,0 | 0,0 | 0,2.4 | 0,0 | 0,0 | 0,0 | 99.6,29.3 | 0,0 | 0,1.3 |
| n56 | FTS | 8 | | | ST2 | 0 | 0 | 0 | 0 | 0 | 0 | 0 | 0 | 0 | 0 | 0 | 0 |
| n56 | EES | 10 | 0 | 0 | ST2,ISOL | 0,25 | 0,0 | 0,0 | 0,0 | 0,0 | 0,0 | 0,0 | 0,0 | 0,0 | 0,0 | 0,0 | 0,0 |
| n57 | EES | 3 | 0 | 0 | ST1,ST2,ISOL | 0,0,0 | 0,0,0 | 0,0,0 | 0,0,0 | 0,0,0 | 0,0,0 | 0,0,0 | 0,0,0 | 0,0,0 | 0,0,0 | 0,0,0 | 0,0,0 |

### Table S20: nOPV3, polymorphisms of interest in other areas of the genome

| | | | % Paralysis (mTgmNVT) | | | % SNP Frequency | | | |
|---|---|---|---|---|---|---|---|---|---|
| | | | | | | VP3 | VP1 | creKO | |
| Participant ID | Sample Type | Day | 2 $log_{10}$ $CCID_{50}$ Dose | 3 $log_{10}$ $CCID_{50}$ Dose | Available Samples | T2100C, 91F>S | G2702A, 54A>T | T4537C | T4552C |
| n01 | EES | 5 | 0 | 0 | ST1,ST2,ISOL | 0,0,0 | 0,0,0 | 0,0,0 | 0,0,0 |
| n03 | EES | 10 | 0 | 0 | ISOL | 0 | 0 | 0 | 0 |
| n04 | FTS | 10 | | | ST1,ST2 | 0,0 | 0,0 | 0,0 | 0,0 |
| n05 | FTS | 8 | | | ST2 | 0 | 0 | 0 | 0 |
| n05 | EES | 10 | 0 | 0 | ISOL | 0 | 0 | 0 | 0 |
| n06 | EES | 8 | 0 | 0 | ST1,ST2,ISOL | 0,0,0 | 0,0,0 | 0,0,0 | 0,0,0 |
| n09 | FTS | 8 | | | ST2 | 0 | 0 | 0 | 0 |
| n09 | EES | 10 | 0 | 0 | ST1,ST2,ISOL | 0,0,0 | 0,0,0 | 0,0,0 | 0,0,0 |
| n15 | EES | 10 | 0 | 0 | ISOL | 0 | 0 | 0 | 0 |
| n27 | FTS | 8 | | | ST1,ST2 | 0,0 | 0,0 | 0,0 | 0,0 |
| n27 | FTS | 10 | | | ST1,ST2 | 0,0 | 32.9,0 | 0,0 | 0,0 |
| n27 | EES | 29 | 0 | 0 | ST1,ST2,ISOL | 0,0,0 | 0,0,0 | 0,2.4,1.8 | 34.6,0,3 |
| n28 | FTS | 10 | | | ST1,ST2 | 0,0 | 0,0 | 0,0 | 0,0 |
| n28 | EES | 15 | 0 | 0 | ST1,ISOL | 0,0 | 0,0 | 0,0 | 0,0 |
| n31 | FTS | 8 | | | ST1,ST2 | 0,0 | 0,0 | 0,0 | 0,0 |
| n31 | EES | 10 | 0 | 0 | ST1,ISOL | 0,9.5 | 0,0 | 0,0 | 0,0 |
| n32 | FTS | 8 | | | ST1,ST2 | 0,0 | 0,0 | 0,0 | 0,0 |
| n32 | EES | 10 | 0 | 10 | ST1,ST2,ISOL | 0,0,1.1 | 0,0,8.5 | 0,0,0 | 0,0,0 |
| n52 | EES | 3 | 0 | 0 | ST1,ISOL | 0,0 | 0,0 | 0,0 | 0,0 |
| n54 | EES | 8 | 0 | 0 | ST2,ISOL | 0,0 | 0,2.2 | 0,0 | 0,0 |
| n55 | FTS | 8 | | | ST1,ST2 | 0,0 | 0,0 | 0,0 | 0,0 |
| n55 | EES | 10 | 0 | 0 | ST1,ISOL | 0,0 | 0,0 | 0,0 | 0,0 |
| n56 | FTS | 8 | | | ST2 | 0 | 0 | 0 | 0 |
| n56 | EES | 10 | 0 | 0 | ST2,ISOL | 0,0 | 0,0 | 0,0 | 0,0 |
| n57 | EES | 3 | 0 | 0 | ST1,ST2,ISOL | 0,0,0 | 0,0,0 | 0,0,0 | 0,0,0 |

### Table S21: nOPV3, other polymorphisms associated with amino acid changes at consensus or fixed levels

| | | | % Paralysis (mTgmNVT) | | | % SNP Frequency | | | | | | | | | |
|---|---|---|---|---|---|---|---|---|---|---|---|---|---|---|---|
| | | | | | | VP2 | | VP1 | 2A | | 2B | | 3A | 3D-pol | |
| Participant ID | Sample Type | Day | 2 $log_{10}$ $CCID_{50}$ Dose | 3 $log_{10}$ $CCID_{50}$ Dose | Available Samples | A1479G, 155K>R | G1511A, 166V>I | C3042T, 167S>L | G3552A, 37R>K | G3609A, 56S>N | G4109A, 74D>N | A4180T, 97Q>H | G5168A, 1G>R | G6098A, 19A>T | G6656A, 205V>I |
| n01 | EES | 5 | 0 | 0 | ST1,ST2,ISOL | 0,0,0 | 0,0,0 | 0,0,0 | 0,0,0 | 0,0,0 | 0,0,0 | 0,0,0 | 0,0,0 | 0,0,0 | 0,0,0 |
| n03 | EES | 10 | 0 | 0 | ISOL | 0 | 0 | 0 | 0 | 0 | 0 | 0 | 0 | 0 | 0 |
| n04 | FTS | 10 | | | ST1,ST2 | 0,0 | 99.9,30.1 | 0,0 | 0,0 | 0,0 | 0,0 | 0,0 | 0,0 | 0,0 | 0,0 |
| n05 | FTS | 8 | | | ST2 | 0 | 0 | 0 | 0 | 0 | 0 | 0 | 0 | 0 | 0 |
| n05 | EES | 10 | 0 | 0 | ISOL | 0 | 0 | 0 | 0 | 0 | 0 | 0 | 0 | 0 | 0 |
| n06 | EES | 8 | 0 | 0 | ST1,ST2,ISOL | 0,0,0 | 0,0,0 | 0,0,0 | 0,0,0 | 0,0,0 | 0,0,0 | 0,0,0 | 0,0,0 | 0,0,0 | 0,0,0 |
| n09 | FTS | 8 | | | ST2 | 0 | 0 | 0 | 0 | 0 | 0 | 0 | 0 | 0 | 0 |
| n09 | EES | 10 | 0 | 0 | ST1,ST2,ISOL | 0,0,0 | 0,0,0 | 99.5,0,26.1 | 0,0,0 | 0,0,0 | 0,0,0 | 0,0,0 | 0,0,0 | 99.8,0,27.9 | 0,0,0 |
| n15 | EES | 10 | 0 | 0 | ISOL | 0 | 0 | 0 | 0 | 0 | 0 | 0 | 0 | 0 | 0 |
| n27 | FTS | 8 | | | ST1,ST2 | 0,0 | 0,0 | 0,0 | 99.9,0 | 0,0 | 0,0 | 0,0 | 0,0 | 0,0 | 0,0 |
| n27 | FTS | 10 | | | ST1,ST2 | 0,0 | 0,0 | 0,0 | 0,0 | 0,0 | 0,0 | 0,0 | 0,0 | 0,0 | 0,0 |
| n27 | EES | 29 | 0 | 0 | ST1,ST2,ISOL | 0,0,0 | 0,0,0 | 0,0,0 | 0,0,0 | 0,0,0 | 0,0,0 | 0,0,0 | 0,0,0 | 0,0,0 | 0,0,0 |
| n28 | FTS | 10 | | | ST1,ST2 | 99.7,0 | 0,0 | 0,0 | 0,0 | 0,0 | 99.7,0 | 0,98.6 | 0,0 | 0,0 | 99.8,0 |
| n28 | EES | 15 | 0 | 0 | ST1,ISOL | 0,0 | 0,0 | 0,0 | 0,0 | 0,0 | 0,0 | 0,0 | 0,0 | 0,0 | 0,0 |
| n31 | FTS | 8 | | | ST1,ST2 | 0,0 | 0,0 | 0,0 | 0,0 | 0,0 | 0,0 | 0,0 | 0,0 | 0,0 | 0,0 |
| n31 | EES | 10 | 0 | 0 | ST1,ISOL | 0,0 | 0,0 | 0,0 | 0,0 | 0,0 | 0,0 | 0,0 | 99.8,0 | 0,0 | 0,0 |
| n32 | FTS | 8 | | | ST1,ST2 | 0,0 | 0,0 | 0,0 | 0,0 | 0,0 | 0,0 | 0,0 | 0,0 | 0,0 | 0,0 |
| n32 | EES | 10 | 0 | 10 | ST1,ST2,ISOL | 0,0,0 | 0,0,0 | 0,0,0 | 0,0,0 | 0,0,0 | 0,0,0 | 0,0,0 | 0,0,0 | 0,0,0 | 0,0,1.4 |
| n52 | EES | 3 | 0 | 0 | ST1,ISOL | 0,0 | 0,0 | 0,0 | 0,0 | 0,0 | 0,0 | 0,0 | 0,0 | 0,0 | 0,0 |
| n54 | EES | 8 | 0 | 0 | ST2,ISOL | 0,0 | 0,0 | 0,0 | 0,0 | 0,0 | 0,0 | 0,0 | 0,0 | 0,0 | 0,0 |
| n55 | FTS | 8 | | | ST1,ST2 | 0,0 | 0,0 | 0,0 | 0,0 | 0,0 | 0,0 | 0,0 | 0,0 | 0,0 | 0,0 |
| n55 | EES | 10 | 0 | 0 | ST1,ISOL | 0,0 | 0,0 | 0,0 | 0,0 | 99.8,0 | 0,0 | 0,0 | 0,0 | 0,0 | 0,0 |
| n56 | FTS | 8 | | | ST2 | 0 | 0 | 0 | 0 | 0 | 0 | 0 | 0 | 0 | 0 |
| n56 | EES | 10 | 0 | 0 | ST2,ISOL | 0,0 | 0,0 | 0,0 | 0,0 | 0,0 | 0,0 | 0,0 | 0,0 | 0,0 | 0,0 |
| n57 | EES | 3 | 0 | 0 | ST1,ST2,ISOL | 0,0,0 | 0,0,0 | 0,0,0 | 0,0,0 | 0,0,0 | 0,0,0 | 0,0,0 | 0,0,0 | 0,0,0 | 0,0,0 |
